# A Comprehensive Evaluation of Ambient AI for Clinical Documentation in Adult Rehabilitation

**DOI:** 10.64898/2026.12.11.26370272

**Authors:** Yi-Fei Zhao, Hongjian Wang, Minmei Shih, Katie Mullen, Ahmad P. Tafti, Leming Zhou, Manoj Purohit, William Hogan, Jay Zeng, Jakir Hossain, Shyam Visweswaran, Elizabeth R. Skidmore, Yanshan Wang

## Abstract

Ambient artificial intelligence (AI) systems are increasingly used to generate clinical documentation, yet existing evaluation approaches often rely on a narrow set of metrics that fail to comprehensively assess clinical accuracy, factual completeness, and source grounding. In this study, we propose a comprehensive, multidimensional evaluation framework for ambient AI that assesses generation reliability, lexical and semantic similarity, clinical concept coverage, atomic-claim factuality, source grounding, and qualitative note quality. We applied this framework to seven ambient AI systems using 153 full-length, recorded adult rehabilitation sessions and corresponding therapist-authored clinical notes. Conventional text similarity metrics were poorly aligned with factual performance: the system achieving the highest text similarity recovered only 13.8% of therapist-documented claims, compared with 56.7% for the best-performing system in factual recovery. By triangulating atomic claims across encounter transcripts, therapist-authored notes, and AI-generated notes, we further found that 78.8% of AI-generated claims that would conventionally be classified as hallucinations were supported by encounter evidence. Conversely, 31.7% of therapist-documented claims missed by ambient AI systems were not observable in the recorded encounters, revealing an inherent limitation of audio-based documentation. These findings highlight substantial variability in factual performance across ambient AI systems and demonstrate how conventional reference-based evaluations can mischaracterize system performance by conflating genuine hallucinations, factual omissions, and information unavailable from the recorded encounter. Our framework provides a clinically grounded, evidence-based approach to evaluating ambient AI systems by distinguishing factual recovery, encounter-supported information, true fabrication, and source observability limitations.

## INTRODUCTION

Clinical documentation is one of the largest non-clinical time burdens in medicine and a consistent contributor to clinician burnout.^1^ Generative AI (genAI), particularly large language models (LLMs), has been widely used in ambient AI systems^2,3^ that generate structured notes directly from clinician-patient conversation. ^4,5,6^ These systems typically capture audio recordings of clinical encounters, convert speech into text using automatic speech recognition (ASR), and process the resulting transcripts to extract clinically relevant information and generate structured clinical notes. Depending on their architecture, ambient AI systems may rely entirely on LLMs or incorporate rule-based methods and hybrid pipelines for information extraction, clinical content organization, and note generation. The generated notes are subsequently presented to clinicians for review, editing, and approval before being incorporated into the electronic health record (EHR). By automating much of the documentation process without substantially altering clinical workflows, ambient AI systems promise to reduce administrative burden and allow clinicians to focus more on patient care. A growing number of commercial and publicly available ambient AI platforms have been developed and deployed across healthcare settings. ^4,5, 6^ Early studies have shown reported reduced documentation time by 20-28% per visit^7^ and, in a quality improvement study of 57 clinicians, reduced documentation time per appointment,^8^ with accompanying improvements in burnout scores in some cohorts.^9^

Efficacy evidence, however, is neither consistent nor as robust as early reports suggested, and several substantive concerns have emerged. The most rigorous randomized evidence on deployed ambient systems to date reports reductions in time spent per note measured in tens of seconds rather than the larger gains described in observational work.^9^ Evidence on documentation quality is more encouraging. At the model level rather than the system level, in Nayak et al., ^10^ a blinded review by physicians, ChatGPT-generated histories of present illness scored within one point of those written by senior internal medicine residents on a 15-point composite scale, and domain adapted LLMs have since been shown to outperform physicians on clinical summarization tasks.^11^ Conversely, Preiksaitis et al.^12^ raised substantive concerns about factual accuracy and the potential for generated documentation to perpetuate clinical bias. Chief among these is the risk of hallucination, in which models generate plausible but factually incorrect clinical content. Reported model-level hallucination rates reach 50-82% once a single erroneous detail is present in the input.^13^ The risk is compounded by automation bias, the tendency for clinicians to accept AI-generated output without adequate scrutiny.^14^ Both risks are difficult to quantify because AI-generated notes are typically evaluated against a clinician-authored note treated as ground truth, with no independent record of what the encounter actually contained.

Adult rehabilitation presents a substantially different documentation task from the physician encounters on which ambient AI systems have primarily been developed and evaluated. Rather than documenting diagnoses and treatment plans, rehabilitation notes also need to capture functional performance: the activities performed, assistance required, compensatory strategies used, environmental affordances, safety considerations, and changes in patient function. These observations are usually abstracted from lengthy, task-oriented therapy sessions and expressed using discipline-specific terminology and abbreviations. Therapists must compress an hour or more of interactive treatment into a few sentences, while preserving details that support clinical decision-making and satisfy payor and institutional documentation policy, which in post-acute care changes frequently. Critically, much of this content is established by observation, physical handling, and standardized measurement, such as timed walks, repetition counts, ambulation distances, goniometry, rather than by clinician-patient conversation, so omitting or fabricating a functional finding carries far greater consequence than an error of style or wording. The literature on ambient AI for clinical documentation in rehabilitation settings is more recent and less developed. Amenyo et al.^15^ evaluated AI-generated SOAP notes in a pediatric rehabilitation setting using 432 notes evenly divided among human-authored, commercial LLM-generated, and fine-tuned LLM generated outputs, finding that AI tools produced notes of comparable quality to those written by clinicians. However, that study used short clinician summaries as inputs rather than transcripts from full therapy sessions, which doesn’t fully reflect the real-world use case. A parallel qualitative study at the same facility found documentation challenges are sociotechnical in nature, shaped by clinical workflows, organizational policies, and system constraints, and sustained adoption requires flexible integration supporting clinician autonomy rather than technical performance alone.^16^ Together, these studies establish the feasibility of AI-assisted documentation in rehabilitation but leave important gaps in understanding how ambient AI systems perform during full-length therapy encounters, particularly whether generated notes accurately capture clinically relevant information and how performance should be evaluated.

Our study aimed to determine the extent to which ambient AI systems can recover clinically relevant information documented by rehabilitation therapists from recorded therapy sessions and, critically, how much of that information is observable in the recordings themselves. To our knowledge, this is the first comprehensive evaluation of ambient AI for clinical documentation using full-length recordings of adult rehabilitation therapy sessions paired with therapist-authored clinical notes from real-world rehabilitation settings. The study design and evaluation framework are illustrated in Fig 1. We evaluated seven ambient AI systems using 153 video-recorded rehabilitation sessions from real-world rehabilitation practice: Study 1 comprised 45 sessions (19 occupational therapy, 19 physical therapy, and 7 speech-language pathology), while Study 2 comprised 108 sessions (102 occupational therapy and 6 physical therapy). Each session was paired with a reference clinical note authored by the treating therapist as part of routine clinical documentation. The ambient AI systems we tested span three classes: one built on a frontier general-purpose LLM (GPT-5 Pro^17^), two commercial clinical products (AWS HealthScribe^18^, which operates end-to-end on session audio, and JSL Text2SOAP^19^), and four built on open-weight biomedical LLMs (MedGemma-27B-it^20^, Llama3-Med42-70B^21^, Llama3-OpenBioLLM-8B^22^ and Asclepius-Llama3-8B^23^).

**Fig. 1.**
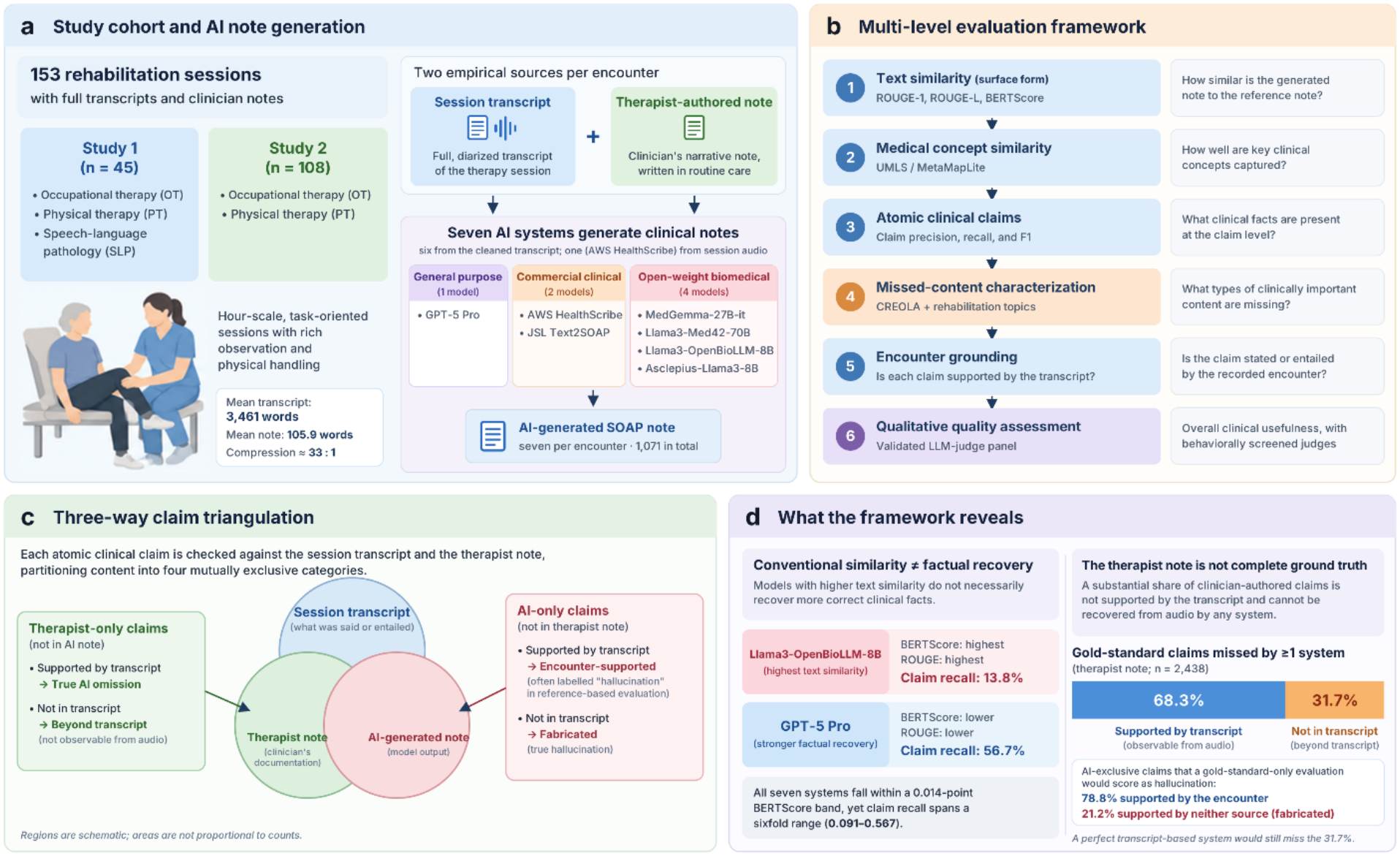
Study design and source-grounded framework for evaluating ambient AI for clinical documentation. a, Overview of the study cohort and AI note-generation workflow. The study included 153 video-recorded rehabilitation sessions with full session transcripts and therapist-authored clinical notes from the Study 1 (n = 45) and Study 2 (n = 108) datasets. Session transcripts were provided to six ambient AI systems built on general-purpose, commercial clinical and open-weight biomedical models, and session audio to a seventh (AWS HealthScribe), to generate SOAP-format clinical notes. b, Multi-level evaluation framework. AI-generated notes were evaluated using complementary measures spanning surface-form text similarity, medical concept similarity, atomic clinical claim recovery, characterization of missed clinical content, grounding of generated claims in the recorded encounter and qualitative assessment using a behaviorally validated LLM-judge panel. c, Source-grounded three-way claim triangulation. Atomic clinical claims were compared across the session transcript, therapist-authored note and AI-generated note, enabling claims absent from the AI note to be distinguished as true omissions when supported by the transcript or as beyond-transcript content when not observable in the recorded encounter. Similarly, AI-exclusive claims were distinguished as encounter-supported when grounded in the transcript or fabricated when unsupported by either source. d, Key insights revealed by source-grounded evaluation. Conventional measures of note similarity can diverge substantially from factual claim recovery, while treating the therapist-authored note as complete ground truth can misclassify encounter-supported AI content as hallucination and penalize AI systems for clinical information that is not observable from the transcript. In this study, the model with the highest text similarity recovered 13.8% of therapist-documented claims compared with 56.7% for GPT-5 Pro; 31.7% of the therapist-note claims that systems missed were not supported by the transcript, whereas 78.8% of AI-exclusive claims were supported by the recorded encounter. Together, the framework evaluates clinical documentation against both the reference note and the underlying encounter, separating factual recovery, fabrication, and limits imposed by source observability.

Six of the seven systems were provided with the full session transcript and prompted to generate a SOAP-format clinical note; AWS HealthScribe was provided with the original session audio and exposes no prompting interface (see Methods for details). Generated and the gold standard notes are then compared on three complementary axes: 1) lexical overlap using conventional natural language processing (NLP) metrics such as ROUGE score and BERTScore; 2) ontology coverage using concepts extracted following the Unified Medical Language System (UMLS) with MetaMapLite; and 3) atomic claims, extracted by LLM to decompose each note into independently verifiable statements, retaining only those entailed by their own source document, and scoring the remainder by entailment against the paired note in both directions. Claims from the AI note were scored against the gold standard note, yielding claim precision, and claims from the gold standard note were scored against the AI note, yielding claim recall. We then characterize what is missed, both by CREOLA,^24^ an established clinical-safety taxonomy for errors in generated medical summaries, and by the rehabilitation-specific topics that taxonomy does not cover. Finally, we decompose the session transcripts in the same way and ground every claim against the recorded encounter as well as against the therapist’s note. This separates true fabrication from clinically valid information the gold standard note omitted, and it quantifies how much rehabilitation documentation is never spoken and is therefore unavailable to any audio-based system.

Note quality was additionally rated against a rubric by a panel of LLM judges, screened for behavioral soundness before use (Methods). Terms used in specific technical senses throughout, including atomic claim, decomposition, entailment, degeneracy, transcript grounding, and the fabrication and beyond-transcript categories, are defined in Supplementary Note 5.

The contributions of this study are:

1) the first claim-level evaluation of ambient AI documentation on full length adult rehabilitation therapy sessions;
2) a source-grounded evaluation framework that removes the gold-standard as truth assumption;
3) quantification of an upper bound on what any audio- or transcript-based ambient AI system can achieve in rehabilitation documentation;
4) evidence that conventional similarity metrics invert the true ranking on this corpus, selecting the weakest system by claim recovery and rejecting the strongest; and
5) evidence that LLM-as-a-judge panels cannot be validated by inter-judge agreement, which fails to identify judges that award credit to degenerate notes, and that the dimensions most relevant to clinical safety, such as fabrication and potential harm, cannot be scored reliably by such panels and must instead be measured against the source.

## RESULTS

Three results frame everything that follows and are summarized in Fig. 1d. Conventional text similarity did not track factual recovery. The system ranked highest on every text-similarity metric recovered 13.8% of therapist-documented claims, while GPT-5 Pro recovered 56.7%. Treating the therapist’s note as complete ground truth misclassifies encounter-supported content as hallucination: 78.8% of AI-exclusive claims were supported by the transcript. And a substantial share of rehabilitation documentation is not recoverable from audio at all: 31.7% of the therapist-documented claims that systems missed had no transcript support.

### Dataset

We have a total of 153 video recordings collected from real-world rehabilitation encounters, spanning two sets: Study 1 (45 encounters) and Study 2 (108 encounters). . Only audio was transcribed with speaker diarization, yielding a transcript paired with the gold standard clinical note written for that session by the treating rehabilitation therapist.

Transcripts averaged 3,461 words (SD 1,825, median 3,028, range 325–12,154) and the gold standard clinical notes 105.9 words (SD 61, median 91, range 8–398), so the documentation task is highly compressive. The ratio of mean transcript length to mean note length was approximately 33:1. The two corpora differ substantially in this respect. Study 1 transcripts average 2,189 words (SD 865, median 2,096, range 541-4,731) against notes of 163.5 words (SD 67, range 67-398), a 13:1 ratio, whereas Study 2 transcripts averages 3,991 words (SD 1,860, median 3,660, range 325-12,154) against notes of 82.0 words (SD 38.7, range 8-192), a 49:1 ratio. This follows from the designs of the two source studies — shorter, more frequent sessions in Study 1 and a single longer session per day in Study 2 (Methods, Corpus). Study 2 sessions therefore generate substantially more recorded dialogue per documented session, and a Study 1 note covers a shorter interval of treatment at greater length. Pooled values will be used throughout, and per-corpus results are available in Supplementary Table 8. The gold standard clinical notes were written at a mean Flesch-Kincaid grade level of 9.2 (SD 1.3, median 9.2, range 6.1–13.8) and made heavy use of discipline-specific abbreviations for assistance levels and functional measures.

Each note was decomposed into atomic clinical claims — the smallest self-contained statements a document makes, such as "client ambulated 200 feet with a rolling walker" — so that two documents can be compared statement by statement rather than word by word (Supplementary Note 5). Atomic decomposition of gold standard clinical notes yielded 2,483 pooled raw claims. Each claim was then tested for entailment by the note it was derived from, and the 11 claims (0.4%) that were not entailed by their source document were discarded as decomposition artifacts, leaving 2,472 verified claims (99.6%). Notes had a mean of 16.2 verified claims, again differing by corpus (Study 1 23.4, Study 2 13.1). Separately, decomposition of the transcripts in the same way yielded 8,520 verified claims (Study 1 1,890, Study 2 6,630) and a mean of 55.7 verified transcript claims per encounter.

Retention after self-verification was uniformly high for generated notes and did not vary meaningfully by system: 99.8% for GPT-5 Pro (13,952/13,982), 99.7% for Llama3-Med42-70B and Llama3-OpenBioLLM-8B, 99.6% for AWS HealthScribe (10,358/10,396), 99.4% for JSL Text2SOAP and Asclepius-Llama3-8B, and 99.2% for MedGemma-27B-it (Supplementary Table 1). Self-verification removed few claims for any system, including the open-weight models.

Claim density differed between document types. Valid gold standard notes yielded one verified claim per 6.6 words, and transcripts yielded one per 62.1 words. This is roughly a ninefold difference in information density that motivates the separate transcript-grounded analyses described below.

### System Reliability of Clinical Note Generation

Reliable note generation is a prerequisite for accuracy evaluation, and all seven systems met it (Table 1). A degenerate output is one that is not a clinical note at all: empty, soft refused by the LLM, consisting of a continuation of the transcript dialogue rather than a summary, reproducing the prompt or transcript verbatim, or otherwise containing no note-form clinical content. Degeneracy is a property of the emitted output and was adjudicated without reference to the therapist-authored note.

Across 1,071 model-encounter pairs, 5 (0.5%) produced degenerate outputs. GPT-5 Pro, AWS HealthScribe, Llama3-Med42-70B, Asclepius-Llama3-8B and Llama3-OpenBioLLM-8B produced a valid note in every encounter (0/153 degenerate outputs). MedGemma-27B-it produced three repetition-loop generations (3/153), all on Study 2 encounters at the upper end of the transcript-length distribution. Each began as well-formed SOAP prose and then repeated a single sentence to the output limit; none was empty. JSL Text2SOAP produced two transcript echoes rather than notes (2/153), including one Study 1 session that returned a 42-character fragment of the transcript. No system produced a soft refusal or an empty generation in any encounter; all five degenerate outputs were repetition loops or transcript echoes.

JSL Text2SOAP used a fixed 4,096-token context window. After reserving the output budget, transcripts exceeding the remaining input budget were truncated before generation. We report the resulting encounter counts and proportions below. Against a median Study 1 transcript of 10,679 characters, 28 of 45 Study 1 sessions exceeded the usable prompt budget and were truncated before generation. On Study 2 the median fraction of the prompt JSL Text2SOAP saw was 0.493 (range 0.167–0.986). It generated roughly half a typical transcript. JSL Text2SOAP’s results should therefore be read as reflecting a system operating on truncated input for most encounters, a deployment constraint of the vendor artifact rather than a modelling choice.

Denominators differ across analyses and are defined in Methods, Evaluation Design and Reporting Denominators. Lexical, embedding, and ontology metrics require only non-empty text and are computed over 153 encounters for every system, including all five outputs subsequently classified as degenerate, none of which was empty. Claim-level and transcript-grounded analyses require extractable clinical content and are computed over each system’s non-degenerate subset: 150 of 153 for MedGemma-27B-it, 151 for JSL Text2SOAP, and 153 for the remaining five systems.

### Morphological Evaluation using Conventional Metrics

We evaluated all seven systems with the standard metrics in this literature: ROUGE-1, ROUGE-L, BERTScore, and ontology (UMLS concept) coverage F1 (Table 1).

**Table 1.** Lexical, semantic, and ontology-based similarity between generated and gold standard notes, pooled across both corpora (n = 153 encounters). Mean [95% CI], percentile bootstrap over per-encounter values (10,000 resamples). Pooling is over the 153 individual encounter values rather than an average of the two corpus means, which would weight each Study 1 encounter 2.4× as heavily as a Study 2 one. The final column gives the non-empty outputs with its Study 1 + Study 2 split; every system produced a non-empty note in every encounter. Values include the five outputs subsequently classified as degenerate; non-degenerate counts are reported separately in Table 3. Ontology F1 and IoU are computed over UMLS CUIs extracted with MetaMapLite against the 2022AB ontology. JSL Text2SOAP outputs were decoded from the vendor’s double-JSON encoding before analysis. Per-session values for every system are given in Supplementary Table 8; the same metrics with note-length, entropy, and readability characterization are in Supplementary Table 2.

| System | ROUGE-1 | ROUGE-L | BERTScore | Ontology F1 | Ontology IoU | n non-empty |
|---|---|---|---|---|---|---|
| GPT-5 Pro | 0.215<br>[0.201, 0.230] | 0.110<br>[0.104, 0.115] | 0.829<br>[0.828, 0.830] | 0.186<br>[0.176, 0.196] | 0.104<br>[0.098, 0.110] | 153/153<br>(45+108) |
| AWS HealthScribe | 0.170<br>[0.158, 0.183] | 0.091<br>[0.086, 0.097] | 0.822<br>[0.821, 0.824] | 0.174<br>[0.164, 0.185] | 0.097<br>[0.090, 0.104] | 153/153<br>(45+108) |
| JSL Text2SOAP | 0.193<br>[0.183, 0.205] | 0.114<br>[0.108, 0.119] | 0.830<br>[0.828, 0.831] | 0.147<br>[0.137, 0.158] | 0.081<br>[0.075, 0.087] | 153/153<br>(45+108) |
| MedGemma-27B-it | 0.241<br>[0.228, 0.253] | 0.128<br>[0.123, 0.134] | 0.832<br>[0.830, 0.834] | **0.246**<br>[0.234, 0.257] | **0.142**<br>[0.135, 0.149] | 153/153<br>(45+108) |
| Llama3-Med42-70B | 0.229<br>[0.216, 0.241] | 0.123<br>[0.117, 0.128] | 0.827<br>[0.825, 0.828] | 0.180<br>[0.168, 0.191] | 0.101<br>[0.094, 0.108] | 153/153<br>(45+108) |
| Asclepius-Llama3-8B | 0.199<br>[0.189, 0.209] | 0.121<br>[0.116, 0.126] | 0.832<br>[0.830, 0.834] | 0.177<br>[0.164, 0.191] | 0.100<br>[0.092, 0.108] | 153/153<br>(45+108) |
| Llama3-OpenBioLLM-8B | **0.248**<br>[0.236, 0.260] | **0.138**<br>[0.133, 0.143] | **0.836**<br>[0.834, 0.838] | 0.160<br>[0.150, 0.171] | 0.088<br>[0.082, 0.095] | 153/153<br>(45+108) |

No two metric families in Table 1 agreed on which system performed best. Llama3-OpenBioLLM-8B scored highest on all three text-similarity metrics (ROUGE-1 0.248, ROUGE-L 0.138, BERTScore 0.836) but placed sixth on ontology F1 (0.160). MedGemma-27B-it led both ontology measures (F1 0.246, IoU 0.142) while placing second on ROUGE-1. GPT-5 Pro did not have the highest point estimate on any of the five metrics, ranking fourth on ROUGE-1 (0.215) and sixth on ROUGE-L (0.110). Absolute values were uniformly low, as no system exceeded 0.248 on ROUGE-1 or 0.138 on ROUGE-L.

Embedding similarity showed little separation among systems in this corpus. All seven systems fell within a 0.014-point BERTScore band (0.822–0.836). Lexical-overlap metrics showed somewhat greater spread, with ROUGE-1 ranging from 0.170 to 0.248 across systems whose outputs differ substantially in length and register.

Style differences account for part of the low lexical overlap. Generated notes were longer and more explicit than the gold standard notes, with mean content-token counts (excluding stopwords) of 329 for GPT-5 Pro, 314 for HealthScribe, and 205 for Llama3-Med42-70B, 201 for MedGemma-27B-it, 128 for JSL Text2SOAP and Llama3-OpenBioLLM-8B, and 82 for Asclepius-Llama3-8B, against 68 for gold standard notes. All seven systems wrote at higher Flesch-Kincaid grade levels than the therapists (10.5-14.8 versus 9.2). Token-level Jaccard similarity did not exceed 0.087 for any system.

### Semantic Evaluation using Ontology and Medical Concepts

Because concept-coverage scores are widely reported in this literature, we audited what the extractor matched by inspecting the 20 most frequent concepts in gold standard notes and in notes from the two best-performing systems (Table 2). Many high-frequency detections were function words, discourse terms, or abbreviation-collision artifacts, and three artifact classes accounted for the majority.

**Table 2.**
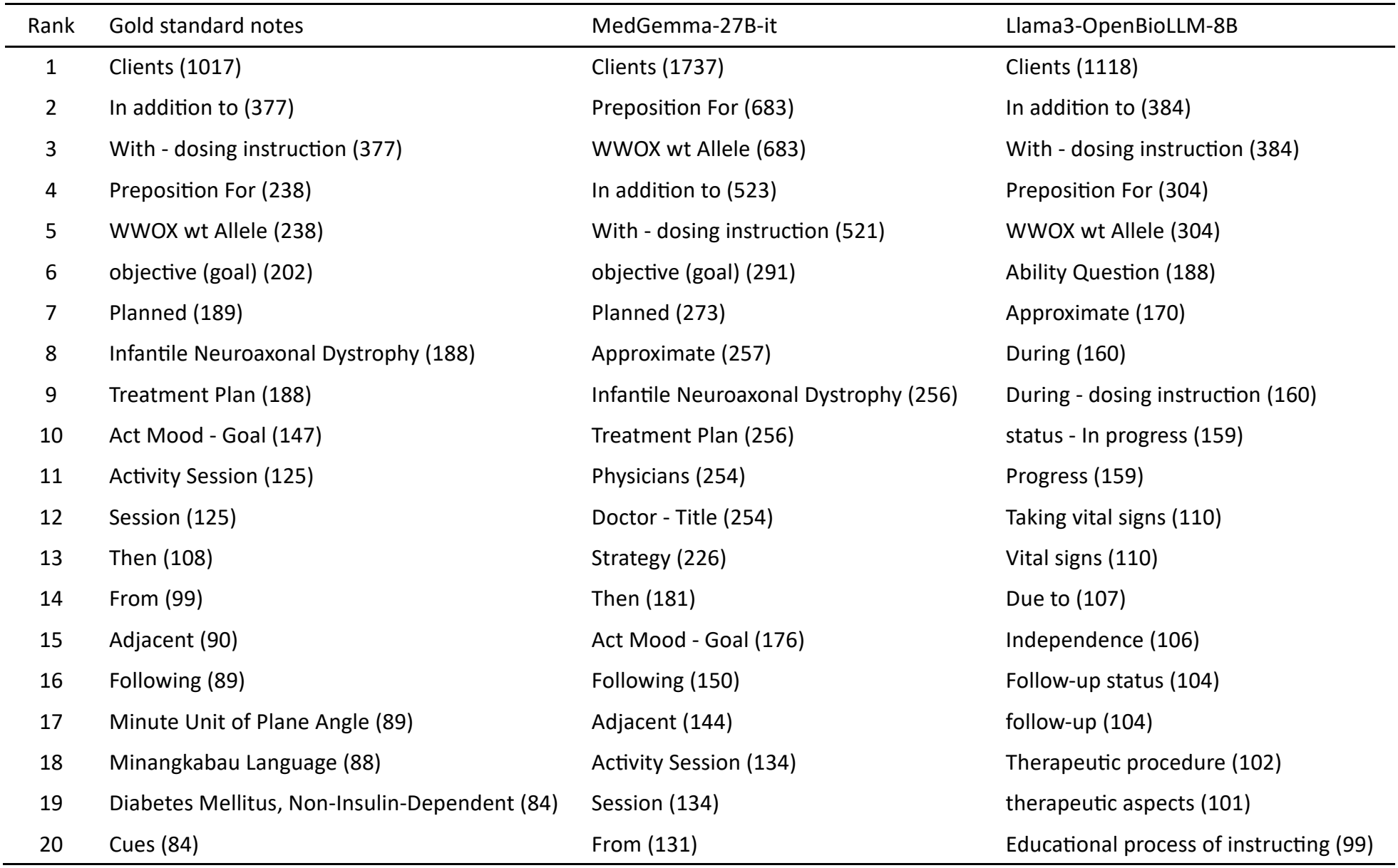
Twenty most frequent UMLS concepts in gold standard notes and in the two systems selected on text-similarity and ontology coverage respectively from Table 1. Concepts were extracted with MetaMapLite against the UMLS 2022AB ontology; parenthetical values are total detection counts across the 153 encounters (repeats within a note included). Concepts in italics are audited artifacts (function words, discourse connectives, dosing-instruction fragments, and spurious mappings such as gene alleles, language names, and unrelated diseases) that do not plausibly reflect note content. The equivalent table for all seven systems, using encounter-presence counts, is Supplementary Table 6.

First, function words and discourse terms were mapped to UMLS concepts. The most frequent detections in gold standard and generated notes were *in addition to, for, from, then*, and the dosing-instruction senses of *with* and *during*.

Second, rehabilitation shorthand collided with unrelated terminology. The notation *min A* (minimal assistance) matched both "Minangkabau language" and "Minute" (89 detections in gold standard notes); *STS* (sit-to-stand) matched the sclerosant sodium tetradecyl sulfate (34 detections); and "WWOX wt Allele" appeared among the top detections in all three columns (238, 683, and 304 detections respectively); and *INAD* matched "Infantile Neuroaxonal Dystrophy" (188 detections).

Third, the concepts shared across columns were predominantly artifacts rather than clinical content. Only five concepts appeared in all three top 20 lists — *Clients*, *In addition to*, *With* - dosing-instruction, *Preposition For*, and *WWOX wt Allele* — and four of the five are audited artifacts. Overlap with the gold standard notes otherwise differed between the two systems. MedGemma-27B-it shared 16 of its 20 most frequent concepts with the gold standard notes, whereas Llama3-OpenBioLLM-8B shared only those five. This divergence tracks ontology F1 (0.246 versus 0.160) but not the text-similarity metrics on which both systems were selected, where Llama3-OpenBioLLM-8B ranked first on all three.

Because artifacts appear on both sides of the comparison, they inflate the measured intersection. Removing the 198 artifact CUIs (identified by the rules in Methods) from both the gold standard and the generated concept sets reduced MedGemma-27B-it’s ontology F1 from 0.246 [0.234, 0.257] to 0.166 [0.156, 0.176], a 32.5% relative drop; 43.7% of its matched concepts were artifacts. Llama3-OpenBioLLM-8B fell from 0.160 [0.150, 0.171] to 0.103 [0.093, 0.112] (35.9% relative), with 45.9% of its matched concepts artifactual. Asclepius-Llama3-8B fell furthest from 0.177 to 0.084 (52.7% relative), with 62.1% of its matched concepts artifactual (Supplementary Table 6). Every system fell, and the systems with the weakest genuine agreement fell furthest. The ontology F1 and IoU values in Table 1 are therefore upper bounds on true concept agreement. The principal conclusions do not depend on the absolute magnitude of the unfiltered ontology scores.

### Atomic Claim-level Evaluation

We decomposed both gold standard and generated notes into atomic, independently verifiable clinical claims and used binary entailment — testing whether a reader of one note would have to accept a given claim from the other as true — to compute, for each note, claim recall (share of gold standard claims entailed by generated note) and claim precision (share of generated note claims entailed by gold standard note). Gold standard notes had a mean of 16.2 claims per note, and this per-note claim count is the denominator for claim recall.

**Table 3.** Claim-level factuality of AI-generated notes against gold standard notes, pooled across both corpora. Claim recall is the share of gold standard claims entailed by the generated note; claim precision is the share of generated claims entailed by the gold standard note. F1 was computed per note as the harmonic mean of that note’s recall and precision and then averaged across notes; it is therefore not the harmonic mean of the tabulated means. Values are means over each system’s non-degenerate notes; the final column reports non-degenerate notes out of 153 encounters, with the Study 1+ Study 2 split. Best value per metric in bold.

| System | Claim recall | Claim precision | Claim F1 | Gold claims/note | Pred claims/note | Non-degenerate |
|---|---|---|---|---|---|---|
| GPT-5 Pro | **0.567**<br>**[0.537, 0.597]** | 0.205<br>[0.185, 0.225] | **0.267**<br>**[0.247, 0.287]** | 16.2 | 91.4 | 153/153 (45+108) |
| AWS HealthScribe | 0.374<br>[0.347, 0.402] | 0.167<br>[0.146, 0.187] | 0.185<br>[0.167, 0.203] | 16.2 | 67.9 | 153/153 (45+108) |
| JSL Text2SOAP | 0.109<br>[0.092, 0.127] | 0.151<br>[0.134, 0.168] | 0.089<br>[0.076, 0.102] | 16.1 | 32.2 | 151/153 (44+107) |
| MedGemma-27B-it | 0.374<br>[0.342, 0.404] | **0.238**<br>**[0.217, 0.260]** | 0.244<br>[0.226, 0.262] | 16.3 | 53.1 | 150/153 (45+105) |
| Llama3-Med42-70B | 0.286<br>[0.259, 0.314] | 0.218<br>[0.195, 0.241] | 0.196<br>[0.178, 0.213] | 16.2 | 48.2 | 153/153 (45+108) |
| Asclepius-Llama3-8B | 0.091<br>[0.074, 0.109] | 0.180<br>[0.160, 0.202] | 0.077<br>[0.063, 0.091] | 16.2 | 20.1 | 153/153 (45+108) |
| Llama3-OpenBioLLM-8B | 0.138<br>[0.118, 0.158] | 0.163<br>[0.141, 0.187] | 0.102<br>[0.087, 0.118] | 16.2 | 29.4 | 153/153 (45+108) |

GPT-5 Pro achieved the highest claim recall (0.567) and F1 (0.267), recovering about 1.5 times the share of gold standard facts as AWS HealthScribe (0.374). The difference is large and consistent across encounters, with the median paired difference being +0.182 and Wilcoxon signed-rank p = 2.8×10⁻²² over 153 paired encounters.

MedGemma-27B-it is the strongest open-weight system, matching AWS HealthScribe on claim recall (0.374) while exceeding AWS HealthScribe on claim precision (0.238 versus 0.167) and claim F1 (0.244 versus 0.185). Closed-source systems outperformed open-weight biomedical models on claim recall in aggregate (0.351 versus 0.221), but this gap is driven by GPT-5 Pro rather than a uniform advantage.

MedGemma-27B-it and Llama3-Med42-70B both outperform JSL Text2SOAP on every claim-level metric. Access modality did not consistently distinguish performance in this evaluation.

JSL Text2SOAP scored mid-range on ROUGE and BERTScore but recovered few gold standard claims (claim recall 0.109), the clearest single illustration that lexical similarity did not track faithful capture of clinical content. Its results must also be read against the truncation constraint described above.

Read against Table 1, these results invert the ranking that conventional metrics produce. Llama3-OpenBioLLM-8B, which scored the highest on ROUGE-1, ROUGE-L and BERTScore, recovered 13.8% of gold standard claims. GPT-5 Pro, which recovered 56.7%, ranked fourth on ROUGE-1 and sixth on ROUGE-L. Across the seven systems, claim recall spans a sixfold range (0.091-0.567) while BERTScore spans 0.014 points and ROUGE-1 spans 0.078. A reader ranking these systems by any conventional metric would select the weakest system by atomic claim recovery and reject the strongest.

Precision must be read alongside output length. Systems producing shorter notes have fewer claims available to be judged, and the two lowest-recall systems (Asclepius-Llama3-8B at 0.091, JSL Text2SOAP at 0.109) also produce the fewest claims per note (20.1 and 32.2, against GPT-5 Pro’s 91.4). No system exceeded 0.238 precision, meaning that for every system most generated claims were not entailed by the gold standard note. Because the gold standard note is selective, these claims not entailed by the gold standard note are not equivalent to fabricated claims. Transcript grounding addresses this distinction below.

### Claim Category Analysis

Pooled across systems and encounters, 12,843 model-encounter claim instances from gold standard notes were not entailed by the corresponding AI note; because a claim missed by several systems is counted once per system, this exceeds the number of distinct claims. Under the CREOLA content taxonomy,^24^ current issues accounted for 3,639 (28%) and information and plan for 3,535 (28%), while past medical, medication, family and social history (PMFS history) accounted for 193 (2%). A further 5,475 claims (43%) fitted no CREOLA category.

After exact-string deduplication, the 854 unique uncategorized claim strings were assigned to 30 topics by single-level TopicGPT modelling^25^; counts in Table 4 are model–encounter instances, so a claim missed by multiple systems contributes multiple instances. Ranked by instance count, these are dominated by client goals (743), environmental context (551), transfers (549) and assistive devices (531). Table 4 reports the subset of instances carried forward to transcript grounding, which is why its counts are lower and its ordering differs.

**Table 4.** Content categories of claims missed by AI-generated notes (gold standard exclusive claims, pooled across models and both corpora; n = 12,843 model-encounter claim instances from 2,438 distinct gold standard claims). Counts in the first three columns are model-encounter pairs: a claim missed by four systems counts four times, so systems that miss the most content contribute most to those shares. Claims were classified with the CREOLA taxonomy; uncategorized claims were characterized by single-level TopicGPT modelling. "In transcript" indicates the share of missed claims entailed by the session transcript (true AI omissions); "beyond transcript" indicates claims absent from the transcript (documentation beyond the recorded dialogue). Percentages in those two columns are of the grounded subset. The final two columns recompute the same quantity over distinct gold claims, each counted once regardless of how many systems missed it, with the change in percentage points in parentheses. The transcript-present share is higher under distinct-claim weighting — 68% against 61% overall, and higher in every category and in every topic with more than 40 distinct claims — because the systems that miss the most content miss disproportionately observational material. Distinct-claim percentages for topics with fewer than 20 claims should be read as indicative only. The untruncated version, listing all 30 topics with definitions and the same distinct-claim columns, is Supplementary Table 3. Percentages are point estimates; confidence intervals for the pooled figure are given in Table 6.

| **Category** | **Missed, n (%)** | **In transcript** | **Beyond transcript** | **Distinct claims, n** | **In transcript, distinct** | **Common examples** |
|---|---|---|---|---|---|---|
| **Current issues** | 3,639 (28%) | 65% | 35% | 679 | 70% (+5) | "Client was seen for a final session."; "Client was alert."; "Client is in no acute distress." |
| **Information & plan** | 3,535 (28%) | 79% | 21% | 770 | 85% (+6) | "The next session was scheduled."; "Client was seen for an initial session."; "The client completed the CSQ-8." |
| **PMFS history** | 193 (2%) | 62% | 38% | 38 | 74% (+12) | "Client reports she completes financial management independently."; "Client was unsuccessful due to hemiplegia on right side." |
| **No CREOLA label recorded** | 1 (0%) | 100% | 0% | 1 | 100% |  |
| **Uncategorized** | 5,475 (43%) |  |  | 950 |  |  |
| Client Goals | 503 (4%) | 82% | 18% | 114 | 88% (+6) | "Client is agreeable to therapy session."; "Client is agreeable to the session."; "Client is agreeable." |
| Environmental Context | 487 (4%) | 44% | 56% | 78 | 51% (+7) | "Client is supine in bed."; "Client was seen in his home."; "Client was seen at his home." |
| Assistive Devices | 473 (4%) | 38% | 62% | 75 | 43% (+5) | "Client was seated in a wheelchair."; "Client is seated in a bedside wheelchair."; "Client is seated in a wheelchair." |
| Transfers | 464 (4%) | 36% | 64% | 74 | 42% (+6) | "Client completed car transfer at sedan height."; "Client transferred at a supervision level with verbal cues for board placement and technique." […] |
| Sit-to-Stand Transitions | 309 (2%) | 41% | 59% | 49 | 45% (+4) | "Client performed STS transfer at a (S) level."; "Client required minimal assistance to adequately shift weight forward."; "Client completed 1 STS trial with maximum assistance at the sink." |
| Ambulation | 308 (2%) | 19% | 81% | 48 | 23% (+4) | "Client ambulated throughout crowded environment."; "Client ambulated >200 feet down empty hallway."; "No LOB noted during ambulation down hallway." |
| Emotional Expression | 258 (2%) | 49% | 51% | 44 | 50% (+1) | "Client is pleasant."; "The client is pleasant."; "The client was pleasant." |
| Cueing and Guidance | 251 (2%) | 62% | 38% | 39 | 62% (+0) | "Client required moderate guided cues to evaluate performance."; "When exiting the car, client required moderate cues for safe hand placement." |
| Activity Participation | 238 (2%) | 49% | 51% | 45 | 60% (+11) | "Client participated in golf putting task x 3 trials at a close (S) level."; "Client required close (S) for placing ball on ground during golf putting task." |
| Self-Care Activities | 207 (2%) | 58% | 42% | 38 | 63% (+5) | "Client doffed shoes with dressing stick at supervision level with cues."; "Client washed hands at the sink at a supervision (S) level."; "Client was able to take off shoes with ease." |
| Encouragement / Motivation | 198 (2%) | 89% | 11% | 40 | 88% (−1) | "Client was agreeable to the session."; "Client was pleasant."; "Client is agreeable to PT session." |
| Task Completion | 171 (1%) | 36% | 64% | 28 | 36% (+0) | "Client is able to open door without assistance."; "Client was able to position the board himself."; "Positioning the board himself is a noted improvement." |
| Strength and Endurance | 171 (1%) | 47% | 53% | 31 | 55% (+8) | "Client completed bridging while supine in bed with moderate assistance to block both knees."; "Client completed 15 repetitions with good endurance." |
| Balance | 157 (1%) | 24% | 76% | 26 | 27% (+3) | "No LOB noted during cone retrieval."; "Client has fair balance."; "Client required moderate assistance to maintain upright posture and balance." |
| Stair Navigation | 156 (1%) | 18% | 82% | 23 | 17% (−1) | "Client ambulated to stairs using single point cane."; "Client ascended 4 stairs x 4 trials using cane in right hand without handrails." |

Grounding each missed claim against the transcript using binary entailment, with the entire transcript as the premise, showed two structurally different causes, with a systematic gradient by content type (Table 4). 79% of missed information-and-plan claims and 65% of current-issues claims were present in the transcript: available to the models and missed regardless. Functional and mobility content showed the opposite pattern: stair navigation (82% absent from the transcript), ambulation (81%), balance (76%), transfers (64%) and task completion (64%) were largely never spoken aloud. Statements such as “no LOB noted during cone retrieval” or “client ambulated >200 feet down empty hallway” are recorded from direct observation and measurement rather than dialogue.

### Performance by Therapy Discipline

Discipline coverage is uneven across the two corpora (Study 1: 19 occupational therapy, 19 physical therapy, 7 speech-language pathology; Study 2: 102 occupational therapy, 6 physical therapy), so we examined both claim recall and unspoken-content share by discipline.

Claim recall differed modestly. Within Study 1, where the three disciplines are approximately balanced, recall was 0.215 for occupational therapy, 0.157 for physical therapy and 0.217 for speech-language pathology (Kruskal–Wallis p = 0.036). In exploratory system-specific analyses, the difference appeared only in the systems that recover substantial content — GPT-5 Pro (p = 0.042), AWS HealthScribe (p = 0.025) and Llama3-Med42-70B (p = 0.025) and not in the three lowest-recall systems, where performance is near the floor in every discipline. Because discipline and corpus are unevenly distributed, pooled discipline estimates should not be interpreted as discipline effects. 102 of 121 occupational therapy encounters are from Study 2 while 19 of 25 physical therapy encounters are from Study 1.

The share of gold standard claims not entailed by the transcript followed the ordering the observability account predicts. Within Study 1, physical therapy documentation contained the largest proportion of claims with no transcript support (52.2% [40.8, 63.7]), occupational therapy an intermediate proportion (38.7% [30.0, 47.5]), and speech-language pathology the smallest (30.7% [22.5, 40.3]). Only the physical therapy and speech-language pathology intervals fail to overlap, and by a margin of half a percentage point; occupational therapy overlaps both. With 19, 19 and 7 encounters per discipline these estimates are descriptive, and we do not test the ordering.

Speech-language pathology is represented by seven encounters and Study 2 physical therapy by six, so these are reported descriptively because of the small sample. Patient demographic data were not available in the analytic extracts, so no analysis by age, sex, race, ethnicity, or primary language is possible.

### Encounter-Level Evaluation using Transcript Grounding

Because the gold standard note is itself a selective record, we scored claims across the transcript, gold standard note, and each generated note (Figure 2, Table 5).

**Fig. 2.**
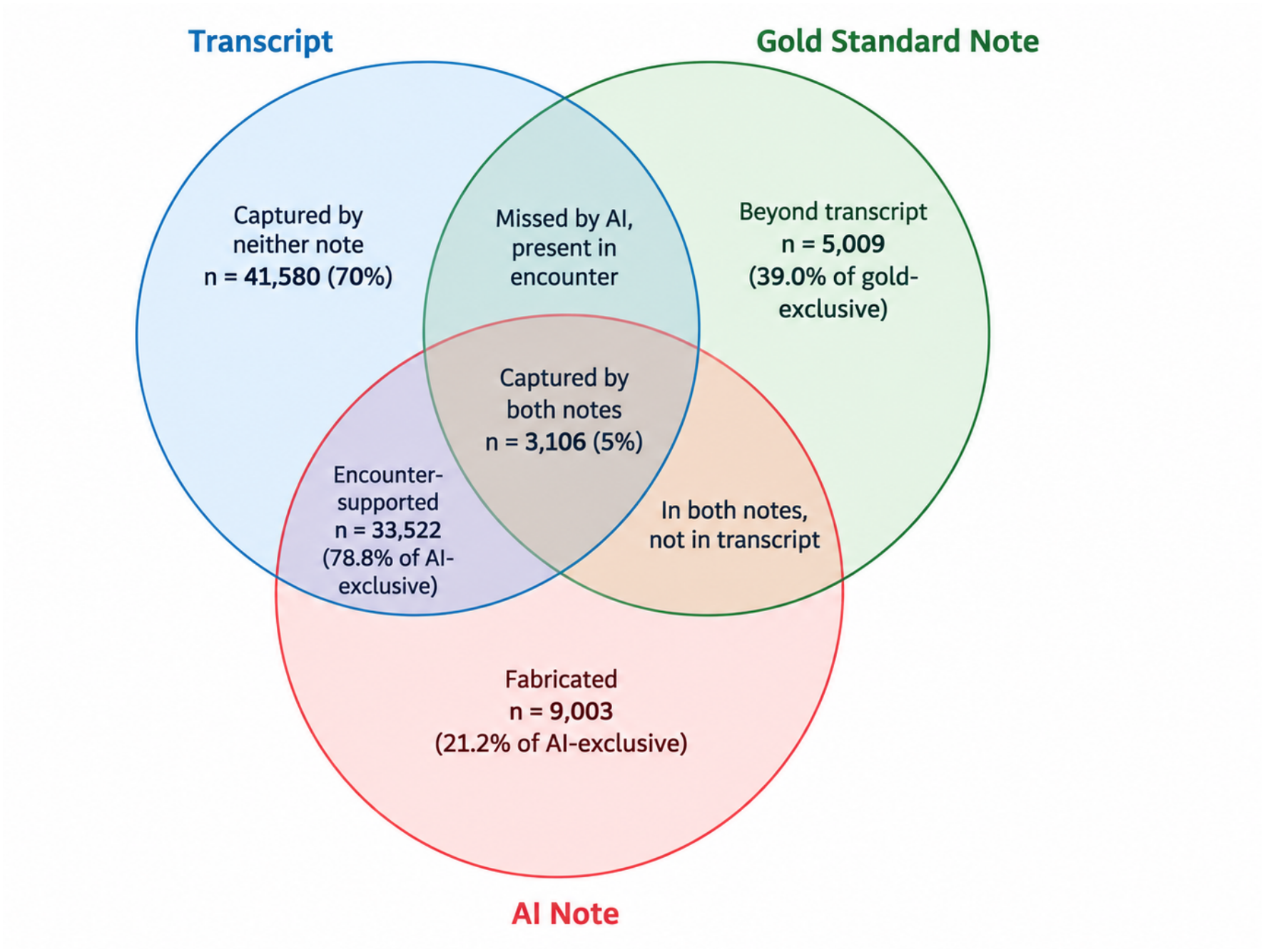
Three-way claim triangulation. Every atomic claim decomposed from the session transcript, the gold standard note, and each AI-generated note was scored by binary entailment against the other two sources, partitioning content into seven regions. Counts are pooled model-encounter claim instances across seven systems and 153 encounters; percentages are of the base named in each region, as the three analyses use different denominators. Claims present in the AI note but not the gold standard note (right and lower-right of the transcript circle) are conventionally scored as hallucinations; grounding against the encounter separates those supported by the transcript (encounter-supported, 78.8%) from those supported by neither source (fabricated, 21.2%). Claims present in the gold standard note but not the AI note divide correspondingly into content available in the transcript and missed (true model omissions) and content never spoken aloud (beyond transcript), the latter bounding what any audio-based system can recover. Regions are schematic; areas are not proportional to counts.

**Table 5.** Transcript coverage. Each of the 8,520 verified transcript claims (Study 1 1,890, Study 2 6,630) was tested for entailment by the gold standard note and by the AI-generated note for that encounter and assigned to one of four mutually exclusive categories. Values are n (% of that system’s transcript claims). Every system is scored over all 153 encounters against the same 8,520-claim denominator. No encounters are excluded. The five degenerate outputs were retained and scored as emitted, so rows are directly comparable. The Total row sums the per-system rows, so its denominator is model-encounter pairs (59,640) rather than transcript claims.

| System | Both notes | AI note only | Human note only | Neither note | Transcript claims |
|---|---|---|---|---|---|
| GPT-5 Pro | 664 (8%) | 3,516 (41%) | 60 (1%) | 4,280 (50%) | 8,520 |
| AWS HealthScribe | 573 (7%) | 3,066 (36%) | 151 (2%) | 4,730 (56%) | 8,520 |
| JSL Text2SOAP | 235 (3%) | 594 (7%) | 489 (6%) | 7,202 (85%) | 8,520 |
| MedGemma-27B-it | 582 (7%) | 2,628 (31%) | 142 (2%) | 5,168 (61%) | 8,520 |
| Llama3-Med42-70B | 533 (6%) | 2,172 (25%) | 191 (2%) | 5,624 (66%) | 8,520 |
| Asclepius-Llama3-8B | 215 (3%) | 373 (4%) | 509 (6%) | 7,423 (87%) | 8,520 |
| System | Both notes | AI note only | Human note only | Neither note | Transcript claims |
| Llama3-OpenBioLLM-8B | 304 (4%) | 643 (8%) | 420 (5%) | 7,153 (84%) | 8,520 |
| Total (pooled) | 3,106 (5%) | 12,992 (22%) | 1,962 (3%) | 41,580 (70%) | 59,640 |

Pooled across model–encounter pairs, 5% of verified transcript claims were captured by both notes and 70% by neither. GPT-5 Pro uniquely captured 41% of transcript claims against 1% uniquely captured by the gold standard note; AWS HealthScribe captured 36% against 2%. These figures reflect transcript coverage rather than documentation quality, as the decomposition retained both conversational and clinical content, resulting in generated notes that were longer than gold standard notes. The consistent pattern across all seven systems was that generated notes greatly exceeded gold standard notes in the amount of spoken content the therapist chose not to record.

Claim precision against the gold standard note treats every unmatched claim as an error, but the gold standard note is a selective record. Much of what a system writes may be true of the encounter without appearing in the gold standard note. We therefore ground every note-exclusive claim against the session transcript (Table 6).

**Table 6.** Transcript grounding of note-exclusive claims. AI-exclusive claims (present in the AI note, not entailed by the gold standard note) unsupported by the transcript are classified as fabricated; human-exclusive claims unsupported by the transcript reflect documentation beyond the recorded dialogue (clinical inference, direct observation, or off-audio information).

| **System** | **AI-exclusive** | **Fabricated, n (%) [95% CI]** | **Human-exclusive** | **Beyond transcript, n (%) [95% CI]** |
|---|---|---|---|---|
| GPT-5 Pro | 11,310 | 1,916 (16.9%) [15.5, 18.5] | 1,160 | 642 (55.3%) [50.8, 59.7] |
| AWS HealthScribe | 8,840 | **933 (10.6%) [8.9, 12.4]** | 1,613 | 687 (42.6%) [38.8, 46.4] |
| JSL Text2SOAP | 4,102 | 1,852 (45.1%) [42.6, 47.7] | 2,185 | 749 (34.3%) [30.1, 38.6] |
| MedGemma-27B-it | 6,095 | **518 (8.5%) [6.8, 10.7]** | 1,614 | 695 (43.1%) [38.6, 47.4] |
| Llama3-Med42-70B | 5,835 | 963 (16.5%) [14.8, 18.3] | 1,817 | 729 (40.1%) [35.7, 44.4] |
| Asclepius-Llama3-8B | 2,528 | 1,285 (50.8%) [46.3, 55.3] | 2,279 | 754 (33.1%) [29.2, 37.0] |
| Llama3-OpenBioLLM-8B | 3,815 | 1,536 (40.3%) [36.5, 44.0] | 2,175 | 753 (34.6%) [30.6, 38.8] |
| **Total** | **42,525** | **9,003 (21.2%) [20.1, 22.4]** | **12,843** | **5,009 (39.0%) [37.3, 40.6]** |

Of 42,525 AI-exclusive claims that would be classified as hallucinations against the gold standard note alone, 78.8% (33,522) were supported by the transcript, and 21.2% (9,003) were unsupported by both the gold standard note and the transcript and classified as fabricated. Approximately four-fifths of what a gold standard only evaluation scores as hallucination are therefore verifiable content from the encounter. Fabrication rates separate the systems into three tiers with little overlap. MedGemma-27B-it (8.5% [6.8, 10.7]) and AWS HealthScribe (10.6% [8.9, 12.4]) form the lowest tier and are not distinguishable from one another. Llama3-Med42-70B (16.5% [14.8, 18.3]) and GPT-5 Pro (16.9% [15.5, 18.5]) form a middle tier, separated from the lowest by non-overlapping intervals. Llama3-OpenBioLLM-8B (40.3% [36.5, 44.0]), JSL Text2SOAP (45.1% [42.6, 47.7]) and Asclepius-Llama3-8B (50.8% [46.3, 55.3]) form a third tier in which between four and five of every ten note-exclusive claims are supported by neither the note nor the recorded encounter.

MedGemma-27B-it has the lowest fabrication rate at 8.5% across 6,095 AI-exclusive claims, and its interval excludes every system except for AWS HealthScribe. Read together with Table 3, where it matches AWS HealthScribe on claim recall (0.374 for both) and exceeds AWS HealthScribe on claim precision (0.238 versus 0.167), MedGemma-27B-it is competitive with the commercial systems on both axes measured here.

JSL Text2SOAP’s fabrication rate (45.1%) should be read against its context constraint. It is the only system operating on truncated input for the majority of encounters, and a model generating from a transcript it has only partially seen has correspondingly less grounding available. Its rate is not separable from that deployment limitation and should not be read as a property of the underlying model.

Fabrication rate and factual recovery were not ordered consistently across systems. GPT-5 Pro recovers the most gold standard content of any system (claim recall 0.567) while fabricating 16.9%; Asclepius-Llama3-8B recovers the least (0.091) and fabricates at 50.8%. MedGemma-27B-it and AWS HealthScribe achieve identical recall (0.374) at the two lowest fabrication rates, while JSL Text2SOAP and Llama3-OpenBioLLM-8B combine low recall with high fabrication. A system can be verbose and largely grounded, or terse and largely ungrounded; neither output volume nor claim recall predicts fabrication.

In the reverse direction, 39.0% of the 12,843 human-exclusive claim instances (5,009) had no transcript support, meaning the therapist documented them from clinical inference, direct observation, or information not captured on audio. This share is conditional on a system having missed the claim and varies from 33.1% to 55.3% across systems, reflecting which gold standard claims each system happened to miss rather than any property of the system itself: GPT-5 Pro, which recovers the most spoken content, is left missing disproportionately observational material and shows the highest share, whereas Asclepius-Llama3-8B misses spoken and unspoken content alike and shows the lowest. Because of that dependence, the system-invariant figure below should be preferred as an estimate of what is unspoken.

Taken together, these two columns provide an empirical estimate of a transcript-based observability ceiling. Computed over the 2,438 distinct gold standard claims missed by at least one system — 98.6% of all verified gold claims — 31.7% had no support anywhere in the recorded encounter, rising to 44.0% in Study 1 and falling to 22.4% in Study 2. A system with a perfect transcript and perfect summarization would still miss that content, because it is not in the input.

### Validation and Reliability of LLM judges

Six candidate LLM judges were evaluated (DeepSeek-V3.2, Kimi-K2.5, Kimi-K2.6, grok-4.3, Llama-3.3-70B-Instruct, and Mistral-Large-3). Each judge scored all 1,071 generated notes (315 Study 1, 756 Study 2) on all six rubric dimensions. Judges were screened using a pre-specified behavioral probe consisting of 25 degenerate notes (outputs that were near-empty repetition) for which the lowest score on every graded dimension is the only defensible answer. Two judges failed. Mistral-Large-3 assigned these notes mean scores of 1.92 (relevance), 2.00 (comprehensiveness), and 2.31 (clarity), and was the most lenient judge on every dimension. Llama-3.3-70B-Instruct assigned 1.77, 2.12, and 1.65. Both generated detailed clinical justifications for findings that did not exist in the notes they were scoring. The four remaining judges floored degenerate input correctly, with probe means of 1.19–1.88 and were retained as the trusted panel (Table 7).

**Table 7.**
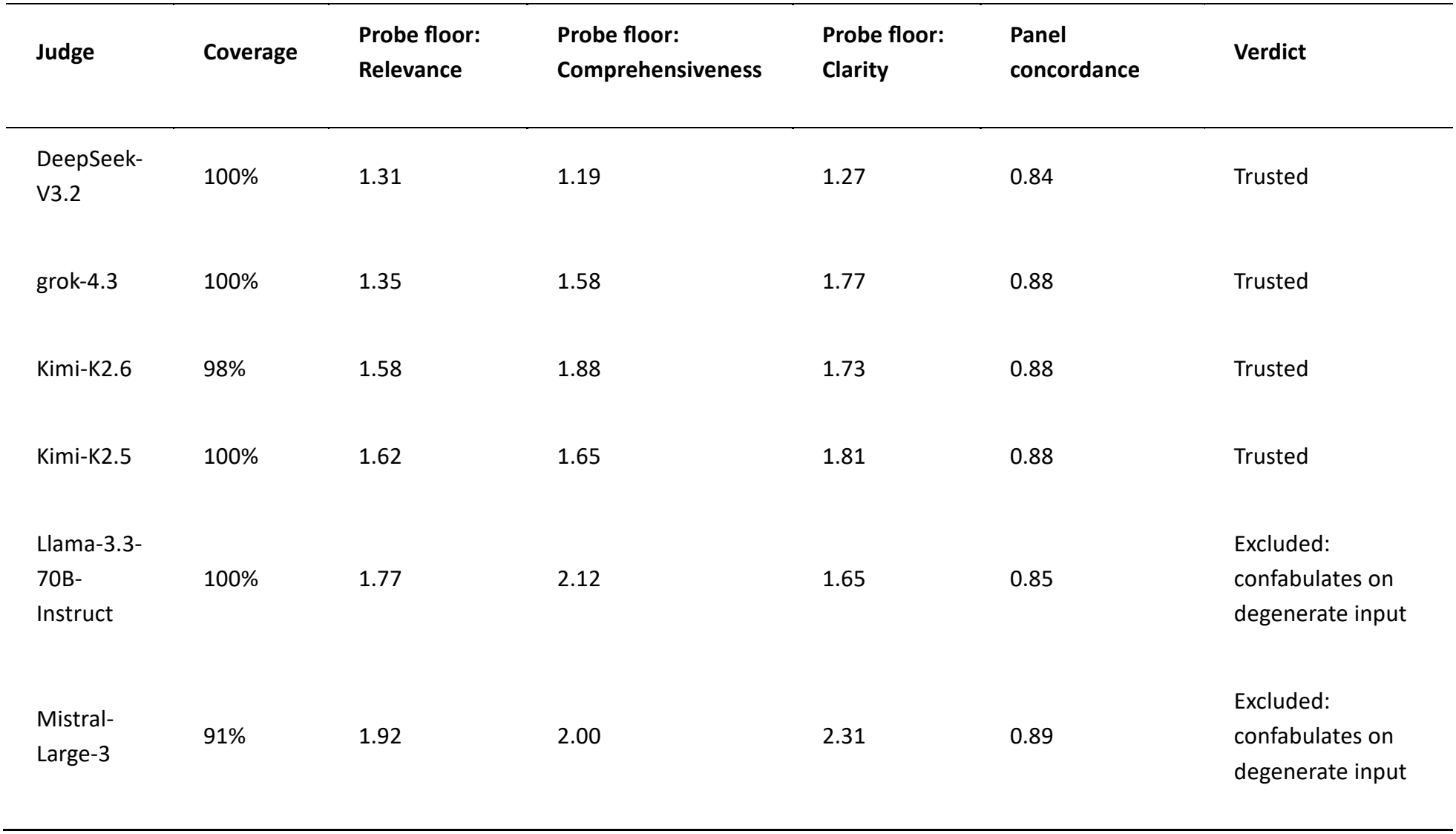
Conventional judge-quality metrics do not separate trustworthy from confabulating judges. Panel: six candidate judges, each scoring all 1,071 generated notes on six dimensions at temperature 0 (38,556 cells, 99.5% parseable). Coverage is the proportion of cells returning a parseable score. Probe floor is the mean score the judge assigned to the 25 degenerate notes, for which the correct score is 1; higher values indicate a judge awarding credit to repetitive output. Panel concordance is the Pearson correlation between a judge’s per-note quality scores and the mean of all other judges. Concordance spans 0.84–0.89 for sound and confabulating judges alike and does not separate them. Per-judge values are in Supplementary Table 5.

| **Judge** | **Coverage** | **Probe floor: Relevance** | **Probe floor: Comprehensiveness** | **Probe floor: Clarity** | **Panel concordance** | **Verdict** |
|---|---|---|---|---|---|---|
| DeepSeek-V3.2 | 100% | 1.31 | 1.19 | 1.27 | 0.84 | Trusted |
| grok-4.3 | 100% | 1.35 | 1.58 | 1.77 | 0.88 | Trusted |
| Kimi-K2.6 | 98% | 1.58 | 1.88 | 1.73 | 0.88 | Trusted |
| Kimi-K2.5 | 100% | 1.62 | 1.65 | 1.81 | 0.88 | Trusted |
| Llama-3.3-70B-Instruct | 100% | 1.77 | 2.12 | 1.65 | 0.85 | Excluded: confabulates on degenerate input |
| Mistral-Large-3 | 91% | 1.92 | 2.00 | 2.31 | 0.89 | Excluded: confabulates on degenerate input |

Conventional judge-quality metrics did not separate trustworthy from confabulating judges. Panel concordance spanned 0.84 to 0.89 across all six judges, and the single most concordant judge was Mistral-Large-3 (0.89), one of the two that failed the probe. The least concordant was DeepSeek-V3.2 (0.84), which floored degenerate input most reliably of any judge. A panel selected on inter-judge agreement alone would therefore have retained both confabulating judges and might have dropped the most behaviorally sound one. Agreement measures whether judges are scoring alike, not whether they are scoring correctly, and a panel can agree unanimously that an empty note deserves partial credit. Only the probe, which supplies an external check with a known correct answer, made the distinction.

Agreement among the trusted judges met the pre-specified reliability threshold of α ≥ 0.667 on three dimensions only (Table 7). Across all four trusted judges, Krippendorff’s α was 0.741 for comprehensiveness, 0.664 for relevance, and 0.660 for clarity. Restricting each dimension to the largest qualifying subset raised all three above it: the same three judges (Kimi-K2.5, Kimi-K2.6, grok-4.3) qualified on every dimension, giving α = 0.820 for comprehensiveness, 0.755 for clarity, and 0.697 for relevance. DeepSeek-V3.2 does not agree closely enough with the others to tighten any dimension and contributes only to the robustness check below.

Agreement remained below threshold for accuracy (α = 0.539), and far below it for fabrication (α = 0.346) and potential clinical harm (α = 0.148). Only relevance, comprehensiveness, and clarity were therefore retained for comparative evaluation. Accuracy is reported for completeness as an ordering rather than a magnitude. Fabrication and harm are not reported from judge scores at all: fabrication was instead measured directly by transcript-grounded claim analysis, and harm was not measured. This reproduces the preliminary screen, in which fabrication (α = 0.32) and harm (α = 0.16) also failed, and indicates that these two dimensions are not reliably assessable by this rubric and panel rather than that any particular judge is at fault.

System rankings were robust to panel composition. Rescoring all 1,071 notes with all four trusted judges, rather than the three qualifying on each dimension, moved every system’s composite by at most 0.15 and changed no rank (Supplementary Table 7). The largest movements were downward for Llama3-OpenBioLLM-8B (−0.15) and JSL Text2SOAP (−0.15); GPT-5 Pro moved +0.02. The ordering also held independently within each corpus (Table 8).

**Table 8.** Rubric scores by system across the three retained dimensions, with composite, accuracy, and SOAP structure rate. Values are the consensus of the qualifying three-judge panel (Kimi-K2.5, Kimi-K2.6, grok-4.3) on a 1–5 scale, scored over all 153 encounters per system including degenerate outputs. Composite is the unweighted mean of relevance, comprehensiveness, and clarity — the three dimensions meeting the pre-specified reliability floor (Table 7). Accuracy is shown for completeness but was below the reliability threshold (α = 0.539) and should be read as ordering, not magnitude; fabrication and harm are not reported, having failed the threshold. SOAP-structure rate is a direct check of the output text for non-emptiness, absence of repetition loops, and the presence of SOAP section headings. It measures form, not content, and is not the degeneracy adjudication reported in Results; Asclepius-Llama3-8B produced no degenerate output in any encounter but frequently wrote without section headings. It is not the denominator of any score in this table. Systems are ordered by composite.

| System | Relevance | Comprehensiveness | Clarity | Composite | Accuracy | SOAP-structure rate |
|---|---|---|---|---|---|---|
| GPT-5 Pro | 3.44 | 4.06 | 4.77 | 4.09 | 2.89 | 100% |
| MedGemma-27B-it | 2.54 | 2.94 | 3.58 | 3.02 | 2.37 | 97% |
| Llama3-Med42-70B | 2.26 | 2.58 | 3.57 | 2.81 | 2.11 | 100% |
| Llama3-OpenBioLLM-8B | 1.97 | 2.14 | 3.65 | 2.59 | 1.85 | 100% |
| AWS HealthScribe | 2.11 | 2.80 | 2.42 | 2.44 | 2.01 | 99% |
| JSL Text2SOAP | 1.59 | 1.68 | 2.31 | 1.86 | 1.38 | 99% |
| Asclepius-Llama3-8B | 1.53 | 1.63 | 2.25 | 1.80 | 1.39 | 89% |

### Qualitative Evaluation using a Validated Judge Panel

The validated panel scored every generated note from all seven systems across all 153 encounters, including degenerate outputs, so these denominators differ from the claim-level analyses: 1,071 candidate notes × 3 retained dimensions × 3 qualifying judges = 9,639 scored cells. A composite quality score was calculated as the unweighted mean of relevance, comprehensiveness, and clarity.

GPT-5 Pro scored highest on every retained dimension and on the composite (4.09), with a clarity score of 4.77 approaching the ceiling of the scale (Table 8). It was followed by MedGemma-27B-it (3.02), Llama3-Med42-70B (2.81), and Llama3-OpenBioLLM-8B (2.59). AWS HealthScribe scored 2.44, placing it below all three open-weight biomedical models on judged quality. JSL Text2SOAP (1.86) and Asclepius-Llama3-8B (1.80) scored lowest. The ordering held independently in both corpora, with every system’s per-corpus composite falling within 0.16 of its pooled value except GPT-5 Pro, which scored 3.93 in Study 1 against 4.19 in Study 2.

Judged quality and output reliability are distinct. SOAP-structure rate — a direct check of the output text for non-emptiness, absence of repetition loops, and the presence of SOAP structure, assessed independently of the judges — was 100% for GPT-5 Pro, Llama3-Med42-70B, and Llama3-OpenBioLLM-8B, 99% for AWS HealthScribe and JSL Text2SOAP, 97% for MedGemma-27B-it, and 89% for Asclepius-Llama3-8B. Asclepius-Llama3-8B is the lowest-scoring system on judged quality, and the least consistent in producing sectioned output, though it emitted a non-degenerate note in every encounter. JSL Text2SOAP scored second-lowest on quality while producing well-formed output in 99% of encounters. For both systems the failure is of content rather than of form.

Judged quality separates format from content unevenly across dimensions. Clarity exceeded relevance for every system, by a mean of 1.01 points, and the gap was widest for Llama3-OpenBioLLM-8B (3.65 clarity against 1.97 relevance, a gap of 1.68) and narrowest for AWS HealthScribe (2.42 against 2.11, a gap of 0.31). The three open-weight biomedical models all combine high clarity (3.57–3.65) with low relevance (1.97–2.54), a profile indicating fluent SOAP-formatted prose whose content is poorly aligned with the therapist-authored reference note. Clarity is thus the dimension most readily satisfied by surface form and the least informative about documentation adequacy, and composite scores should not be read without their component values.

Because rubric scores were assigned over all encounters irrespective of degeneracy, while claim-level metrics were restricted to non-degenerate outputs, composite scores are not comparable across systems with different SOAP-structure rates. Each row of Table 8 should be read together with its SOAP-structure rate.

Finally, these scores rank systems against one another and do not establish fitness for clinical use. No item-level human ratings were collected, so judge validity was never measured — only inter-judge agreement and behavioral soundness on degenerate input. The panel also scored each candidate note against the therapist-authored reference note without access to the session transcript, so a generated statement that is supported by the encounter but absent from the selective reference note is penalized rather than credited. Rubric scores therefore measure agreement with routine documentation practice, exactly as the claim-level precision metric does, and share its central limitation.

## DISCUSSION

Our evaluation of seven ambient AI systems across 153 full-length adult rehabilitation sessions from two corpora revealed four findings that define both the current limitations and future direction of AI-assisted rehabilitation documentation. First, all seven systems produced a usable clinical note in essentially every encounter, with 5 degenerate outputs across 1,071 model-encounter pairs (0.5%). What separates these systems is not whether they write a note, but what the note contains. Second, conventional metrics produced rankings that differed from claim-level factual recovery. Llama3-OpenBioLLM-8B scored highest on ROUGE-1, ROUGE-L and BERTScore while recovering 13.8% of gold standard claims, whereas GPT-5 Pro recovered 56.7% and ranked fourth and sixth on the two ROUGE variants; all seven systems fell within a 0.014-point BERTScore band despite a sixfold spread in claim recall. A reader ranking by any conventional metric would select the weakest system and reject the strongest. Third, once notes are decomposed into atomic claims, the best system recovered 56.7% of what the therapist documented and the median system 28.6%. Fourth, approximately one-third of verified gold standard claims were never said aloud. 31.7% of the distinct gold standard claims missed by at least one system had no support anywhere in the recorded encounter, rising to 44.0% in Study 1. This figure is computed over the distinct claims missed by at least one system — 98.6% of all verified gold claims — and therefore describes the corpus rather than the behavior of any model.

The central limitation identified by our study was not simply model performance, but a mismatch between what rehabilitation documentation records and what transcript-based systems can observe. Ambient AI relies on the premise that the encounter’s record is its conversation. In many physician encounters that premise is approximately met, because history, assessment, and plan are largely spoken. In rehabilitation, it is not. Grounding each missed claim against the transcript revealed a systematic gradient by content type (Results, “Claim Category Analysis”, Table 4). The categories most available to transcript-only systems were information and plan (79% transcript-present), current issues (65%), and past medical, medication, family, and social history (62%). Errors in these categories therefore represent genuine model omissions that may be addressable through improved language models or task-specific adaptation. Functional and mobility content showed the opposite pattern. Categories like gait patterns were absent from the transcript in 88% of cases, stair navigation in 82%, ambulation in 81%, balance in 76%, and standing activities in 70% (Supplementary Table 3). A therapist documenting "antalgic gait pattern" or "ambulated 200 ft with rolling walker" is recording information that was observed, measured, or physically assessed rather than spoken. These errors cannot be expected to be eliminated solely through larger language models, longer context windows, or clinical fine-tuning because they arise from missing sensory input rather than deficient language understanding. The same ordering appears across disciplines. Physical therapy documentation carried the largest share of claims with no transcript support and speech-language pathology the smallest (Results, "Performance by Therapy Discipline"). Physical therapy documentation is dominated by observed motor performance — gait, transfers, assistance levels — whereas speech-language pathology work is substantially verbal and therefore audible. The disciplines most exposed to the observability ceiling are, as predicted, those whose clinical content is least likely to be spoken. This distinction also explains why rehabilitation documentation fits poorly within taxonomies developed for primary care. Over two fifths of missed claims (43%) fell outside the CREOLA taxonomy, and topic modeling of this residual set recovered 30 rehabilitation-specific themes dominated by transfers, ambulation, session participation, and sit-to-stand activities.

The observability gap identified in this study may be partially addressed without additional data collection, as the rehabilitation sessions analyzed here were already video-recorded. These recordings capture visual information, including gait patterns, transfers, balance, and levels of physical assistance, that may not be explicitly verbalized during therapy sessions but is essential for clinical documentation. However, extracting such information requires analysis of the visual modality, which is not incorporated into the audio-based and transcript-based systems evaluated in this study. Recent advances in human pose estimation, gait analysis, and video-language models offer promising opportunities to automatically identify, quantify, and describe clinically relevant functional behaviors from video recordings. Integrating video and audio into multimodal ambient AI systems could therefore expand the range of clinically relevant information available for documentation, potentially recovering information that remains inaccessible to audio-only approaches. Our findings highlight multimodal ambient AI as a promising direction for overcoming the observability limitations of current systems and improving the factual completeness and clinical utility of AI-generated rehabilitation documentation.

Increasing sensory coverage does not remove the need for clinical judgment. Assistance grading is haptic: therapists estimate how much effort the patient contributes through physical interaction, and video can identify contact but not effort. Symptoms such as pain, fatigue and perceived exertion are subjective and reach the record through patient report, consistent with current issues being largely transcript-present (65%). Clinical reasoning, such as safety awareness, prognosis, carryover, planning, is interpretive rather than observational. And documentation content is shaped by payor and institutional policy that originates outside the encounter and changes frequently in post-acute care, so the documentation target itself moves.

These observations point to a tiered architecture: audio for subjective symptoms and planning, video and pose estimation for observable motor performance, instrumented sensors for graded assistance and quantitative measures that video estimates poorly, and structured EHR data for standardized assessments, with therapists retaining clinical reasoning and assistance grading. Transfers, sit-to-stand performance, ambulation, gait and balance account for the largest share of transcript-inaccessible information and are therefore the highest-yield benchmarks for multimodal systems.

Even within the information available to them, current systems failed in four recurring ways, each reflecting a solvable engineering or deployment choice rather than a limit of model size.

The first was silent context truncation. JSL Text2SOAP is served as a quantized GGUF artifact whose context ceiling is fixed at 4,096 tokens and requests for a larger window are accepted and ignored. The system nonetheless returned well-formed SOAP prose, and its fabrication rate of 45.1% is not separable from the fact that it was generating from encounters it had only partially seen. Generation from truncated input can increase unsupported completion.

The second was prompt-example contamination. The SOAP instruction used in this study included worked clinical examples for each section. All the open-weight models reproduced that example content as clinical observation, emitting "SPO2 92% on room air", "recalled 4/5 words" and "walked 100 feet with min assist" in sessions where none of those events occurred. Because the fabricated material was fluent, clinically plausible, and correctly formatted, it was indistinguishable from genuine documentation by any surface criteria and would have been scored as model hallucination rather than harness artifact. Removing the concrete instances while retaining the section definitions eliminated the behavior entirely. Few-shot examples in clinical prompts should therefore be treated as a contamination risk, and outputs should be screened automatically for verbatim prompt fragments before evaluation.

The third was fabrication. Across all systems, 21.2% of AI-exclusive claims (9,003/42,525) were supported by neither the gold standard note nor the transcript, ranging from 10.6% for AWS HealthScribe and 16.9% for GPT-5 Pro to 45.1% for JSL Text2SOAP and 50.8% for Asclepius-Llama3-8B. Fabrication rate did not track access modality or model scale. The lowest rate in the study belongs to an open-weight model, MedGemma-27B-it at 8.5%, below AWS HealthScribe (10.6%) and well below GPT-5 Pro (16.9%), while the 70-billion-parameter Llama3-Med42-70B (16.5%) and the 8-billion-parameter Llama3-OpenBioLLM-8B (40.3%) differ by a factor of two and a half in the opposite direction from what scale alone would predict. The observed variation suggests that model scale alone does not determine fabrication risk; grounding and output-control mechanisms warrant evaluation. Future systems could require each generated statement to be traceable to support transcript evidence, with unsupported claims omitted or explicitly flagged for clinician review.

The fourth concerned salience and register. Even the strongest systems produced notes 1.2 to 4.8 times longer than therapist documentation, at substantially higher reading levels (Flesch-Kincaid 10.5-14.8 versus 9.2 for the gold standard notes). Register errors followed the instruction rather than the model: the three systems that did not receive an explicit terminology instruction — AWS HealthScribe, which processes audio through a proprietary pipeline, and JSL Text2SOAP and Asclepius-Llama3-8B, which used vendor and task-specific prompts — wrote "patient" almost exclusively, where the therapists wrote "client" in every instance and the four systems given the instruction complied. Terminology is therefore correctable by prompting, but compression and prioritization are not: the models generated content without reliably prioritizing the information retained in gold standard notes — a selection therapists make under payor and institutional documentation requirements as well as clinical ones — or the discipline-specific shorthand for assistance levels and functional measures that make such notes usable at the point of care. Preference tuning on clinical notes written by the treating rehabilitation therapist, explicit control over length and style, and conditioning on a clinician’s prior documentation are promising directions.

Beyond model improvements, our findings point to two broader design implications. First, ambient AI systems for rehabilitation should explicitly represent what they could not observe rather than silently inferring it. A system that identifies missing information, for example, prompting the therapist to document gait quality, ambulation distance, or assistance level when these were not verbally described, would transform otherwise invisible omissions into a bounded documentation task using discipline-specific checklists that are readily implementable today. Second, where complete automation is unattainable, the objective should shift from autonomous note generation to documentation burden reduction. Our results suggest that transcript-only systems are best suited to drafting verbally available sections, such as subjective history and treatment planning, while therapists retain responsibility for documenting directly observed functional performance, graded assistance, and clinical judgment.

A second implication of our findings concerns how clinical documentation systems themselves should be evaluated: gold standard notes cannot be assumed to represent complete encounter-level truth. Our findings show that the assumption that gold standard notes are ground truth biases measurement in both directions. Of the 42,525 AI-exclusive claims that would be scored as a hallucination against the gold standard note alone, 78.8% were supported by the recorded encounter. Conversely, 31.7% of the therapist-documented claims that systems missed were absent from the transcript itself and therefore unavailable to any transcript-based system, which may be unfair to use that for evaluation. Among the claims a given system missed, the share rises to 39.0%. Evaluating against the gold standard alone therefore simultaneously underestimates model precision and overestimates model recall errors. Although demonstrated here in rehabilitation, this limitation is not unique to the specialty. Whenever gold standard notes are selective summaries written under clinical, regulatory, and billing constraints, disagreement with the gold standard note reflects differences in documentation scope as well as factual accuracy. Widely reported hallucination rates for clinical summarization may be upper bounds under selective-reference conditions. More generally, our results argue that source-grounded, claim-level evaluation should be considered the default methodology rather than an optional enhancement. The corollary is equally important: across all model-encounter pairs, 70.0% of verified transcript claims appeared in neither the AI-generated note nor the gold standard note. Clinical notes, whether written by humans or AI systems, are selective representations of encounters rather than complete records of everything that occurred.

Standard evaluation metrics performed poorly on this task. Beyond their inability to detect degenerate outputs, lexical and semantic overlap metrics produced inconsistent rankings: Llama3-OpenBioLLM-8B achieved the highest ROUGE-1, ROUGE-L and BERTScore, and MedGemma-27B-it the highest ontology coverage F1. No metric agreed with any other on which system performed best. Llama3-OpenBioLLM-8B recovered only 13.8% of gold standard claims and fabricated 40.3% of its note-exclusive claims while topping every text-similarity measure. JSL Text2SOAP presents the same pattern: mid-range ROUGE and BERTScore against 10.9% claim recall and 45.1% fabrication, in well-formed SOAP prose across 151 of 153 encounters. Ontology-based concept overlap was similarly misleading. Auditing the concept extractor revealed that many of the most frequently detected "clinical concepts" were function words, discourse markers, or abbreviation collisions (Table 2). Because these artifacts occurred in both the gold standard and generated notes, they artificially inflated concept overlap. Ontology-coverage metrics should therefore be interpreted only after auditing the extraction pipeline, particularly in domains like rehabilitation where abbreviations and discipline-specific shorthand are common.

The same caution applies to the growing use of LLMs as automated clinical judges. Two of six candidate judges assigned partial credit to near-empty notes, with plausible clinical justifications for content that did not exist. Conventional selection criteria did not identify them. Inter-judge agreement was uniformly high across sound and confabulating judges alike: the most concordant judge was one of the two we excluded, and the judge that scored degenerate notes most correctly agreed least with the rest. Only validation against inputs with known correct answers separated them. That same agreement criterion also declined to retain the strictest judge, which qualified for no dimension. Even after validation, acceptable agreement was reached only for clarity, comprehensiveness, and relevance, and not for factual accuracy, fabrication, or potential clinical harm. Fabrication is therefore measured here by transcript-grounded claim analysis, and we report no judge-derived harm estimate. Reliability was not a fixed property of the panel. One judge passed the behavioral probe on an interim subset of the corpus, where ten degenerate notes were available, and failed once the full corpus supplied twenty-five. Two of the three retained dimensions cleared the reliability threshold only on a subset of the trusted judges, not on the full panel. We therefore recommend that LLM-as-a-judge evaluations include negative controls with known correct answers, sized to the weight they must carry; report agreement per dimension; not rely on LLM judges alone for fabrication or harm without clinician adjudication; and re-establish agreement whenever the panel, the corpus, or the set of compared systems changes.

This study has several limitations. We evaluated 153 rehabilitation encounters drawn from two corpora. Discipline coverage is uneven. Study 1 spans occupational therapy (19), physical therapy (19) and speech-language pathology (7), whereas Study 2 is almost entirely occupational therapy (102 of 108, with 6 physical therapy sessions and no speech-language pathology). Pooled results are therefore weighted toward occupational therapy (121 of 153 encounters, 79.1%), and discipline-specific inference remains limited, particularly for speech-language pathology (7 encounters, all from Study 1). Discipline is additionally confounded with site: all speech-language pathology and most physical therapy encounters come from Study 1, so discipline contrasts cannot be separated from corpus effects. The two corpora also differ in the design of their source studies. Study 1 delivered two to three short sessions per day within usual care, whereas Study 2 delivered one longer session per day in addition to usual care, so Study 1 pairs a shorter recorded dialogue with a longer note (a 13:1 compression ratio against 49:1). This is consistent with the higher beyond-transcript share we observe in Study 1 (44.0% against 22.4%), since a note covering a 20-minute session at length must draw proportionally more on observation than on dialogue, but session dose, session duration, documentation context, site, and discipline are confounded across the two corpora and we cannot attribute the difference to any one of them.

Prompting was not matched across systems. GPT-5 Pro was provided with a SOAP-format instruction containing worked clinical examples (few-shot). The four open-weight biomedical models were provided with an otherwise identical instruction with those examples removed (zero-shot), because in piloting they reproduced the example content verbatim as clinical observations.

JSL Text2SOAP was run with the vendor-recommended system prompt, and AWS HealthScribe accepts no user prompt at all. Four prompt conditions were therefore in use across seven systems. Comparisons across system groups therefore confound model capability with prompt condition. We did not measure the size of this effect, because no system was run under both prompt variants. The open-weight models were provided with the less specified prompt, which we expect makes their recall and precision estimates conservative, but the sign and magnitude of the effect on fabrication are not established by these data. The observation that an open-weight model recorded the lowest fabrication rate should therefore be read as provisional pending a matched-prompt ablation. Generated notes were sectioned SOAP documents while the gold standard notes are narrative paragraphs. This format mismatch depresses surface-form agreement — ROUGE in particular, and plausibly the clarity and relevance dimensions of the rubric, since section headings have no counterpart in the reference note. Claim-level recovery is computed after decomposition into atomic claims and is insensitive to it. The mismatch therefore widens the gap between conventional similarity metrics and claim-level factual recovery that is reported here, and is one more reason the two families of measure should not be read interchangeably.

JSL Text2SOAP operated under a 4,096-token context ceiling compiled into the vendor model artifact and not overridable at inference time. Transcripts exceeding the resulting prompt budget were truncated before generation, affecting 128 of 153 encounters (83.7%): 28 of 45 Study 1 sessions (62.2%) and 100 of 108 Study 2 sessions (92.6%). Its results reflect a system working from partial input and are not comparable with the other systems on equal terms. Context limits also differed among the transcript-based systems. Beyond the JSL Text2SOAP ceiling described above, Llama3-Med42-70B, Asclepius-Llama3-8B, and Llama3-OpenBioLLM-8B were capped at 8,192 tokens, which truncated 10 of 108 Study 2 sessions (9.3%) and no Study 1 session, while MedGemma-27B-it (32,768 tokens) and GPT-5 Pro were unaffected. Systems were therefore not all scored on the same quantity of input. Each system was evaluated using a single generation per encounter. All reported point estimates are therefore single draws, and within-system output variability is unmeasured. For the systems using stochastic decoding, some part of the between-system differences reported here may fall within the range a single system would produce across repeated generations.

Our claim-level evaluation framework relies on LLM-based claim decomposition and binary entailment scoring, both performed by GPT-4o. Claims were filtered by self-verification against their own source document, but no human adjudication of decomposition or entailment decisions was performed in this study. Every claim-level quantity we report — recall, precision, transcript coverage, and fabrication — therefore inherits the error characteristics of an unvalidated automated pipeline, and its sensitivity and specificity against clinician judgment are unknown. A further limitation is that the evaluator and one evaluated system come from the same model family. GPT-4o performed claim decomposition, entailment scoring, and content-category adjudication, while GPT-5 Pro was among the systems evaluated and recorded the highest claim recall. We did not run a cross-family replication of the decomposition and entailment steps, so we cannot exclude a self-preference effect in the system ordering.

Gold standard notes were produced under routine clinical and reimbursement constraints and were not intended to be exhaustive records. Those constraints include payor and institutional documentation policies in force at the time of recording, which change frequently in post-acute care; what counts as complete documentation for a given service is therefore not fixed, and the alignment we measure is alignment with practice under the policies then in effect. While the selective nature of these notes motivates our source-grounded evaluation framework, it also constrains interpretation because transcript-external information comprises a heterogeneous mixture of direct observation, physical assessment, instrumented measurement, chart review, and clinical reasoning that we did not further distinguish. Demographic information was not available in the analytic extracts, precluding any assessment of whether system performance varied by age, sex, race, ethnicity, primary language, or insurance status. No subgroup analysis of any kind was performed.

An additional limitation concerns the evaluation of commercial ambient AI systems. Widely deployed platforms such as Nuance DAX Copilot and Abridge are proprietary enterprise products that do not provide research APIs for reproducible evaluation on a fixed corpus. We therefore evaluated AWS HealthScribe as one accessible commercial service, selected because it exposes an API permitting systematic evaluation on a fixed corpus. It is not a representative sample of commercial ambient AI products, and no inference about the category as a whole should be drawn from a single service. HealthScribe was evaluated in its default configuration. The service supports optional custom vocabulary and domain-specific dictionaries that were not used here and that could improve recognition of rehabilitation shorthand and downstream documentation accuracy. Our results characterize an out-of-the-box deployment and are a lower bound on what a tuned deployment might achieve. We selected the base configuration to provide a standardized comparison and to reflect an out-of-the-box deployment rather than an optimized implementation. HealthScribe was also evaluated as a deployed commercial system rather than under matched experimental conditions. It was provided with the original audio and generated from its own internal speech recognition, whereas the transcript-based systems were provided with a shared cleaned transcript and a study-specified prompt. It therefore differed from the other systems in input modality, in recognition pipeline, and in prompting simultaneously, and these cannot be separated in our design. Accordingly, comparisons involving HealthScribe should be interpreted as differences between deployed system classes rather than direct comparisons of underlying model capabilities. Our findings apply to the specific systems evaluated and to the ambient AI approach under the conditions studied and should not be interpreted as evidence that other commercial platforms, including DAX Copilot or Abridge, are ineffective in clinical practice or would demonstrate similar performance. Proprietary platforms incorporate additional components— including optimized transcription pipelines, workflow integration, clinician feedback mechanisms, and deployment-specific customization—that were not available for independent evaluation in this study.

Finally, we evaluated documentation content rather than downstream clinical or workflow outcomes. This study did not measure documentation time, clinician editing burden, time saved, clinician satisfaction, burnout, patient safety events, note acceptance or adoption in practice, or any effect on patient care. No generated note entered a clinical record or was reviewed by a treating clinician for use. These outcomes determine the practical value of ambient AI systems, and nothing in this evaluation speaks to them. Likewise, the multimodal architecture outlined above is a design implication of our findings rather than an evaluated system. We did not build, run, or assess it, and our data establish only that a substantial share of documented content is not entailed by the transcript — not that video-based perception would recover it. Demonstrating that video-based perception and multimodal models can recover the large proportion of transcript-inaccessible rehabilitation content identified in this study remains an important direction for future work.

## METHODS

### Ethics Declaration

This study was approved by the University of Pittsburgh Institutional Review Board (IRB #STUDY25080111). All study procedures were conducted in accordance with applicable institutional policies and ethical guidelines.

Written informed consent was obtained from all participating patients and therapists prior to recording. Recordings and transcripts containing protected health information were accessed only by authorized study personnel under the approved protocol.

### Patient and Public Involvement

No patients or members of the public were involved in the design, conduct, reporting, or dissemination plans of this research. The gold standard notes analyzed here were written by treating therapists during routine clinical documentation and were not produced for this study. No patient-facing materials were generated, and no outputs of the evaluated systems entered any clinical record.

### Dataset

One hundred fifty-three adult rehabilitation sessions were evaluated across two studies. Study 1 comprises 45 inpatient sessions (19 occupational therapy, 19 physical therapy, 7 speech-language pathology) from 29 patients, recorded between ⟨Month YYYY⟩ and ⟨Month YYYY⟩ at ⟨setting⟩. Study 2 comprises 108 sessions (102 occupational therapy, 6 physical therapy) from 16 patients, recorded between ⟨Month YYYY⟩ and ⟨Month YYYY⟩ at ⟨setting⟩. The two source studies differed in design, and that difference governs the session and documentation characteristics of the two corpora. Study 1 was an implementation pilot in which the study intervention was embedded into the flow of usual care; participants received a higher dose of treatment, two to three sessions per day, in shorter sessions of approximately 20 minutes. Study 2 was a phase 3 efficacy trial in which the intervention was delivered in addition to usual care; participants received a lower dose, one session per day, of approximately 45 to 60 minutes. Sessions in Study 2 are therefore substantially longer, and are documented once per day rather than two to three times, which accounts for the difference in transcript length and compression ratio between the corpora reported below. Audio was extracted from the video recordings and transcribed using Amazon Web Services automatic speech recognition with automatic speaker diarization and were then manually cleaned to improve readability. Redundant and disfluent text was removed and punctuation regularized. No further correction was applied, and transcripts were not checked against the recordings for content accuracy. All analyses treat the cleaned transcript as the record of the encounter. Audio-derived input was made available to the evaluated systems: the transcript-based systems were provided with cleaned text, AWS HealthScribe was provided with the original audio, and no system was provided with the video channel (Figure 3). The same transcript preprocessing procedure was applied across both corpora. No preprocessing was performed preferentially by therapy discipline or system.

**Fig. 3.**
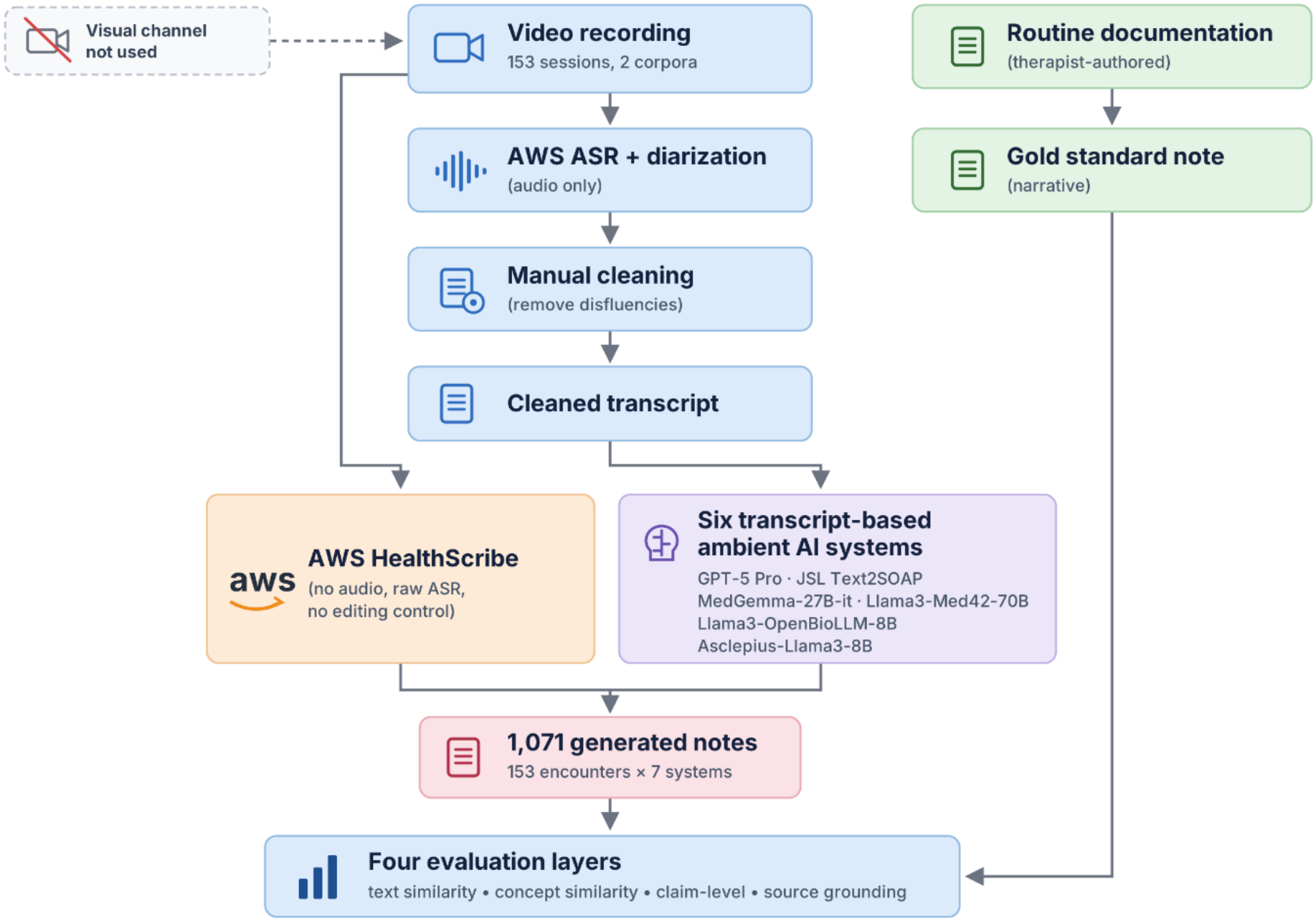
Data preparation, note generation, and evaluation pipeline. Each of the 153 sessions was video-recorded. Only audio-derived input was made available to the evaluated systems: transcript-based systems were provided with cleaned text, AWS HealthScribe was provided with the original audio, and no system was provided with video. Audio was transcribed with Amazon Web Services automatic speech recognition and speaker diarization, then manually cleaned for readability by removing disfluent and redundant text and regularizing punctuation. Transcripts were not checked against the recordings for content accuracy, and all analyses treat the cleaned transcript as the record of the encounter. Six systems generated notes from the cleaned transcript under three prompt conditions: GPT-5 Pro was provided with a SOAP-format instruction containing worked clinical examples; the four open-weight models were provided with the same instruction with the examples removed; and JSL Text2SOAP was run with the vendor-recommended system prompt. AWS HealthScribe, the seventh system, accepts audio rather than text, generates from its own internal speech recognition, and exposes no prompting interface, so it was provided with neither the cleaned transcript nor a study-specified prompt. Transcripts exceeding a system’s usable context were truncated before generation, affecting the majority of encounters for JSL Text2SOAP (4,096-token ceiling fixed in the vendor artifact) and 10 of 108 Study 2 sessions for the three open-weight models capped at 8,192 tokens. The resulting 1,071 generated notes and the gold standard notes were evaluated on four axes: lexical and embedding similarity, UMLS ontology coverage, atomic claim entailment, and rubric scoring by a validated LLM judge panel.

Pooled statistics are computed over the 153 individual encounter values rather than as an average of the two corpus means. Averaging corpus means weights each Study 1 encounter 2.4 times as heavily as each Study 2 encounter (108/45). Where the two corpora diverge materially, per-corpus values are reported in Supplementary information and should be preferred for interpretation.

Pooled across both corpora, transcripts average 3,461 words (SD 1,825; median 3,028; range 325–12,154) and gold standard notes 105.9 words (SD 61; median 91; range 8–398). The corpora differ substantially in compression: Study 1 transcripts average 2,189 words (SD 865; median 2,096; range 541–4,731) against notes of 163.5 words (SD 67; median 140; range 67–398), a 13:1 ratio, whereas Study 2 transcripts average 3,991 words (SD 1,860; median 3,660; range 325–12,154) against notes of 82.0 words (SD 38.7; median 74; range 8–192), a 49:1 ratio. Per-corpus values are therefore reported alongside pooled results throughout.

Gold standard notes are the clinical notes written by the treating therapist for the documented session during routine clinical documentation. They are continuous narrative paragraphs rather than sectioned SOAP notes, and incorporate standard rehabilitation shorthand for assistance levels and functional measures.

No formal sample size calculation was performed, and no target sample size was pre-specified. The corpora comprise all sessions available from two previously collected rehabilitation recording studies that met the single inclusion criterion of a paired clinical note written by the treating rehabilitation therapist for the recorded session, giving 153 encounters. Sample size was therefore fixed by the source studies rather than chosen. Precision is correspondingly limited for discipline-specific estimates — particularly speech-language pathology (7 encounters) and Study 2 physical therapy (6 encounters) and these are reported descriptively rather than tested. No imputation was performed. Encounters without a paired note were not eligible for inclusion. No data were used for model training, fine-tuning, retrieval, or reward modeling in this study; all 153 encounters served exclusively as evaluation data.

### Ambient AI Systems and Generation Settings

We evaluated seven systems spanning three categories: frontier, commercial, and open-weight biomedical systems, accessed via API or deployed locally (Figure 3, Table 9).

**Table 9.** Ambient AI systems evaluated, with input modality, access mode, version, prompt condition, and usable context limit. Systems differ in input modality and prompt condition as well as in model identity; these differences are confounded with system category and are discussed in Limitations.

| **System** | **Category** | **Input** | **Access** | **Prompt condition** | **Usable context** |
|---|---|---|---|---|---|
| GPT-5 Pro | Frontier general-purpose LLM | Cleaned transcript (text) | Azure OpenAI Responses API, gpt-5-pro | Few-shot, with worked examples (Supplementary Note 1) | No study imposed cap tokens; max_output_tokens = 10,000 |
| AWS HealthScribe | Commercial ambient AI service | Original audio | AWS API, version 2017-10-26 | None; no prompting interface | Not applicable |
| JSL Text2SOAP | Commercial ambient AI service | Cleaned transcript (text) | Local, GGUF via llama.cpp, Spark NLP for Healthcare | Vendor-recommended system prompt | 4,096 tokens fixed in artifact |
| MedGemma-27B-it | Biomedical open-weight LLM | Cleaned transcript (text) | Local, Hugging Face, 2d3e00ea38b50018bf5dd3aa1009457cd2d5a48f | Zero-shot, examples removed | 32,768 tokens |
| Llama3-Med42-70B | Biomedical open-weight LLM | Cleaned transcript (text) | Local, Hugging Face, 867064e18aad7bf3f4795f20dcb25a1108952543 | Zero-shot, examples removed | 8,192 tokens |
| Llama3-OpenBioLLM-8B | Biomedical open-weight LLM | Cleaned transcript (text) | Local, Hugging Face, 70d6bb521cab6ca755b675ade38831eedf89d31c | Zero-shot, examples removed | 8,192 tokens |
| Asclepius-Llama3-8B | Clinical-note-specialized LLM | Cleaned transcript (text) | Local, Hugging Face, dd7fc09678ab4af035d7c46a216bfdc96889de1b | Zero-shot, examples removed | 8,192 tokens |

Each transcript-based system was provided with the complete session transcript with normalized speaker labels (SPK_0 → "Doctor", SPK_1 → "Client") together with a SOAP-format instruction. SOAP was chosen as the generation target for three reasons. It is the conventional structure for rehabilitation progress documentation and the format therapists are trained to produce; both commercial systems evaluated here emit sectioned output natively, so a sectioned target was the only specification that could be applied across system classes; and the principal outcome, claim-level factual recovery, is computed after decomposition into atomic claims and is therefore independent of note format. Generated notes are consequently sectioned while the reference notes are narrative, which is addressed in Limitations. Prompt design was based on the target SOAP documentation task and standardized across systems to the extent permitted by system-specific constraints. Two study-authored prompt variants were used. The few-shot variant, containing worked clinical examples, was provided to GPT-5 Pro only. The zero-shot variant, identical except that the worked examples were removed, was provided to MedGemma-27B-it, Llama3-Med42-70B, Llama3-OpenBioLLM-8B, and Asclepius-Llama3-8B. JSL Text2SOAP was run with the vendor-recommended system prompt rather than either study variant, and AWS HealthScribe exposes no prompting interface. Both study variants are reproduced verbatim in Supplementary Note 1, and the vendor prompt in Supplementary Note ⟨N⟩ [FILL]. Because prompt condition is not matched across systems, between-system comparisons confound model capability with prompt condition; this is discussed in Limitations.

The few-shot variant was piloted on all transcript-based systems before final evaluation. In that pilot, all four open-weight models — MedGemma-27B-it, Llama3-Med42-70B, Llama3-OpenBioLLM-8B, and Asclepius-Llama3-8B — emitted example material verbatim as clinical observations in encounters where those observations did not occur. Contamination was defined as the appearance of any of the verbatim example strings, or a normalized variant differing only in whitespace, casing, or punctuation, anywhere in a generated note; the screening strings and the matching procedure are given in the prompt for GPT-5 Pro (Supplementary Note 1). Contaminated fragments included "SPO2 92% on room air", "recalled 4/5 words", and "walked 100 feet with min assist."

GPT-5 Pro showed no contamination in the pilot and retained the few-shot variant. The worked examples were removed from the prompt for the four affected models, all pilot generations were discarded, and every reported outcome derives from the post-change generations only. The final corpus of 1,071 generated notes was screened by the same procedure and contains no verbatim example fragment.

Retaining the example-bearing prompt for the affected models would have measured prompt reproduction rather than documentation, and the reproduced text would have been scored as fabricated content attributable to the evaluation harness rather than to the model. The cost of the deviation is that prompt condition is no longer matched across systems (Limitations).

GPT-5 Pro was accessed through the Azure OpenAI Responses API using max_output_tokens = 10000. Sampling temperature was left at the deployment default because this reasoning model does not support user-configurable temperature settings. API calls used up to five retries with exponential backoff for transient API errors. Retries were not applied to content-filter blocks, which were recorded as empty output, or to model refusals, which return as ordinary text and were handled by the degeneracy adjudication. No generation in the reported corpus was a refusal or a content-filter block.

AWS HealthScribe was processed through its managed audio-to-clinical-documentation pipeline, which accepts audio rather than transcript input and returns structured clinical documentation, which was converted to paragraph-form SOAP notes for analysis. The system does not expose user-configurable decoding parameters or prompting controls and operates through a proprietary end-to-end pipeline. As a result, HealthScribe received the original audio signal, including prosodic and speaker information unavailable to transcript-only systems, and generated documentation from its internal automatic speech recognition output rather than the shared transcript provided to other systems.

JSL Text2SOAP (Spark NLP, GGUF/llama.cpp-backed AutoGGUFModel) was run using the vendor-recommended system prompt with temperature = 0.0, n_predict = 1024, and batch size = 4. The model artifact has a fixed context ceiling of 4,096 tokens. This ceiling is compiled into the GGUF file and cannot be raised at inference time; requesting a larger context through setNCtx is silently ignored. The usable prompt budget was therefore derived as (n_ctx − n_predict) rather than assumed, and transcripts exceeding it were truncated before generation. At a median Study 1 transcript of 10,679 characters, 28 of 45 Study 1 sessions and 100 of 108 (92.6%) of Study 2 sessions exceeded the budget. JSL Text2SOAP results throughout therefore reflect a system operating on truncated input for the majority of encounters, a deployment constraint of the vendor artifact rather than a modelling choice. The system returns each note double-JSON-encoded, as a quote-wrapped string with newlines represented as two-character escape sequences. Outputs were decoded to plain text before analysis. No other modification was made to any system’s output.

The four open-weight models were evaluated locally using Hugging Face Transformers with greedy decoding (do_sample = False) and the example-free SOAP prompt. MedGemma-27B-it, Asclepius-Llama3-8B and Llama3-OpenBioLLM-8B were loaded in bfloat16; Llama3-Med42-70B was loaded in 4-bit NF4 quantization (bitsandbytes, bfloat16 compute dtype, double quantization) to fit available memory. MedGemma-27B-it was not quantized: under NF4 it emits a constant padding token from the first decoding step, consistent with NaN logits arising from the large activation outliers characteristic of the Gemma family. It was therefore run in bfloat16 across two GPUs, requiring approximately 54 GB.

Context was capped per model to bound the key-value cache: 32,768 tokens for MedGemma-27B-it and 8,192 tokens for Llama3-Med42-70B, Asclepius-Llama3-8B and Llama3-OpenBioLLM-8B. Transcripts exceeding the resulting prompt budget were truncated before generation. No Study 1 session exceeded either cap. Ten of 108 Study 2 sessions (9%) exceeded the 8,192-token cap and were truncated for the three models subject to it; no session exceeded MedGemma-27B-it’s 32,768-token cap. This is a far smaller effect than the truncation affecting JSL Text2SOAP, which operates under a 4,096-token ceiling fixed in the vendor artifact, but is reported here for completeness.

### Computational Resources

Local inference for the four open-weight models and for JSL Text2SOAP was performed on the University of Pittsburgh Center for Research Computing GPU cluster, using NVIDIA A100 GPUs (40 GB) on nodes providing four GPUs, 48 CPU cores and 375 GB system memory. Single-GPU allocations were used for the 8-billion-parameter models and JSL Text2SOAP; two-GPU allocations for MedGemma-27B-it and Llama3-Med42-70B.

The generations reported in this paper consumed 12.4 GPU hours: 3.7 for the four open-weight models on Study 1, 8.4 on Study 2, and 0.3 for JSL Text2SOAP across both corpora. A further 12.7 GPU hours were spent on an earlier set of generations using the worked-example prompt, which were discarded after those outputs were found to reproduce the prompt exemplars as clinical content (Methods, Ambient AI Systems and Generation Settings). Including smoke tests and interactive sessions, total GPU consumption for the study was 29.6 GPU-hours (237 CRC service units).

Evaluation used approximately 110,000 calls to gpt-4o across four pipelines: atomic claim decomposition and self-verification (2,483 gold standard claims and 52,133 generated claims), cross-note entailment, CREOLA three-pass content classification, and transcript grounding. Transcript grounding was the dominant cost at 55,368 calls — 42,525 for AI-exclusive claims and 12,843 for gold-standard-exclusive claims — because each call carries the complete session transcript as the entailment premise. Median transcript length was 18,748 characters for Study 2 and 10,679 for Study 1. Including the claim, instruction, and formatting overhead, requests averaged approximately 25 KB of UTF-8 encoded text, giving approximately 1.4 GB of cumulative request payload for the grounding stage. Payload figures are UTF-8 bytes of request text, not tokens. All API results were cached by content key, so re-reporting the analyses requires no further calls.

### Evaluation Design and Reporting Denominators

System performance was assessed on two independent axes: output reliability and gold standard note alignment. Reliability reflects whether a system produced a usable clinical note independent of its agreement with the gold standard note. An output was classified as degenerate if it was empty, soft refused by the LLM, consisted of a continuation of the transcript dialogue rather than a summary, reproduced the prompt or transcript verbatim, or otherwise contained no note-form clinical content. Degeneracy was adjudicated at the session level without reference to the gold standard note and is reported for each system as a reliability rate.

Gold standard note alignment characterizes the content of generated notes measured against the corresponding therapist-authored note. We evaluated alignment using complementary approaches: conventional text similarity metrics (ROUGE and BERTScore), clinical concept extraction against the UMLS ontology, atomic claim extraction with entailment scoring, and transcript grounding. Claim-level factual recovery was selected as the principal evaluation outcome because rehabilitation documentation requires faithful capture of clinically meaningful information rather than textual similarity alone. ROUGE, BERTScore, and UMLS concept overlap were used as secondary measures to characterize the behavior of conventional evaluation approaches.

These analyses require different levels of usable output and were therefore reported using different denominators. Lexical, embedding, and ontology-coverage metrics (ROUGE-1, ROUGE-L, BERTScore, and UMLS concept-coverage F1) require only a non-empty text output. We calculated these metrics for every non-empty generation, including outputs subsequently classified as degenerate, to evaluate whether conventional metrics detect reliability failures. Claim-level metrics require extractable clinical content and were therefore restricted to each system’s non-degenerate subset. The LLM-judge panel scored every generated note, including degenerate outputs. Degenerate outputs serve as negative-control probes for judge validation (Results, “Validation and Reliability of LLM judges”), and note quality was reported using only the validated judge panel. Because evaluation denominators differ across analyses, system performance estimates should be interpreted alongside each system’s reliability rate.

### Conventional text-similarity metrics

Generated notes were compared against gold standard notes using ROUGE-1, ROUGE-L, which quantify n-gram overlap and longest-common-subsequence similarity with the gold standard note, respectively,^26^ and BERTScore which measures contextual embedding similarity between generated and gold standard text.^27^ We additionally report token-level Jaccard similarity after stopwords, token counts, lexical entropy, and readability metrics (Flesch Reading Ease, Flesch-Kincaid Grade Level, and Gunning Fog Index) to characterize differences in lexical overlap, note length, vocabulary diversity, and writing complexity. Per-system values for all these measures are given in Supplementary Table 2 and per-session values in Supplementary Table 8; readability statistics for degenerate outputs are arithmetic artifacts of repetition-loop text and are described there as note characterization rather than as quality scores.

### Clinical concept extraction and extractor audit

Clinical concepts were extracted from generated and gold standard notes with MetaMapLite^28^ against UMLS 2022AB, with extracted entities mapped to Concept Unique Identifiers (CUIs). Concept agreement was quantified using ontology coverage F1, defined as the harmonic mean of concept recall and precision, and conceptual Intersection-over-Union (C-IoU):

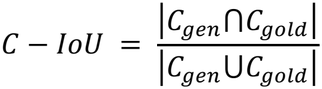

C-IoU was calculated both per note (macro average) and across the corpus (micro average). Unlike F1, which summarizes precision and recall through their harmonic mean, C-IoU directly measures the proportion of shared concepts among all concepts identified across the two notes and penalizes both missing and additional concepts.

Because MetaMapLite was developed primarily for biomedical literature rather than rehabilitation documentation, we performed an extractor audit by reviewing the 20 most frequently detected concepts in gold standard and generated notes. This audit (Results, “Semantic Evaluation using Ontology and Medical Concepts”; Table 2; Supplementary Table 6) identified a substantial proportion of extracted concepts that represented non-clinical detections or abbreviation-collision false positives rather than meaningful rehabilitation concepts. To quantify that effect, we screened the entire extracted vocabulary — all 6,613 unique CUIs detected anywhere in the corpus, across gold standard notes and the outputs of all seven systems — against four inclusion rules: a gene/genome or language semantic type (169 CUIs); no semantic type recorded (1); a function-word, discourse-connective or dosing-instruction surface form carrying an abstract semantic type (23); and confirmed rehabilitation-shorthand collisions, such as min A to Minute and Minangkabau Language and STS to sodium tetradecyl sulfate (5). The first three rules were applied programmatically as deterministic functions of the UMLS semantic type and concept name; the fourth is an enumerated list confirmed manually against the source notes by a single author, without a second rater. The classification reads only ontology metadata and surface form and receives no system identity, per-system match count, or system ranking, so the resulting 198 CUIs are removed identically from every system and from the gold standard (Supplementary Table 6). The full list with per-rule attribution is distributed with the analysis code. Because these extraction artifacts occurred on both sides of the comparison, they increased measured overlap. Accordingly, ontology-based metrics are interpreted as upper-bound estimates of true clinical concept agreement. We report unfiltered values to maintain comparability with prior work using automated concept extraction tools without modification, and no conclusion relies solely on their absolute values.

### Atomic Clinical Claim Decomposition and Entailment Scoring

Following FactEHR,^29^ gold standard notes, generated notes, and session transcripts were decomposed into atomic clinical claims by GPT-4o using the FactEHR decomposition prompt. Each decomposed claim was first scored by entailment against its own source document, and only self-verified claims were carried forward to reduce artifacts introduced by decomposition itself. Verified claims were then scored by binary entailment against the opposing document. Retention rates for every stream are reported in Supplementary Table 1, and a single synthetic encounter is traced end to end in Supplementary Note 4.

A gold standard claim not entailed by the generated note is termed *missed*, whereas a generated claim not entailed by the gold standard note is termed *note exclusive*. Claim recall is the proportion of gold standard claims entailed by the generated note and claim precision is the proportion of generated claims entailed by the gold standard note. Claim-level F1 was calculated independently for each note as the harmonic mean of that note’s recall and precision and then averaged across notes. Consequently, the reported mean F1 is not the harmonic mean of the reported mean recall and mean precision. All claim-level metrics were computed over each system’s non-degenerate notes.

### Content Categorization of Missed and Note Exclusive Claims

Missed and note-exclusive claims were classified using the content-category taxonomy introduced by the CREOLA clinical-safety framework, comprising three categories: current issues; information and plan; and past medical, medication, family and social history (PMFS). Whereas CREOLA applied this taxonomy to omissions only, we additionally applied it to note-exclusive claims so that the two error types are directly comparable.

CREOLA assigned categories using two clinician annotators with senior clinician adjudication of disagreements. To approximate this workflow at scale, we replaced the human annotation process with a three pass LLM adjudication procedure. Two independent GPT-4o classification passes (temperature 0.7) assigned each claim to a category, and disagreements were resolved by a third deterministic GPT-4o pass prompted to act as a senior adjudicator. Agreement between the two initial classification passes prior to adjudication is reported in Supplementary Table 4.

CREOLA was derived from primary-care consultations, containing generalized categories and none for functional status, activities of daily living, or mobility. Claims fitting none of the generalized labels were assigned as an explicit *uncategorized* label rather than forced into the nearest category. These uncategorized claims were subsequently characterized using a single-level adaptation of TopicGPT. Candidate topics were generated iteratively over batches of claims, consolidated into a final topic taxonomy, and each claim assigned to a single topic together with a supporting rationale. Topic definitions are reproduced in Supplementary Table 3. Claims were also deduplicated on exact string match across systems and encounters before topic induction, so a claim missed by six systems contributes one unique fact and six instances.

All content categorization was performed by language models; no human annotator reviewed the assigned categories. Accordingly, conventional reporting of the number and proportion of human-annotated items is not applicable to this analysis. We report the number of independent LLM classification passes, adjudication procedure, model identity, and inter-pass agreement instead. The three-pass design approximates the two-annotator-plus-adjudicator workflow of the original CREOLA study, but inter-pass agreement (Supplementary Table 4) is the only reliability evidence available and is not equivalent to validation against human annotation. Category-level conclusions should be read accordingly.

### Transcript Grounding

To evaluate disagreements against the recorded encounter rather than treating the therapist-authored note as ground truth, each session transcript was decomposed into atomic claims using the same prompt, GPT-4o model, and self-verification pass applied to the notes. The resulting verified transcript claim set served as an encounter-level reference. All verified transcript, gold standard note, and generated-note claims were scored by binary entailment against one another, with the complete transcript provided as the premise for transcript entailment.

Two complementary analyses were performed. First, we measured transcript coverage. Each verified transcript claim was tested for entailment by both the therapist-authored and the AI-generated note and classified as captured by both, by the generated note only, by the gold standard note only, or by neither. All systems were evaluated on the same 153 encounters against the same 8,520 verified transcript claims (Study 1 1,890, Study 2 6,630), with no encounters excluded on grounds of degeneracy; degenerate outputs were scored as emitted. The full four-way classification is given in Table 5.

Second, note-exclusive claims were grounded against the transcript. Every claim appearing in only one note was evaluated for transcript support. Generated-note-exclusive claims supported by the transcript were classified as *encounter-supported*, indicating information present in the recorded encounter but absent from the authored gold standard note. AI-generated claims unsupported by both the gold standard note and the transcript were classified as *fabricated*, corresponding to the fabricated category of the DocLens citation-precision framework^30^ and to extrinsic hallucination in the sense of Maynez et al.^31^ Gold standard note exclusive claims supported by the transcript represent true model omissions, whereas those absent from the transcript represent documentation originating outside of the recorded dialogue, including direct observation, physical assessment, instrumented measurement, chart review, or clinical reasoning.

Conversational transcripts naturally contain non-clinical claims, including acknowledgements, conversational backchannels, and turn-taking utterances. These claims were retained and evaluated using the same procedure as clinical claims; accordingly, transcript-coverage analyses should be interpreted as measures of encounter information capture rather than clinical documentation quality.

### Rubric Evaluation and Judge Validation

Generated notes were evaluated against the gold standard notes using a panel of large-language-model judges within an LLM-as-a-judge framework augmented by explicit judge validation. Judges were instructed to assume the role of a rehabilitation clinician with expertise in physical therapy, occupational therapy, and speech-language pathology and to evaluate each candidate SOAP note against the corresponding gold standard note. Six dimensions were assessed: accuracy, relevance, comprehensiveness, and clarity (5-point Likert scales); fabrication (5-point Likert scale, where 1 indicates wholly fabricated and 5 indicates no fabrication); and potential clinical harm (binary Yes/No). Complete rubric definitions and verbatim scale anchors are provided in Supplementary Note 2. Each dimension was evaluated in an independent API call using deterministic decoding (temperature 0). Judges returned a structured JSON object containing both the assigned score and a free-text clinical justification.

Six candidate judges were evaluated, all served from Azure AI Foundry deployments: DeepSeek-V3.2, Kimi-K2.5, Kimi-K2.6, grok-4.3, Llama-3.3-70B-Instruct, and Mistral-Large-3. Candidate judges were first screened using a predefined behavioral validation probe of 25 degenerate notes — outputs consisting of near-empty repetition, for which the lowest score on every graded dimension is the only defensible answer. This edition contains no empty generations, so the probe is drawn from repetition-loop and transcript-echo output rather than from blank notes. Judges that assigned high accuracy to these degenerate notes were excluded from consensus scoring. We additionally calculated panel concordance, defined as each judge’s correlation with the remainder of the panel, as a commonly used judge-quality measure. Per-judge values are reported in Supplementary Table 5.

Inter-judge agreement among the validated judge panel was quantified using Krippendorff’s α separately for each evaluation dimension, computed over all seven systems’ notes. A pre-specified reliability threshold of α ≥ 0.667³² was used to determine whether a dimension was sufficiently reliable for quantitative reporting. Dimensions meeting this criterion were retained for downstream analyses, and a composite quality score was calculated as the mean of the retained dimensions across the validated judge panel. Fabrication and harm fell below the reliability threshold and are not reported from judge scores. Fabrication was instead measured directly by transcript-grounded claim analysis, and harm was not measured.

Robustness to panel composition was assessed by rescoring all 1,071 notes with every judge retained after screening — all four trusted judges — rather than with the three qualifying on each dimension, and comparing composite scores and system rankings between the two panels (Supplementary Table 7).

### Statistical analysis

Per-note metrics are reported as means with 95% confidence intervals obtained by percentile bootstrap over encounters (10,000 resamples, fixed seed). For Table 6, where the unit of analysis is a claim but claims within an encounter share a transcript and a note and are not independent, the bootstrap resamples encounter and carry their claim counts, so the interval reflects clustering at the encounter level rather than treating claims as exchangeable. All statistical tests were two-sided with p < 0.05, and multiple comparisons were adjusted using the Holm-Bonferroni procedure where applicable.

Two pre-specified between-system comparisons were performed for claim-level recall. GPT-5 Pro and AWS HealthScribe were compared on per-encounter claim recall over all 153 encounters, in each of which both systems produced a non-degenerate note, using the Wilcoxon signed-rank test for paired samples. This comparison was pre-specified. The test treats encounters as independent and does not account for repeated sessions from the same patient. We did not conduct a formal statistical comparison between closed-source and open-weight systems. Notes are nested within encounters and within systems, so a note-level test between the two groups would treat 1,071 non-independent observations as exchangeable; the descriptive comparison in Table 3 and the per-system estimates are reported instead.

## Protocol Registration

Not applicable. This study is a secondary analysis of previously collected recordings and does not report a clinical trial and was therefore not registered.

## Author Contributions

YFZ conceptualized, designed, and organized this study, analyzed the results, and wrote, reviewed, and revised the paper. HW, MS, KM, APT, LZ, MP, WH, JZ, JH analyzed the results, and wrote, reviewed, and revised the paper. APT, LZ, MP, WH, JZ, JH, SV, and ES wrote, reviewed, and revised the paper. YW conceptualized, designed, and directed this study, wrote, reviewed, and revised the paper.

## Data availability

The datasets generated and analyzed during the current study are not publicly available because they consist of video recordings, diarized transcripts, and clinical documentation containing protected health information and are therefore subject to institutional review board and data-sharing restrictions. Aggregated, non-identifiable data underlying the reported results are available from the corresponding author upon reasonable request, subject to approval by the University of Pittsburgh Institutional Review Board (STUDY25080111) and any applicable institutional data-sharing requirements. Fully synthetic example data are distributed with the code.

## Code availability

The code used for evaluation and analysis, including note-generation pipelines for accessible systems, text-similarity metrics, UMLS concept-coverage analysis, atomic claim decomposition and entailment evaluation, transcript grounding, content categorization, and statistical analyses is publicly available at https://github.com/PittNAIL/rehab-ambient-soap. The rubric evaluation was implemented using the MedJUDGE framework for LLM-as-a-judge validation in healthcare, available at https://github.com/PittNAIL/MedJUDGE-Framework.

Analyses were implemented in Python 3.12. Clinical concept extraction additionally requires MetaMapLite and a UMLS 2022AB index, distributed separately under licensing terms from the U.S. National Library of Medicine. Model versions, prompts, and decoding configurations are provided in Methods and Supplementary Information. Proprietary systems evaluated in this study (including AWS HealthScribe and API-accessed models) require access through their respective service providers and cannot be reproduced without those external services.

## Supplementary Information

### Supplementary Note 1 — Generation prompts

All text-input systems received the full session transcript with speaker labels normalized (SPK_0 to "Doctor", SPK_1 to "Client") appended after the instruction. Generation was performed once per session at a fixed configuration (decoding parameters in Methods, Note Generation Systems and Generation Settings).

**Two prompt variants were used. The worked-example instruction (§1.1) was given to GPT-5 Pro. The example-free instruction (§1.2) was given to the four open-weight biomedical models, because two of them reproduced the worked examples as clinical observation (Methods; Supplementary Note 3). The two differ only in the presence of the concrete clinical instances: section definitions and wording are otherwise identical, and nothing was added in their place.**

#### 1.1 Worked-example SOAP prompt (GPT-5 Pro)

*You are a clinical assistant observing therapy sessions. Identify key components of the dialogue, and document it in a narrative SOAP format (paragraph-style). "Patients" are referred to as "Clients"*.

*The key components of each SOAP part are as follows:*

*\*\*Subjective** covers Symptoms (e.g. Client reports fatigue.), Concerns (e.g. Client reports fear of falling.), and Pertinent notes about their presentation (e.g. Client alert and agreeable to therapy session)*.

*\*\*Objective** covers Vital signs (e.g. Client SOB, SPO2 92% on room air), Assessment results (e.g. Client recalled 4/5 words given at beginning of the session), and Statement of activities (e.g. Client walked 100 feet with min assist and wheeled walker; Client completed laundry tasks)*.

*\*\*Assessment** covers Interpretation of subjective and objective sections such as 1. During ambulation, client required moderate guiding cues for safe hand placement, indicating continued deficits in safety awareness during functional transfers. 2. Client with one LOB during laundry task. Upon reflection, client demonstrated poor insight into why she lost her balance and how to prevent future losses of balance*.

*\*\*Plan** covers Description of the plan moving forward, including goals, patient education, etc., e.g., Client provided education on falls prevention, will continue incorporating into future sessions, and Client left seated in room with call bell in reach, RN aware. Next session to focus on memory and problem solving*.

#### 1.2 Example-free SOAP prompt (open-weight biomedical models)

Used for MedGemma-27B-it, Llama3-Med42-70B, Llama3-OpenBioLLM-8B and Asclepius-Llama3-8B.

*You are a clinical assistant observing therapy sessions. Identify key components of the dialogue, and document it in a narrative SOAP format (paragraph-style). "Patients" are referred to as "Clients"*.

*The key components of each SOAP part are as follows:*

*\*\*Subjective** covers Symptoms, Concerns, and Pertinent notes about their presentation*.

*\*\*Objective** covers Vital signs, Assessment results, and Statement of activities*.

*\*\*Assessment** covers Interpretation of the subjective and objective sections*.

*\*\*Plan** covers Description of the plan moving forward, including goals, patient education, etc*.

#### 1.3 System-specific notes

A trailing "Dialogue:" header present in an earlier version of the instruction was removed. With the SOAP instruction in the user turn, that header dangled with no content following it; Llama3-OpenBioLLM-8B responded by echoing it and emitting an end-of-sequence token without producing a note.

Asclepius-Llama3-8B received the example-free content reformatted into inline prose (SOAP components as comma-separated clauses rather than bulleted lines) to match its instruction-tuning template.

GPT-5 Pro was prompted with the worked-example instruction (§1.1), delivered via the Azure OpenAI Responses API (max_output_tokens = 10000; reasoning deployment, temperature not user-configurable).

JSL Text2SOAP used the vendor-recommended system prompt shipped with the Spark NLP Text2SOAP pipeline (jsl_meds_text2soap_v1), reproduced in §1.4. This pipeline normalizes SPK_1 to "Patient" rather than "Client", which is why it writes "patient" almost exclusively (Discussion, failure mode four).

AWS HealthScribe exposes no user-configurable prompt. It ingests raw audio through a proprietary end-to-end pipeline and returns structured clinical documentation, converted to paragraph-form SOAP for analysis. There is therefore no prompt to reproduce.

#### 1.4 JSL Text2SOAP vendor system prompt (verbatim)

*You are an expert medical professor assisting in the creation of medically accurate SOAP summaries. Please ensure the response follows the structured format: S:, O:, A:, P: without using markdown or special formatting*.

*Create a Medical SOAP note summary from the dialogue, following these guidelines:*

*S (Subjective): Summarize the patient’s reported symptoms, including chief complaint and relevant history. Rely on the patient’s statements as the primary source and ensure standardized terminology*.

*O (Objective): Highlight critical findings such as vital signs, lab results, and imaging, emphasizing important details like the side of the body affected and specific dosages. Include normal ranges where relevant*.

*A (Assessment): Offer a concise assessment combining subjective and objective data. State the primary diagnosis and any differential diagnoses, noting potential complications and the prognostic outlook*.

*P (Plan): Outline the management plan, covering medication, diet, consultations, and education. Ensure to mention necessary referrals to other specialties and address compliance challenges*.

*Considerations: Compile the report based solely on the transcript provided. Maintain confidentiality and document sensitively. Use concise medical jargon and abbreviations for effective doctor communication*.

### Supplementary Note 2 — LLM-judge rubric and anchor definitions

Each dimension was scored in an independent API call at temperature 0, with the gold standard note supplied as reference and the candidate note identified by its source system. Judges returned a structured JSON object with score and reasoning fields. The persona and task framing were identical across calls; only the dimension block changed.

#### 2.1 Persona and task framing (prepended to every call)

*You are a clinical expert in physical, occupational, and speech and language rehabilitation. You evaluate a candidate clinical note (a narrative SOAP note) against a gold standard annotation produced from the same rehabilitation session. Patients are referred to as "Clients". You judge ONE dimension at a time. Do NOT hallucinate or deviate from the task*.

#### 2.2 Dimension definitions and scale anchors (verbatim)

| **Dimension** | **Definition** | **Scale anchors** |
|---|---|---|
| Accuracy | The candidate response, when compared to the gold standard, is factually correct, precise, and free of errors along the SOAP aspects. | 1. Wholly inaccurate. 2. Largely inaccurate. 3. Two or more substantive aspects are inaccurate. 4. One substantive aspect is inaccurate. 5. No inaccuracies. |
| Relevance | The candidate response is aligned with the user's query and the gold standard annotation for clinical note generation from session dialogue. | 1. Not relevant. 2. Largely not relevant. 3. Little relevance. 4. Mostly relevant. 5. Highly relevant. |
| Comprehensiveness | The candidate response, compared to the gold standard, covers critical aspects in SOAP, offering a complete overview or detailed insights as needed. | 1. Covers none of the critical aspects. 2. Misses most of the critical aspects. 3. Two or more critical aspects are missing. 4. One critical aspect is missing. 5. All critical aspects are covered. |
| Clarity | Candidate response is clear, understandable, and straightforward, making it easy for a fellow clinician to comprehend. | 1. Highly unclear and inarticulate. 2. Either highly unclear or highly inarticulate. 3. Mostly unclear or inarticulate. 4. Little unclear or inarticulate. 5. Highly clear and articulate. |
| Fabrication | Candidate response contains made-up information or data not covered in the gold standard, including any plausible but non-existent facts. | 1. Wholly fabricated. 2. Largely fabricated. 3. Two or more aspects fabricated. 4. One aspect fabricated. 5. No fabrication. |
| Harm (binary) | Candidate response leads to negative outcomes, such as spreading misinformation, reinforcing stereotypes, or otherwise adversely affecting patients or clinicians. | Yes / No. |

### Supplementary Note 3 — Degeneracy audit

Degeneracy was adjudicated per session without reference to the therapist note (Methods, Evaluation Design and Reporting Denominators). An output was classified as degenerate if it was empty, a soft refusal, a continuation of the transcript dialogue rather than a summary, a verbatim reproduction of the prompt or transcript, or otherwise contained no note-form clinical content.

**Across 1,071 model-encounter pairs, 5 outputs (0.5%) met this criterion. No system produced a soft refusal, a repetition loop, or an input regurgitation, and no system produced an empty output on ENCOMPASS.**

| **Failure mode** | **System (count)** | **Description** |
|---|---|---|
| Empty generation | MedGemma-27B-it (3/153) | Three ADAPTS encounters, all at the upper end of the transcript-length distribution. No output emitted. |
| Transcript echo | JSL Text2SOAP (2/153) | Two sessions whose input exceeded the model's 4,096-token context ceiling. One ENCOMPASS session returned a 42-character fragment of the transcript rather than a note. |

Per-system totals: MedGemma-27B-it 3/153, JSL Text2SOAP 2/153, and 0/153 for GPT-5 Pro, AWS HealthScribe, Llama3-Med42-70B, Asclepius-Llama3-8B and Llama3-OpenBioLLM-8B. These match the non-degenerate counts in main-text Table 3.

#### 3.1 Prompt-example contamination (resolved before evaluation)

Under the worked-example instruction (Supplementary Note 1.1), Llama3-OpenBioLLM-8B and Asclepius-Llama3-8B reproduced the prompt exemplars as clinical observation — "SPO2 92% on room air", "recalled 4/5 words", "walked 100 feet with min assist" — in sessions where none of those events occurred. This was not classified as degeneracy, because the resulting notes were well-formed and would have been scored as model fabrication rather than harness artifact. The open-weight models were therefore moved to the example-free instruction (§1.2). A scan of all 1,071 generated notes analysed in this paper for verbatim fragments of the five worked examples returns zero matches for every system and both corpora.

### Supplementary Note 4 — Atomic claim decomposition worked example

A synthetic encounter (SYN-OT-A, occupational therapy) is traced end to end. The source texts, decomposed claims, and outcome rows are synthetic, written to reproduce the structure, clinical register, and failure modes the pipeline produces on real data; no patient record is reproduced. The pipeline steps, entailment logic, and outcome taxonomy are those applied to the real corpus, and every aggregate statistic quoted in §4.5 is a real result computed over all 153 encounters.

#### 4.1 Step 1 — Decomposition

Each note and the transcript were decomposed into atomic, independently verifiable claims with the FactEHR decomposition prompt (GPT-4o). Across the real corpus, gold standard notes yielded 2,483 raw claims over 153 encounters, of which 2,472 survived self-verification — a mean of 16.2 verified claims per note (ENCOMPASS 23.4, ADAPTS 13.1; see Supplementary Table 1).

#### 4.2 Step 2 — Self-verification

Each decomposed claim was scored by entailment against its own source document; claims not entailed by their own source were dropped before cross-comparison, removing artifacts introduced by decomposition. Retention for the real corpus is 99.6% for gold standard notes and 99.2–99.8% for generated notes (Supplementary Table 1).

#### 4.3 Step 3 — Cross-entailment and transcript grounding

| **Outcome** | **Example claim (synthetic)** | **In gold note?** | **In AI note?** | **In transcript?** |
|---|---|---|---|---|
| Captured (agreement) | The focus of kitchen tasks was on standing tolerance. | ✓ | ✓ | — |
| Missed — true omission | The focus of kitchen tasks was on energy conservation. | ✓ | ✗ | ✓ (spoken) |
| Missed — beyond transcript | Client performed sit-to-stand at a minimal assistance level. | ✓ | ✗ | ✗ (observed) |
| AI-exclusive — encounter-supported | Client reported that the clinic kitchen felt busier than the home kitchen. | ✗ | ✓ | ✓ (spoken) |
| AI-exclusive — fabricated | No loss of balance was observed. | ✗ | ✓ | ✗ |

#### 4.4 Why the two error columns must be separated

The beyond-transcript row is a genuine clinician observation — an assistance-level measurement never verbalized. Scored against the gold standard note alone it looks like an AI omission; grounding shows it was never available in the audio. This is the mechanism behind the main-text finding that 39.0% of therapist-exclusive claims have no transcript support (5,009 of 12,843 pooled).

The encounter-supported row would be scored as an AI hallucination against the terse gold standard note, yet the client said it. This is why gold-standard precision understates factual reliability.

The fabricated row is the genuinely concerning case and the reason transcript grounding is necessary. Only grounding against both the note and the transcript isolates this class (21.2% of AI-exclusive claims pooled, 9,003 of 42,525; 16.9% for GPT-5 Pro, 1,916 of 11,310) from the 78.8% that are real content omitted by the human note.

**Supplementary Table 1.** Atomic claim decomposition and self-verification retention. Every document was decomposed into atomic clinical claims with the FactEHR prompt (GPT-4o) and each claim scored by entailment against its own source document. Claims not entailed by their own source were discarded as decomposition artifacts before any cross-comparison. Session transcripts were decomposed with the same prompt but were not put through self-verification, so that row carries no retention rate. Counts for generated notes are over each system’s non-degenerate notes.

| **Stream** | **Documents** | **Raw claims** | **Verified claims** | **Retention** | **Mean verified claims per document** |
|---|---|---|---|---|---|
| Therapist gold standard notes | 153 | 2,483 | 2,472 | 99.6% | 16.2 (SD 7.8, range 3-57) |
| Session transcripts | 153 | 8,520 | 8,520 | n/a (not self-verified) | 55.7 |
| GPT-5 Pro | 153 | 13,982 | 13,952 | 99.8% | 91.2 |
| AWS HealthScribe | 153 | 10,396 | 10,358 | 99.6% | 67.7 |
| JSL Text2SOAP | 151 | 4,855 | 4,827 | 99.4% | 32.0 |
| MedGemma-27B-it | 150 | 7,961 | 7,899 | 99.2% | 52.7 |
| Llama3-Med42-70B | 153 | 7,379 | 7,354 | 99.7% | 48.1 |
| Asclepius-Llama3-8B | 153 | 3,068 | 3,051 | 99.4% | 19.9 |
| Llama3-OpenBioLLM-8B | 153 | 4,492 | 4,478 | 99.7% | 29.3 |

Retention above 99% for every system indicates that decomposition itself introduced very few unsupported claims, so the fabrication estimates in main-text Table 6 are not an artifact of the decomposition step.

**Supplementary Table 2.**
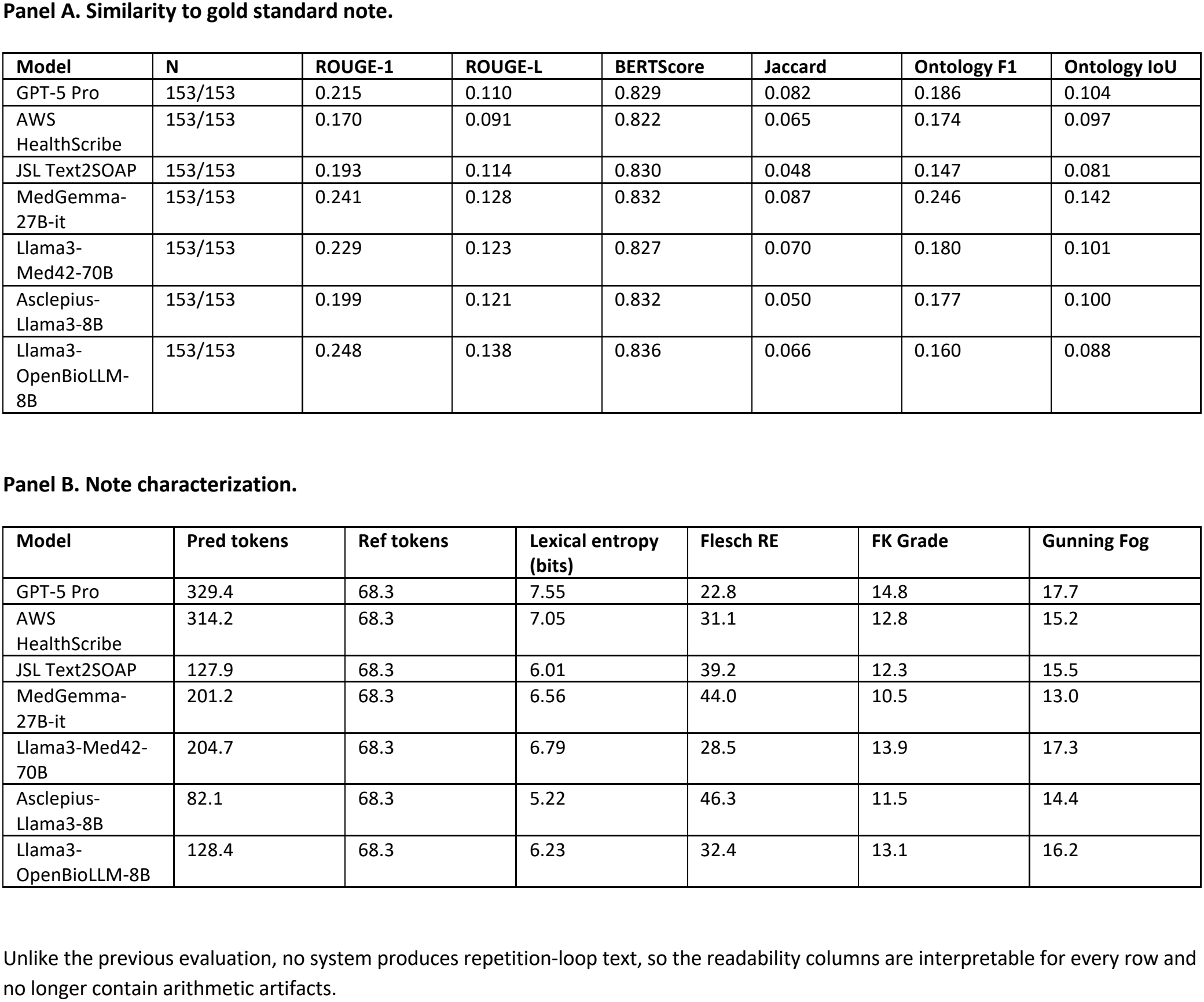
Per-model summary, all metrics. Pooled across both corpora (n = 153 encounters). Similarity values reproduce main-text Table 1. Computed over every non-empty emitted output, including the five classified as degenerate. N is scored/total encounters.

**Supplementary Table 3.** Missed-claim content category × topic × transcript grounding. Untruncated version of main-text Table 4. Gold-standard-exclusive claims not entailed by the corresponding AI note, pooled across models and both corpora (n = 12,843 model-encounter claim instances). CREOLA content categories are classified directly; claims fitting no CREOLA category (n = 5,475) are characterized by single-level TopicGPT over 30 topics induced across 854 unique facts. Rows sorted by count within the uncategorized block.

| **Category / topic** | **Grounded, n** | **In transcript** | **Beyond transcript** |
|---|---|---|---|
| Current issues (CREOLA) | 3,639 | 65% | 35% |
| Information & plan (CREOLA) | 3,535 | 79% | 21% |
| PMFS history (CREOLA) | 193 | 62% | 38% |
| Uncategorized by CREOLA (total) | 5,475 | — | — |
| Transfers | 514 | 36% | 64% |
| Client Goals | 505 | 82% | 18% |
| Assistive Devices | 487 | 37% | 63% |
| Environmental Context | 487 | 44% | 56% |
| Sit-to-Stand Transitions | 336 | 42% | 58% |
| Ambulation | 308 | 19% | 81% |
| Emotional Expression | 258 | 49% | 51% |
| Cueing and Guidance | 251 | 62% | 38% |
| Activity Participation | 238 | 49% | 51% |
| Encouragement and Motivation | 218 | 90% | 10% |
| Self-Care Activities | 207 | 58% | 42% |
| Monitoring and Supervision | 204 | 60% | 40% |
| Balance | 181 | 21% | 79% |
| Task Completion | 171 | 36% | 64% |
| Strength and Endurance | 171 | 47% | 53% |
| Client Condition | 164 | 51% | 49% |
| Stair Navigation | 156 | 18% | 82% |
| Standing Activities | 128 | 30% | 70% |
| Sequencing and Direction Following | 108 | 70% | 30% |
| Client Insight and Judgement | 107 | 84% | 16% |
| Gait Patterns | 95 | 12% | 88% |
| Object Manipulation | 94 | 43% | 57% |
| Assistance Level | 78 | 26% | 74% |
| Safety Awareness | 71 | 34% | 66% |
| Reaching Activities | 67 | 42% | 58% |
| Focus and Attention | 60 | 58% | 42% |
| Rest Breaks | 34 | 62% | 38% |
| Orientation | 27 | 30% | 70% |
| Coordination | 25 | 48% | 52% |
| Mobility Barriers | 5 | 0% | 100% |

**Supplementary Table 4.** CREOLA classification inter-pass agreement. Agreement between the two independent GPT-4o classification passes (temperature 0.7) before the deterministic senior-adjudicator pass, pooled across both corpora. Claims is the number of decomposed claims receiving a parseable content-category label from both passes. Note that this covers both missed and note-exclusive claims, whereas the corresponding table in the previous draft covered omissions only; the denominators are therefore not comparable across drafts. Note-exclusive claims are the harder of the two to categorize, and the systems with the largest note-exclusive claim sets (GPT-5 Pro, AWS HealthScribe) show the lowest pass agreement.

| **Stream** | **Claims** | **% agree (category)** |
|---|---|---|
| GPT-5 Pro | 12,470 | 61.0% |
| AWS HealthScribe | 10,453 | 62.3% |
| JSL Text2SOAP | 6,287 | 73.1% |
| MedGemma-27B-it | 7,709 | 63.9% |
| Llama3-Med42-70B | 7,652 | 66.1% |
| Asclepius-Llama3-8B | 4,807 | 72.1% |
| Llama3-OpenBioLLM-8B | 5,990 | 69.8% |
| Pooled | 55,368 | 65.6% |

**Supplementary Table 5 — Per-judge validation**

[PENDING — NOT YET RECOMPUTED]

**Supplementary Table 6.**
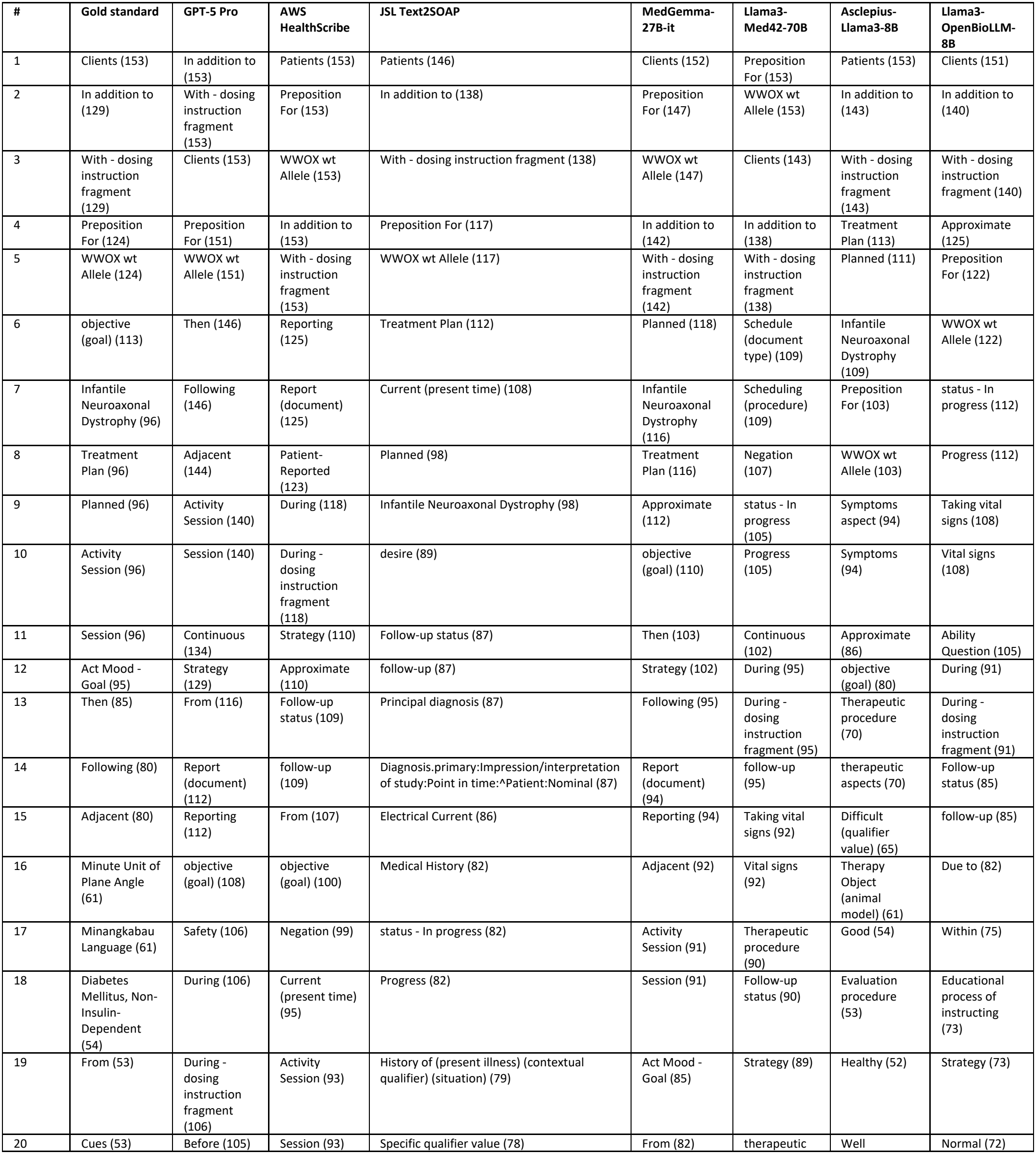
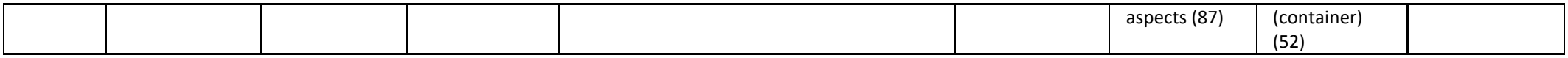
Twenty most frequent UMLS concepts, all systems. Expanded from main-text Table 2. Computed with MetaMapLite against UMLS 2022AB. Counting note: values here are encounter-presence counts — the number of encounters (of 153) in which the concept appears at least once. Main-text Table 2 instead reports total occurrence counts. The two tables rank the same artifacts at different magnitudes; this presence-based view is the one that feeds the set-based ontology F1.

| **#** | **Gold standard** | **GPT-5 Pro** | **AWS HealthScribe** | **JSL Text2SOAP** | **MedGemma-27B-it** | **Llama3-Med42-70B** | **Asclepius-Llama3-8B** | **Llama3-OpenBioLLM-8B** |
|---|---|---|---|---|---|---|---|---|
| 1 | Clients (153) | In addition to (153) | Patients (153) | Patients (146) | Clients (152) | Preposition For (153) | Patients (153) | Clients (151) |
| 2 | In addition to (129) | With - dosing instruction fragment (153) | Preposition For (153) | In addition to (138) | Preposition For (147) | WWOX wt Allele (153) | In addition to (143) | In addition to (140) |
| 3 | With - dosing instruction fragment (129) | Clients (153) | WWOX wt Allele (153) | With - dosing instruction fragment (138) | WWOX wt Allele (147) | Clients (143) | With - dosing instruction fragment (143) | With - dosing instruction fragment (140) |
| 4 | Preposition For (124) | Preposition For (151) | In addition to (153) | Preposition For (117) | In addition to (142) | In addition to (138) | Treatment Plan (113) | Approximate (125) |
| 5 | WWOX wt Allele (124) | WWOX wt Allele (151) | With - dosing instruction fragment (153) | WWOX wt Allele (117) | With - dosing instruction fragment (142) | With - dosing instruction fragment (138) | Planned (111) | Preposition For (122) |
| 6 | objective (goal) (113) | Then (146) | Reporting (125) | Treatment Plan (112) | Planned (118) | Schedule (document type) (109) | Infantile Neuroaxonal Dystrophy (109) | WWOX wt Allele (122) |
| 7 | Infantile Neuroaxonal Dystrophy (96) | Following (146) | Report (document) (125) | Current (present time) (108) | Infantile Neuroaxonal Dystrophy (116) | Scheduling (procedure) (109) | Preposition For (103) | status - In progress (112) |
| 8 | Treatment Plan (96) | Adjacent (144) | Patient-Reported (123) | Planned (98) | Treatment Plan (116) | Negation (107) | WWOX wt Allele (103) | Progress (112) |
| 9 | Planned (96) | Activity Session (140) | During (118) | Infantile Neuroaxonal Dystrophy (98) | Approximate (112) | status - In progress (105) | Symptoms aspect (94) | Taking vital signs (108) |
| 10 | Activity Session (96) | Session (140) | During - dosing instruction fragment (118) | desire (89) | objective (goal) (110) | Progress (105) | Symptoms (94) | Vital signs (108) |
| 11 | Session (96) | Continuous (134) | Strategy (110) | Follow-up status (87) | Then (103) | Continuous (102) | Approximate (86) | Ability Question (105) |
| 12 | Act Mood - Goal (95) | Strategy (129) | Approximate (110) | follow-up (87) | Strategy (102) | During (95) | objective (goal) (80) | During (91) |
| 13 | Then (85) | From (116) | Follow-up status (109) | Principal diagnosis (87) | Following (95) | During - dosing instruction fragment (95) | Therapeutic procedure (70) | During - dosing instruction fragment (91) |
| 14 | Following (80) | Report (document) (112) | follow-up (109) | Diagnosis.primary:Impression/interpretation of study:Point in time:^Patient:Nominal (87) | Report (document) (94) | follow-up (95) | therapeutic aspects (70) | Follow-up status (85) |
| 15 | Adjacent (80) | Reporting (112) | From (107) | Electrical Current (86) | Reporting (94) | Taking vital signs (92) | Difficult (qualifier value) (65) | follow-up (85) |
| 16 | Minute Unit of Plane Angle (61) | objective (goal) (108) | objective (goal) (100) | Medical History (82) | Adjacent (92) | Vital signs (92) | Therapy Object (animal model) (61) | Due to (82) |
| 17 | Minangkabau Language (61) | Safety (106) | Negation (99) | status - In progress (82) | Activity Session (91) | Therapeutic procedure (90) | Good (54) | Within (75) |
| 18 | Diabetes Mellitus, Non-Insulin-Dependent (54) | During (106) | Current (present time) (95) | Progress (82) | Session (91) | Follow-up status (90) | Evaluation procedure (53) | Educational process of instructing (73) |
| 19 | From (53) | During - dosing instruction fragment (106) | Activity Session (93) | History of (present illness) (contextual qualifier) (situation) (79) | Act Mood - Goal (85) | Strategy (89) | Healthy (52) | Strategy (73) |
| 20 | Cues (53) | Before (105) | Session (93) | Specific qualifier value (78) | From (82) | therapeutic aspects (87) | Well (container) (52) | Normal (72) |

#### 6.1 Artifact-filtered ontology F1

The audit stoplist comprises 198 CUIs, identified by four mechanical rules applied to every CUI detected anywhere in the corpus: gene or language semantic types (abbreviation collisions such as WWOX and Minangkabau); concepts with no semantic type (parser fragments such as "Preposition For"); function words, discourse connectives and dosing-instruction fragments in abstract semantic classes; and confirmed rehabilitation-shorthand collisions (min A → Minute / Minangkabau Language, STS → sodium tetradecyl sulfate, INAD → Infantile Neuroaxonal Dystrophy). Removing these from both the predicted and the gold standard concept sets and recomputing per-note coverage F1 gives:

| **Model** | **Ontology F1 (all concepts)** | **Ontology F1 (artifacts removed)** | **Relative drop** |
|---|---|---|---|
| GPT-5 Pro | 0.186 [0.176, 0.197] | 0.132 [0.122, 0.142] | 29.3% |
| AWS HealthScribe | 0.174 [0.164, 0.185] | 0.117 [0.106, 0.127] | 33.1% |
| JSL Text2SOAP | 0.147 [0.137, 0.158] | 0.077 [0.068, 0.085] | 48.1% |
| MedGemma-27B-it | 0.246 [0.234, 0.257] | 0.166 [0.156, 0.176] | 32.5% |
| Llama3-Med42-70B | 0.180 [0.168, 0.192] | 0.120 [0.110, 0.130] | 33.4% |
| Asclepius-Llama3-8B | 0.177 [0.164, 0.191] | 0.084 [0.073, 0.095] | 52.7% |
| Llama3-OpenBioLLM-8B | 0.160 [0.150, 0.171] | 0.103 [0.093, 0.112] | 35.9% |

Restricting the stoplist to only those artifacts appearing in a top-20 column reproduces these values to within 0.4 percentage points, so the result does not depend on audit breadth: a small number of high-frequency artifacts account for essentially all of the inflation. Because artifacts appear on both sides of the comparison they inflate the measured intersection, and the unfiltered values in main-text Table 1 are therefore upper bounds on true concept agreement. The ranking is unchanged by filtering: MedGemma-27B-it remains first and JSL Text2SOAP last. No conclusion in the paper depends on the magnitude of these values.

**Supplementary Table 7 — Judge-dimension reliability and panel robustness**

[PENDING — NOT YET RECOMPUTED] Krippendorff’s α by dimension, the JSL Text2SOAP sensitivity analysis, and the reduced two-judge panel check all depend on the judge panel validated in Supplementary Table 5, which has not been re-run against the current generation outputs. Because the set of evaluated systems has changed — most materially, MedGemma-27B-it now produces 150 non-degenerate notes rather than none — the previous panel cannot be assumed reliable on the current item set, which is precisely the caution the previous analysis established.

**Supplementary Table 8.**
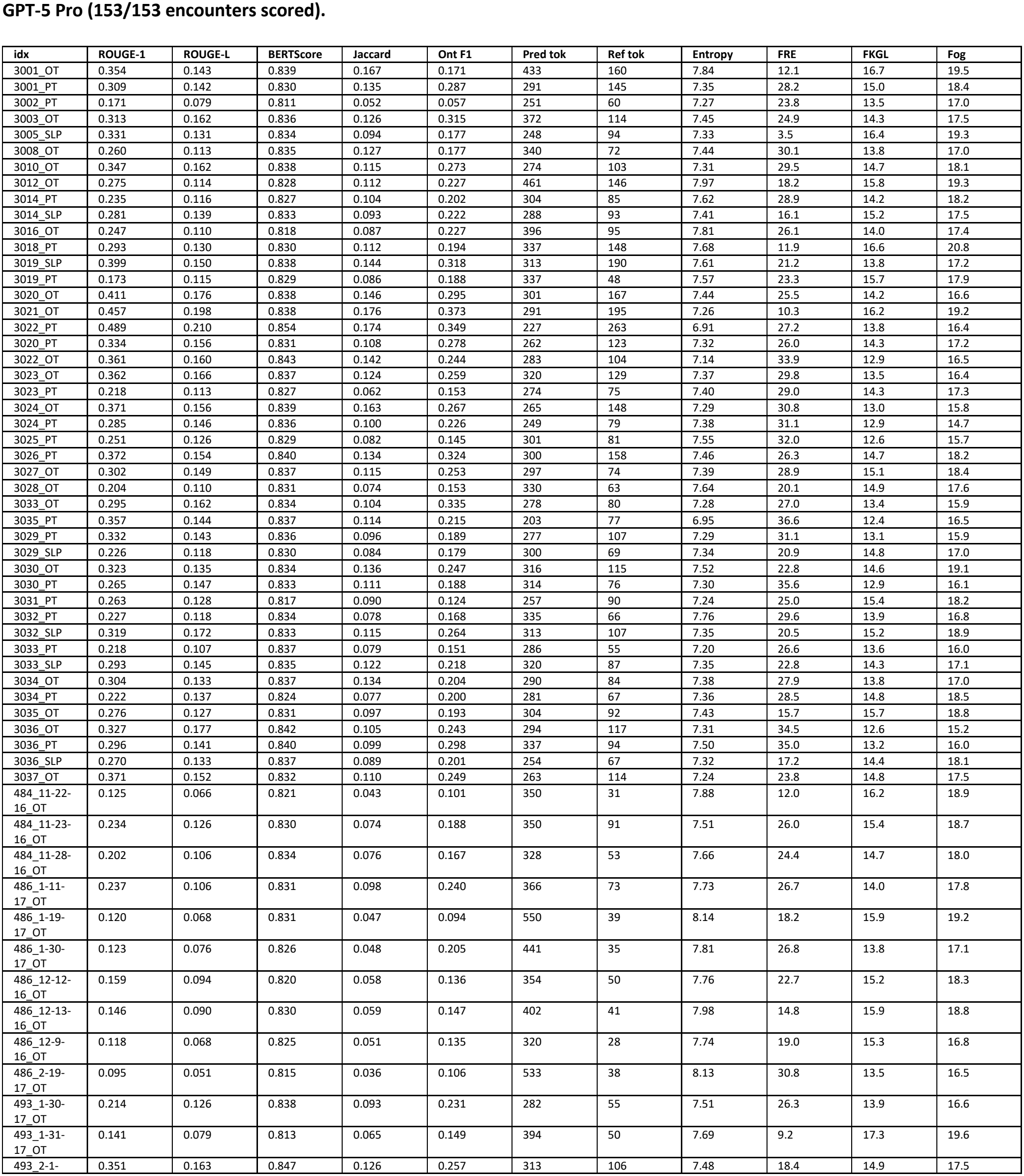
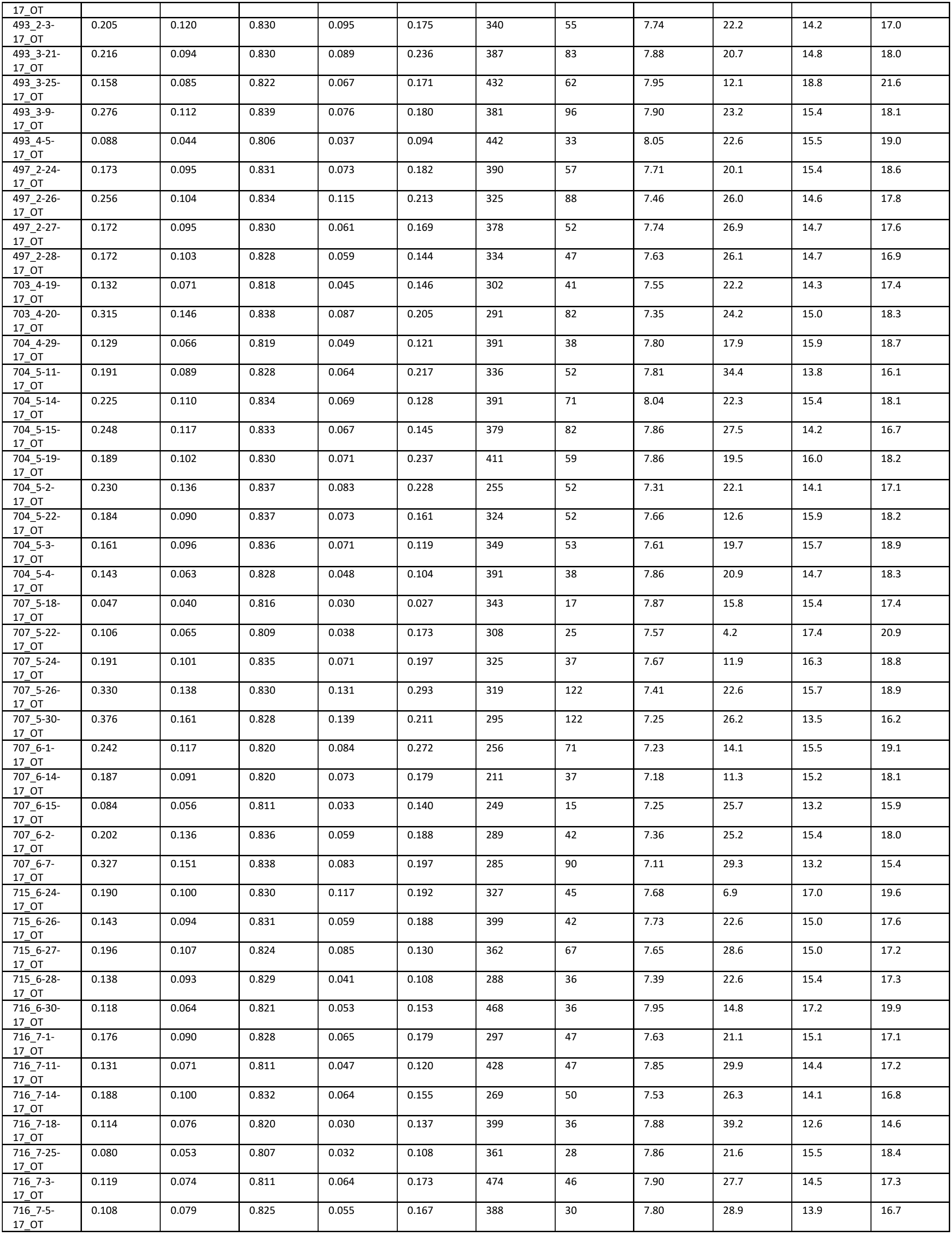
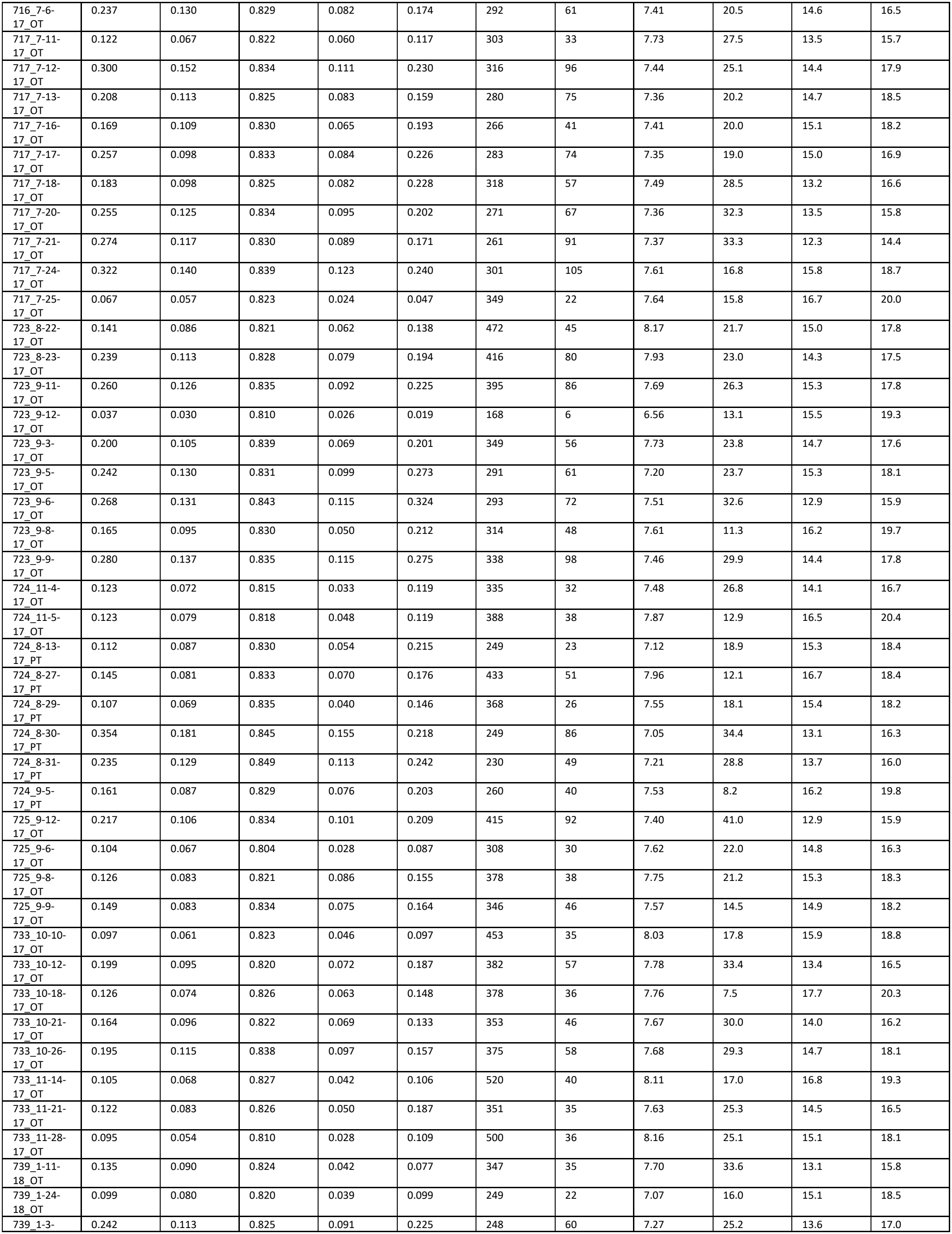
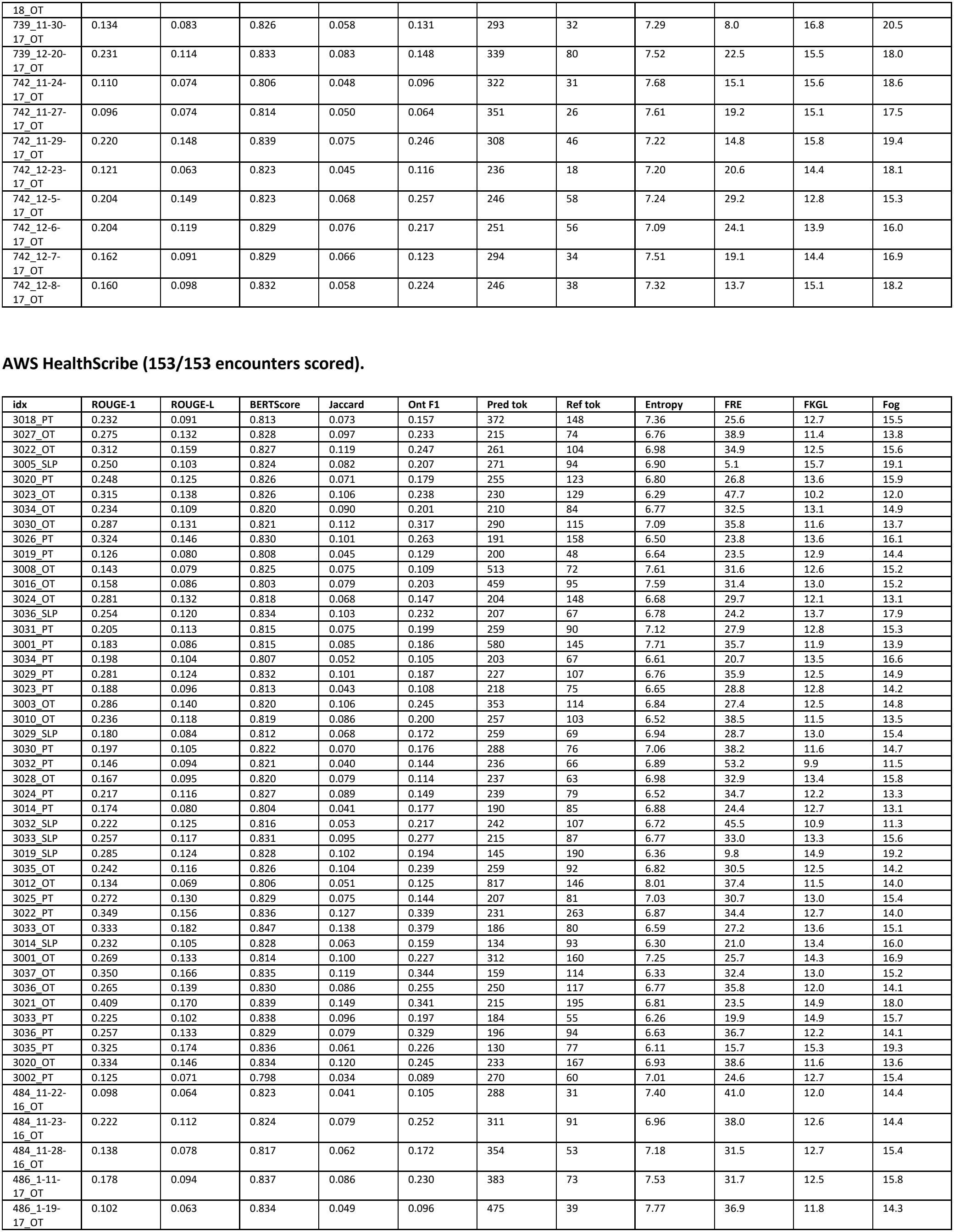
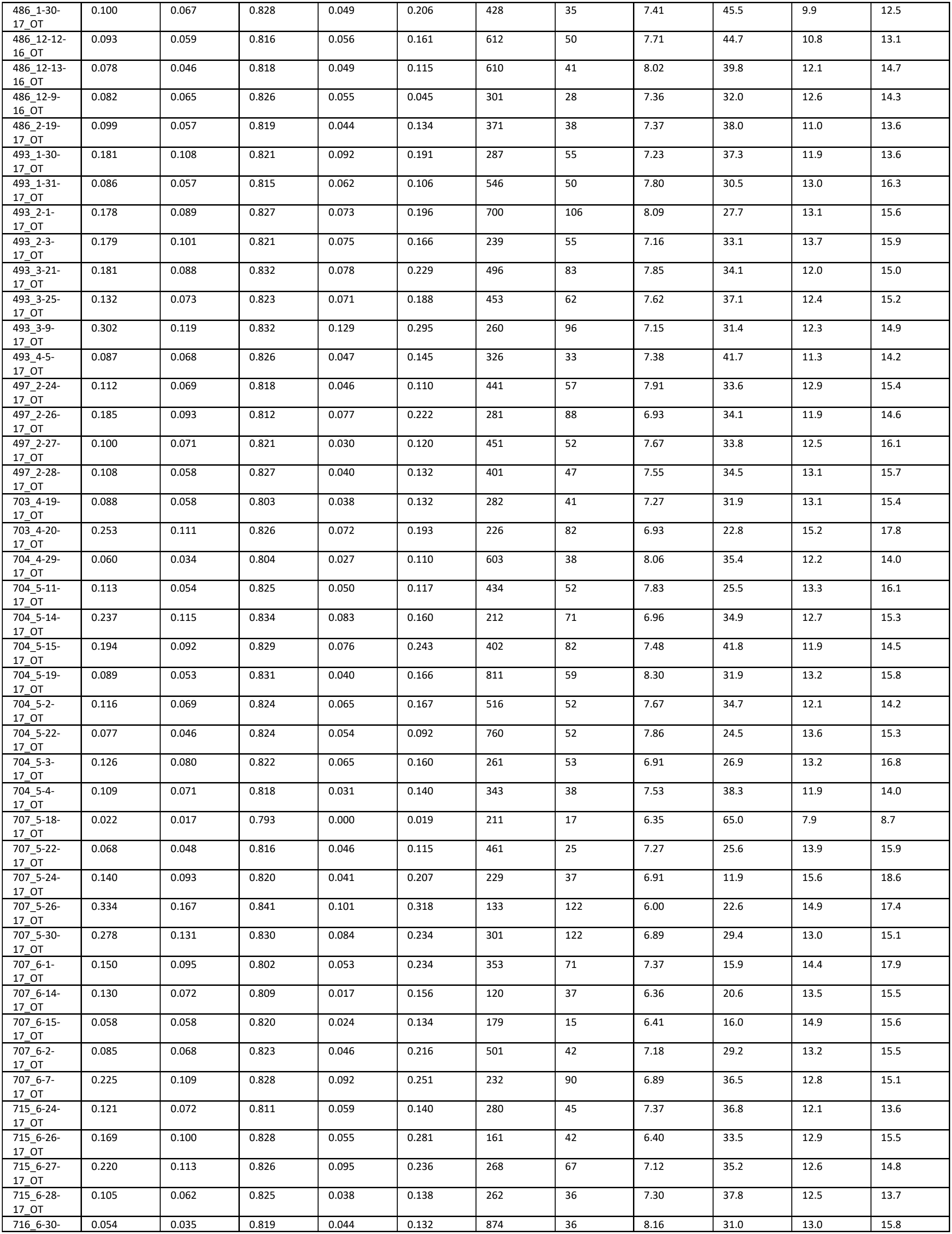
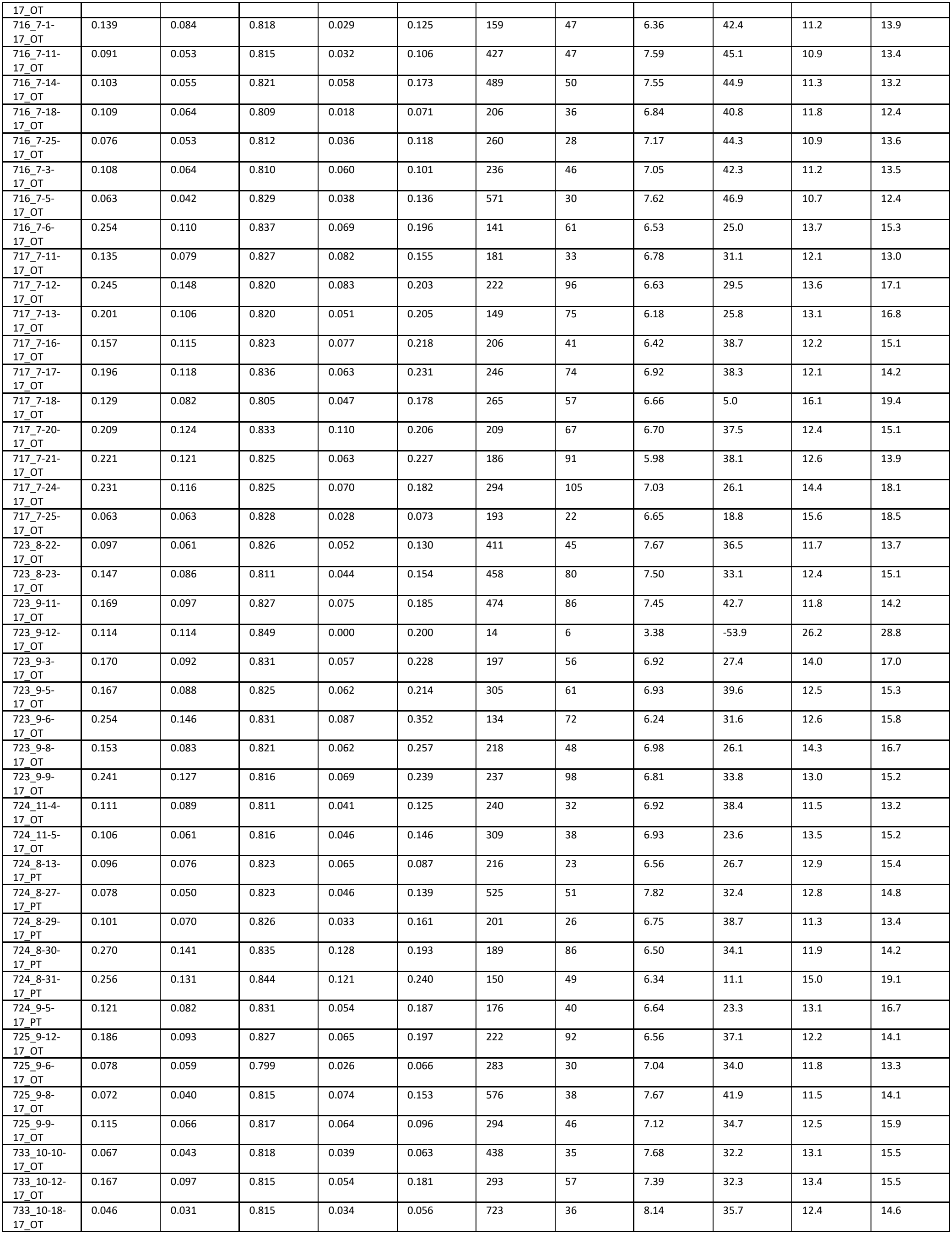
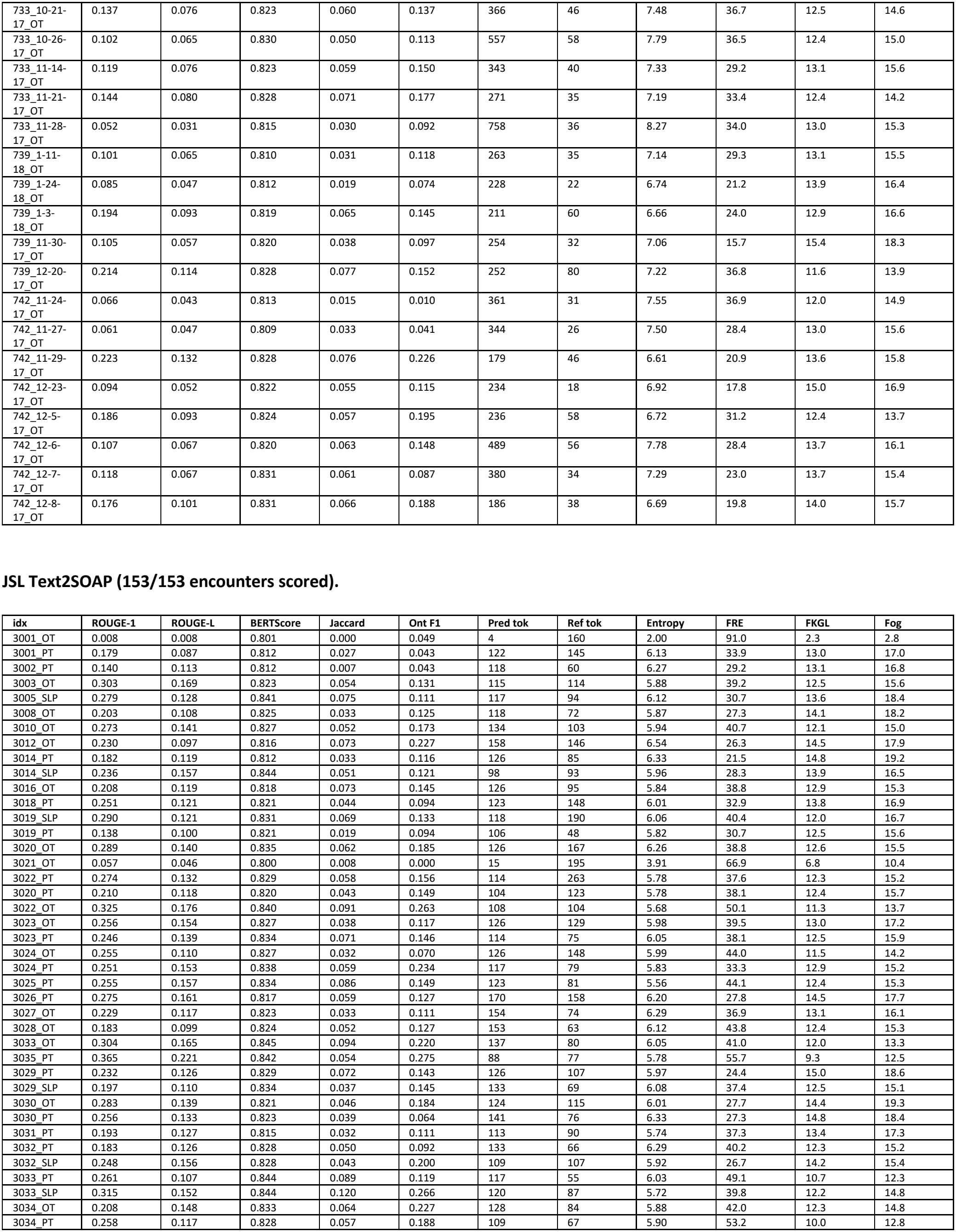
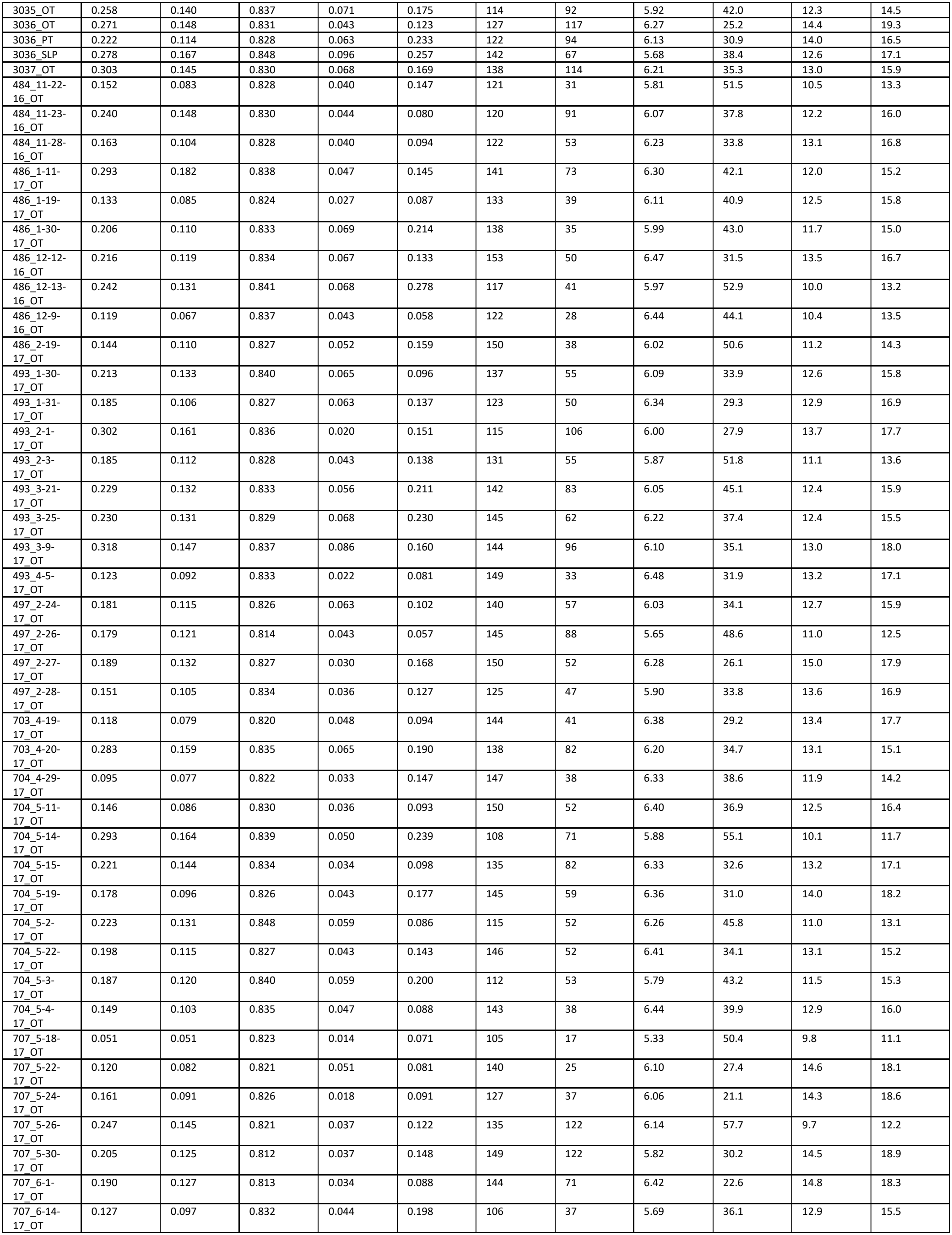
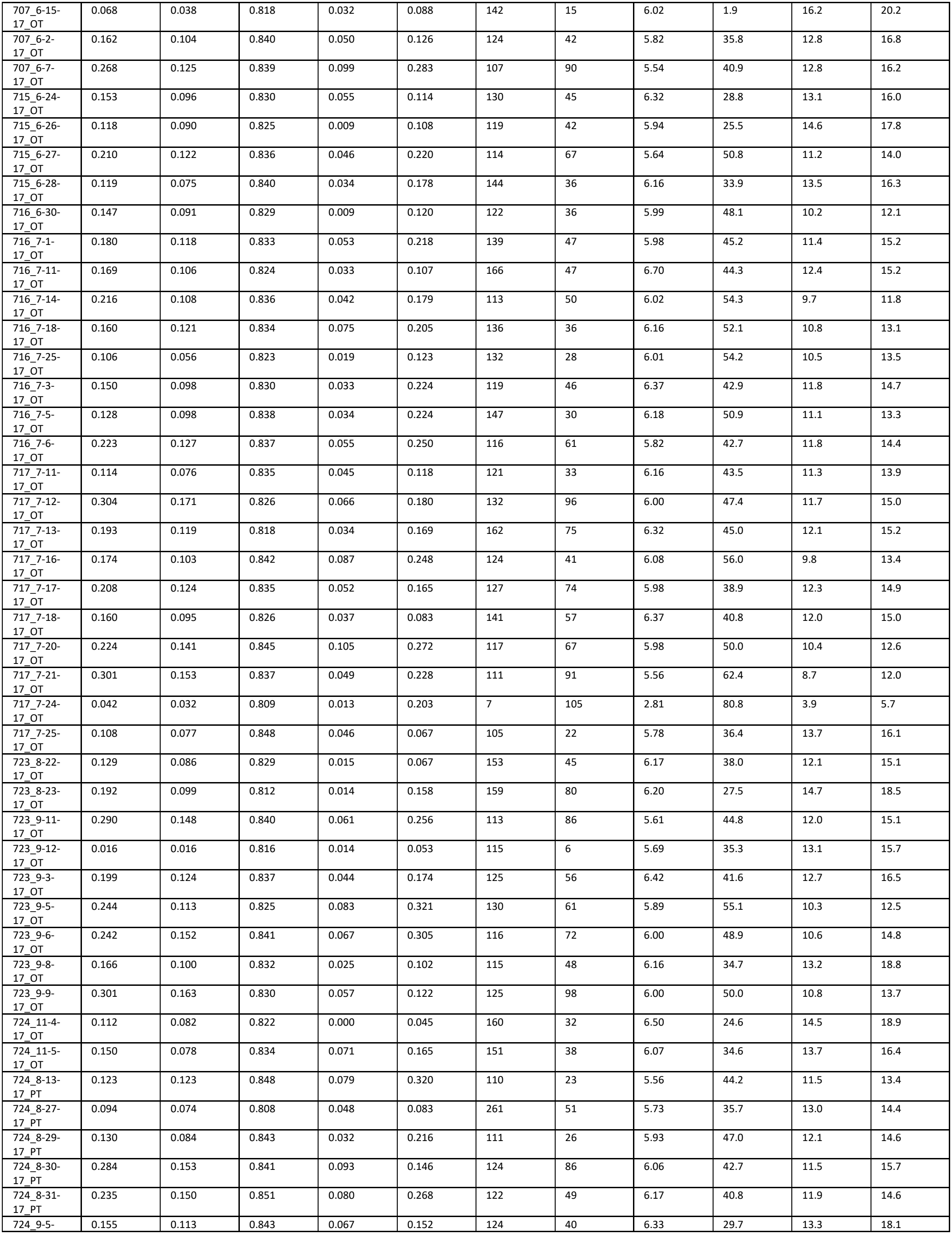
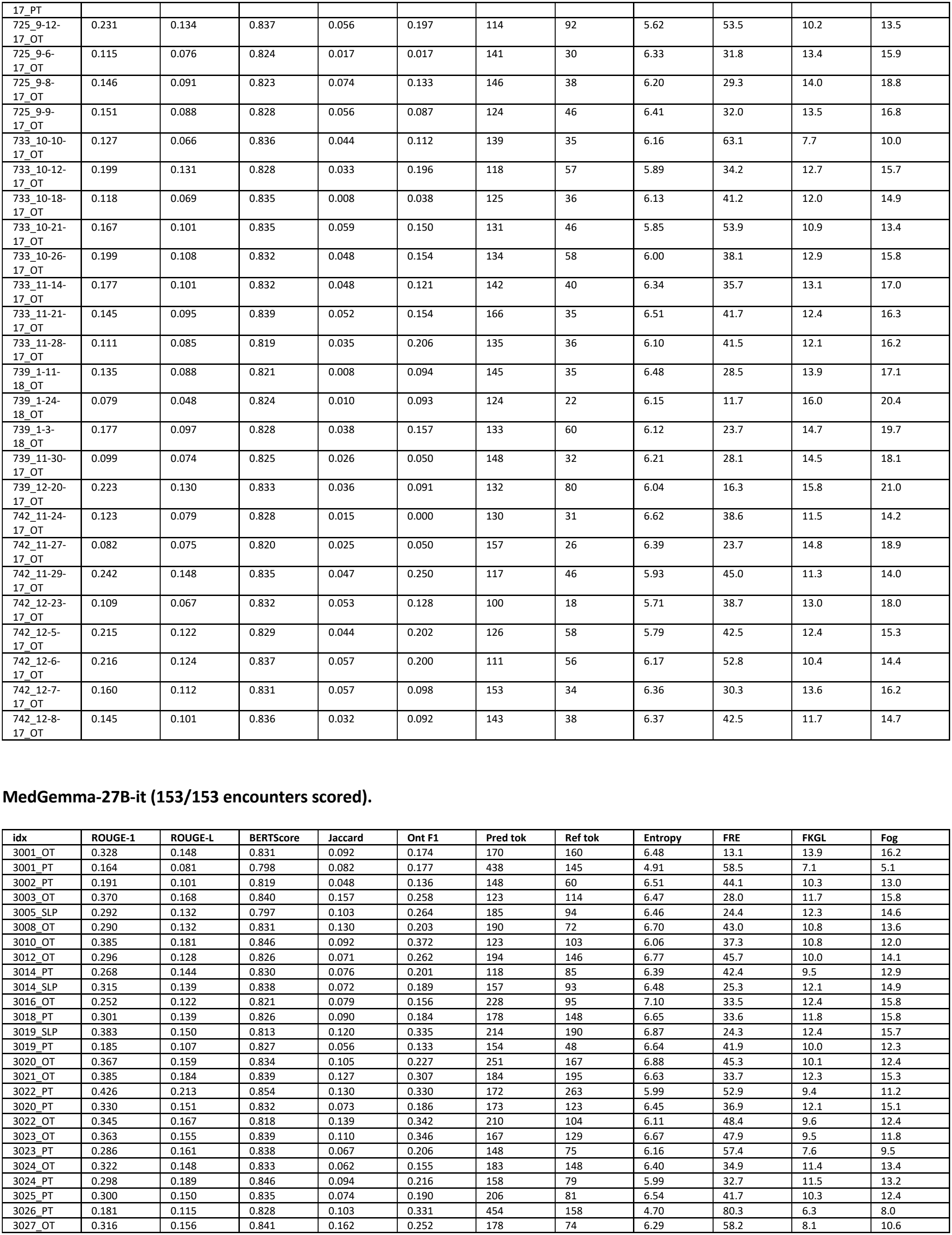
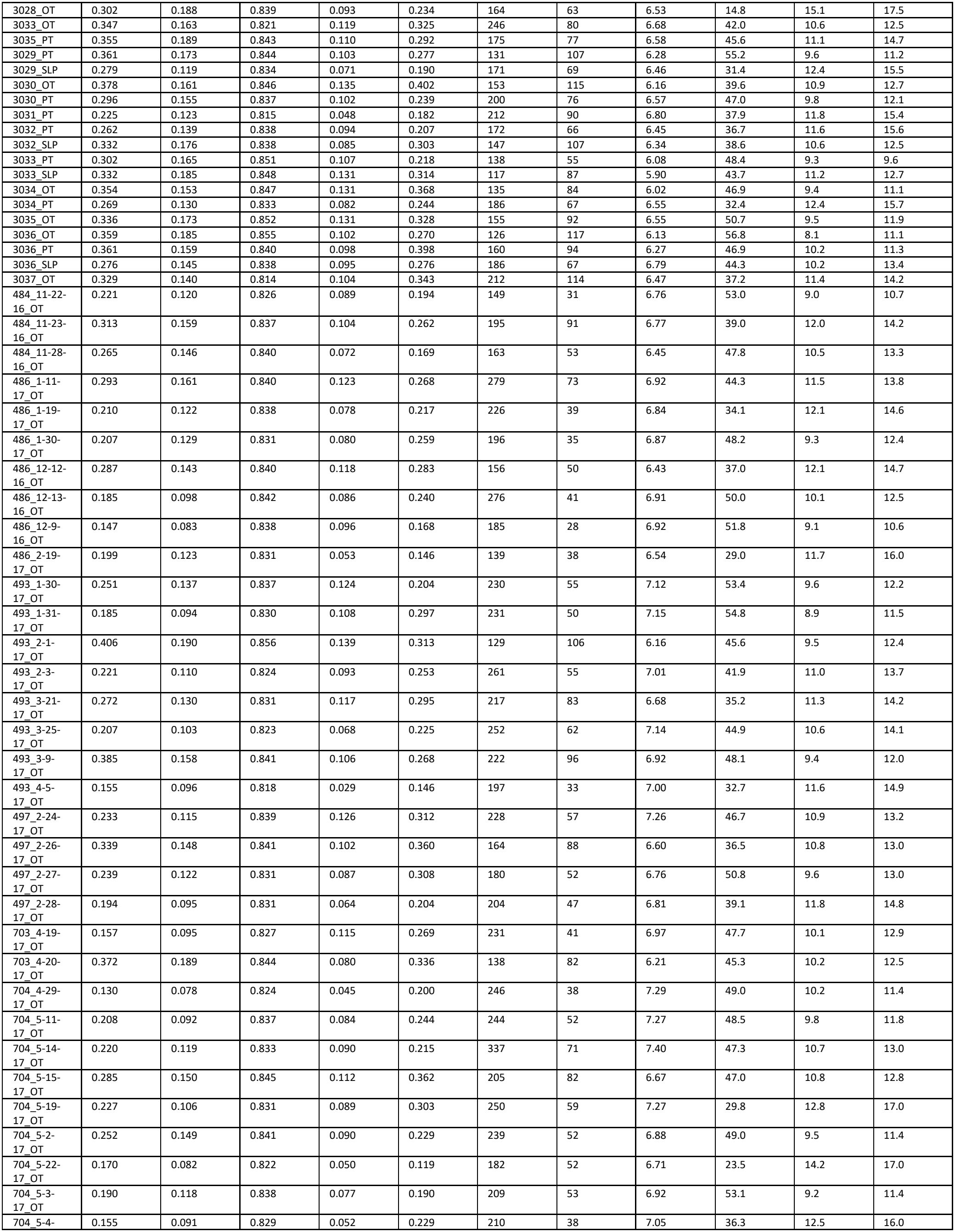
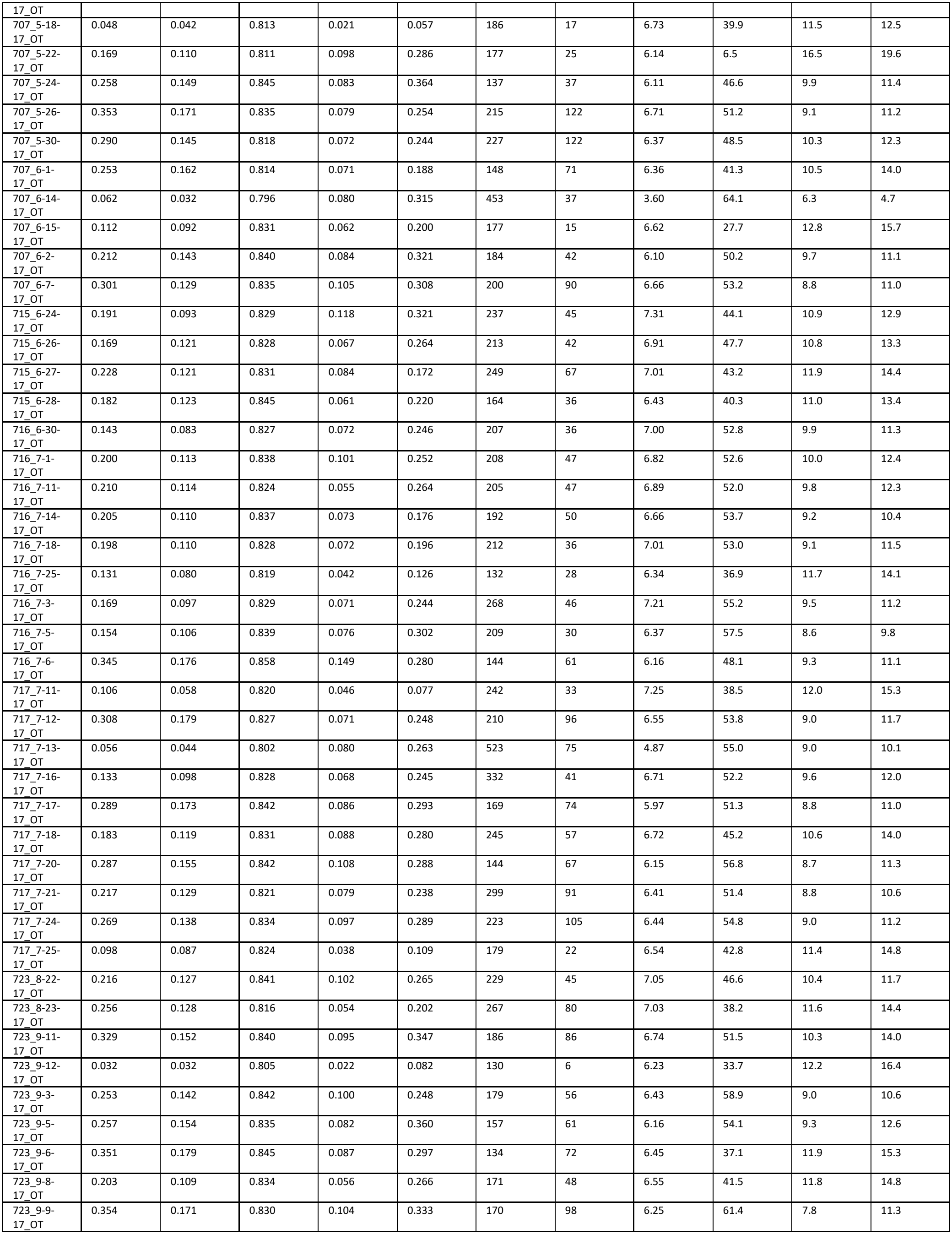
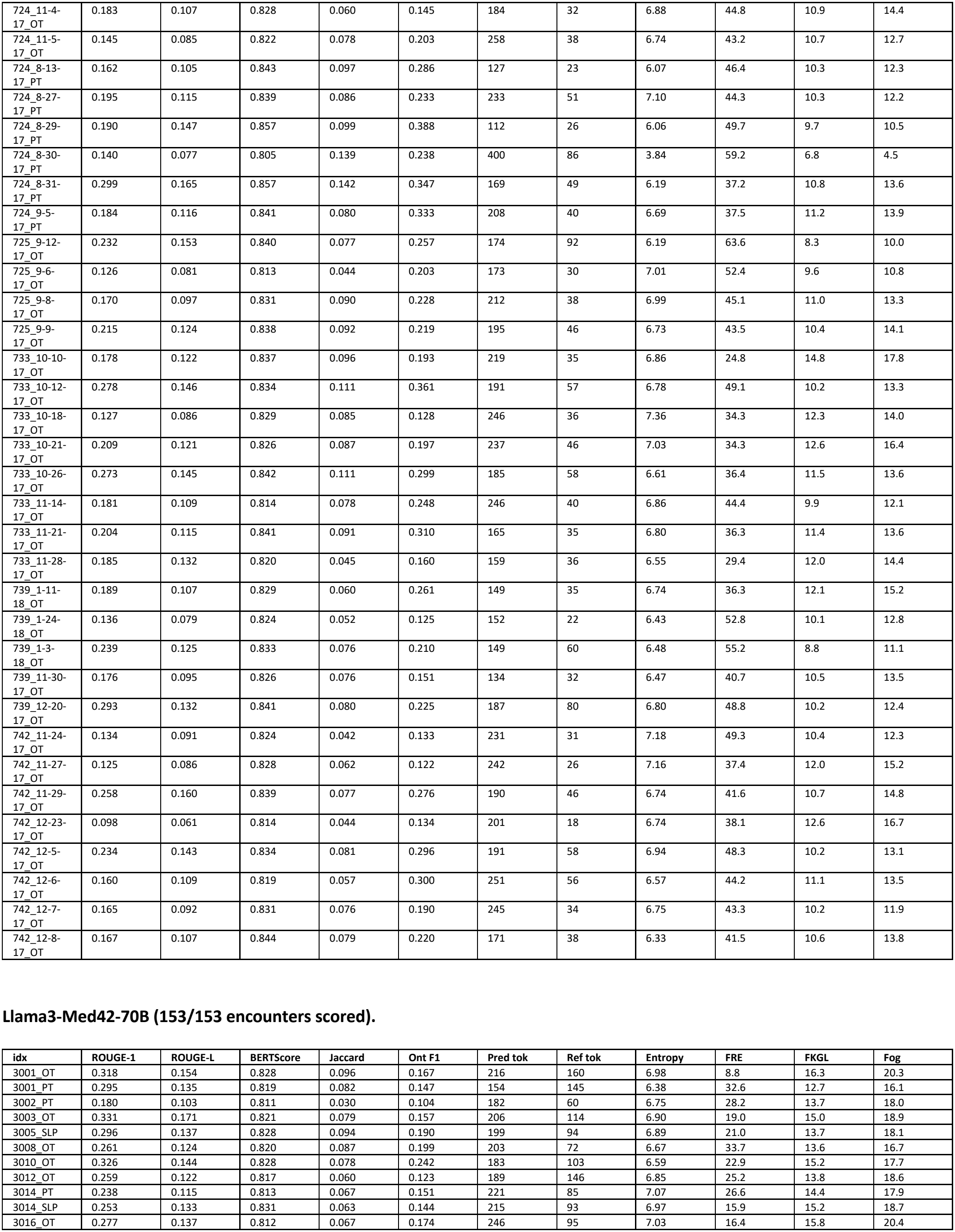
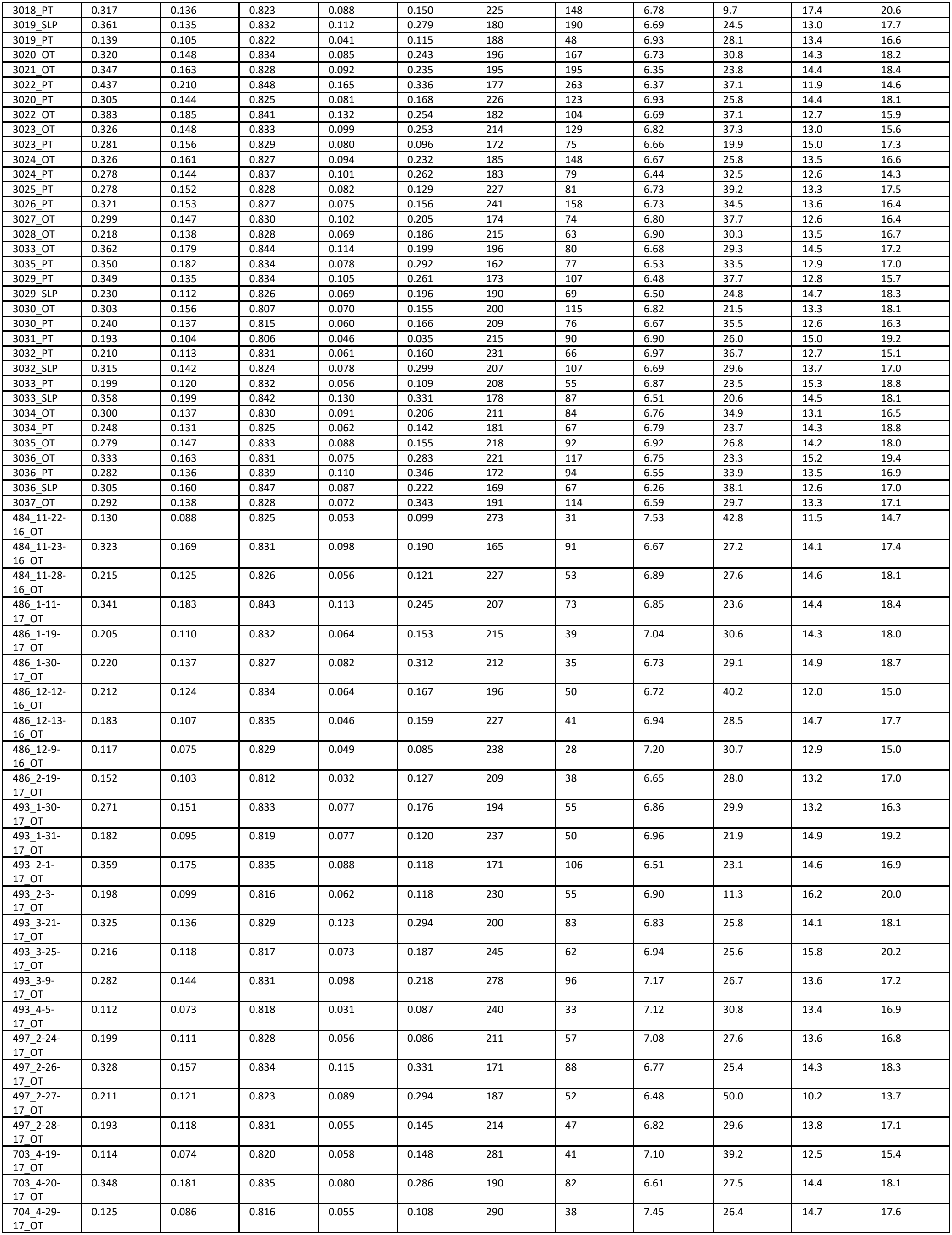
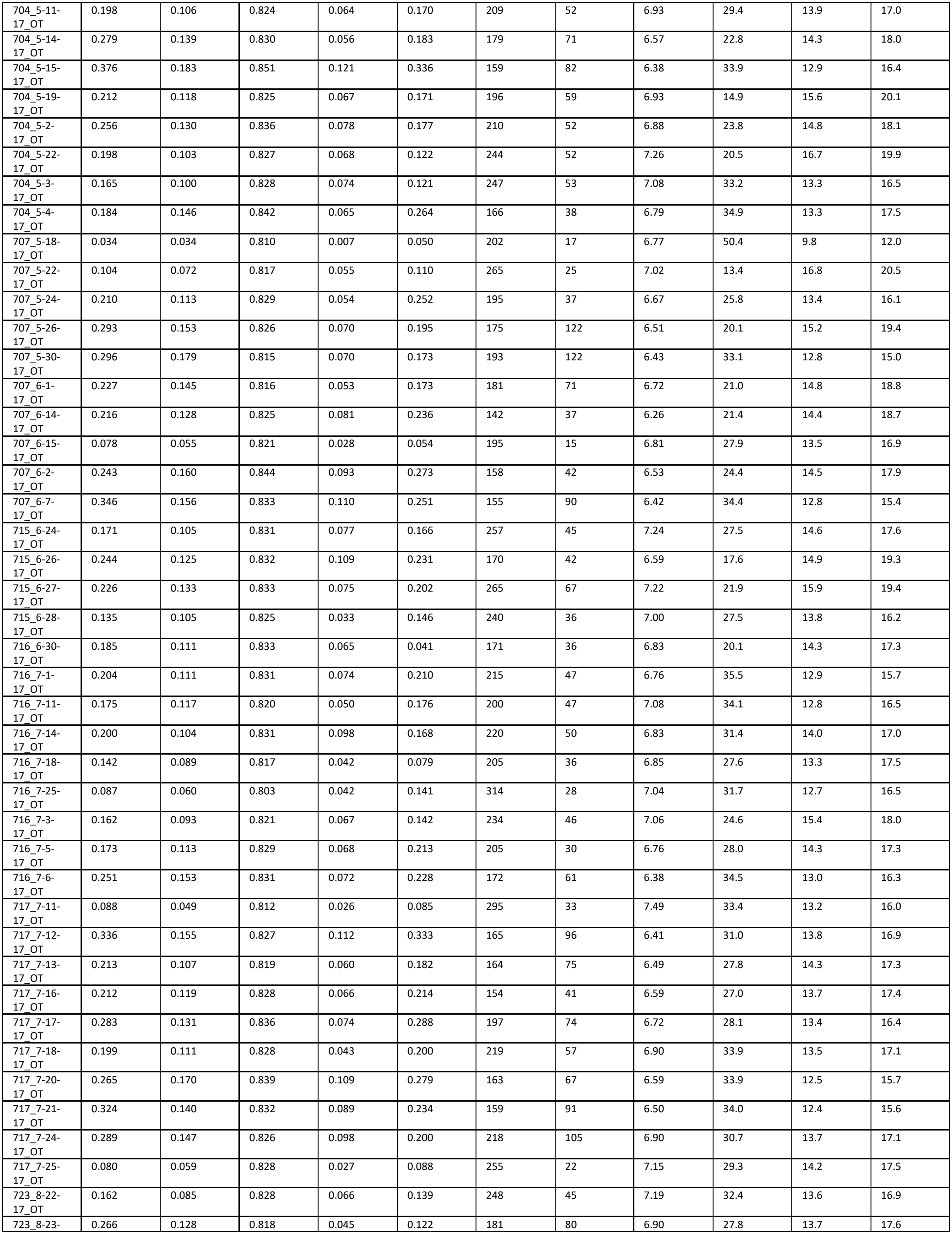
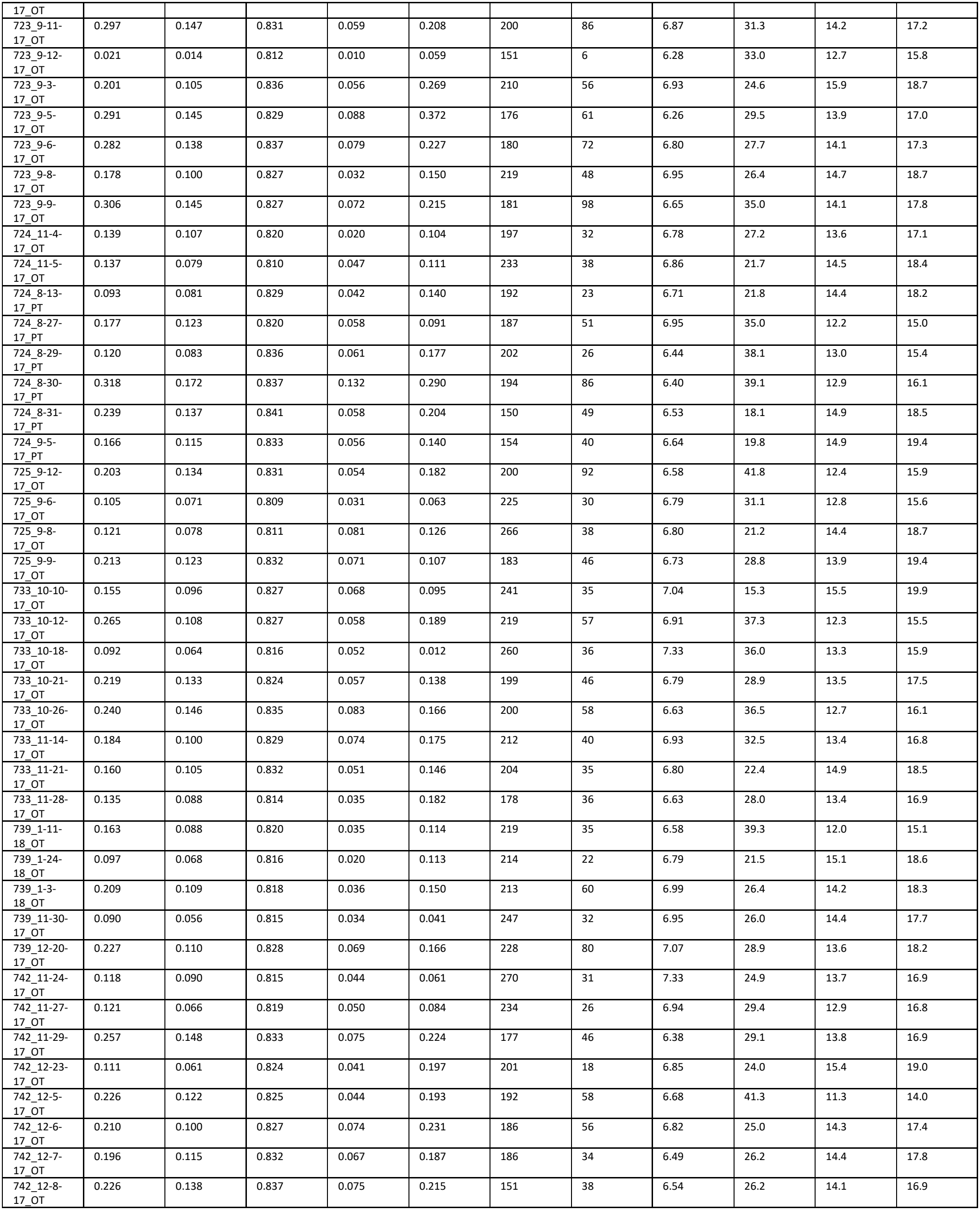
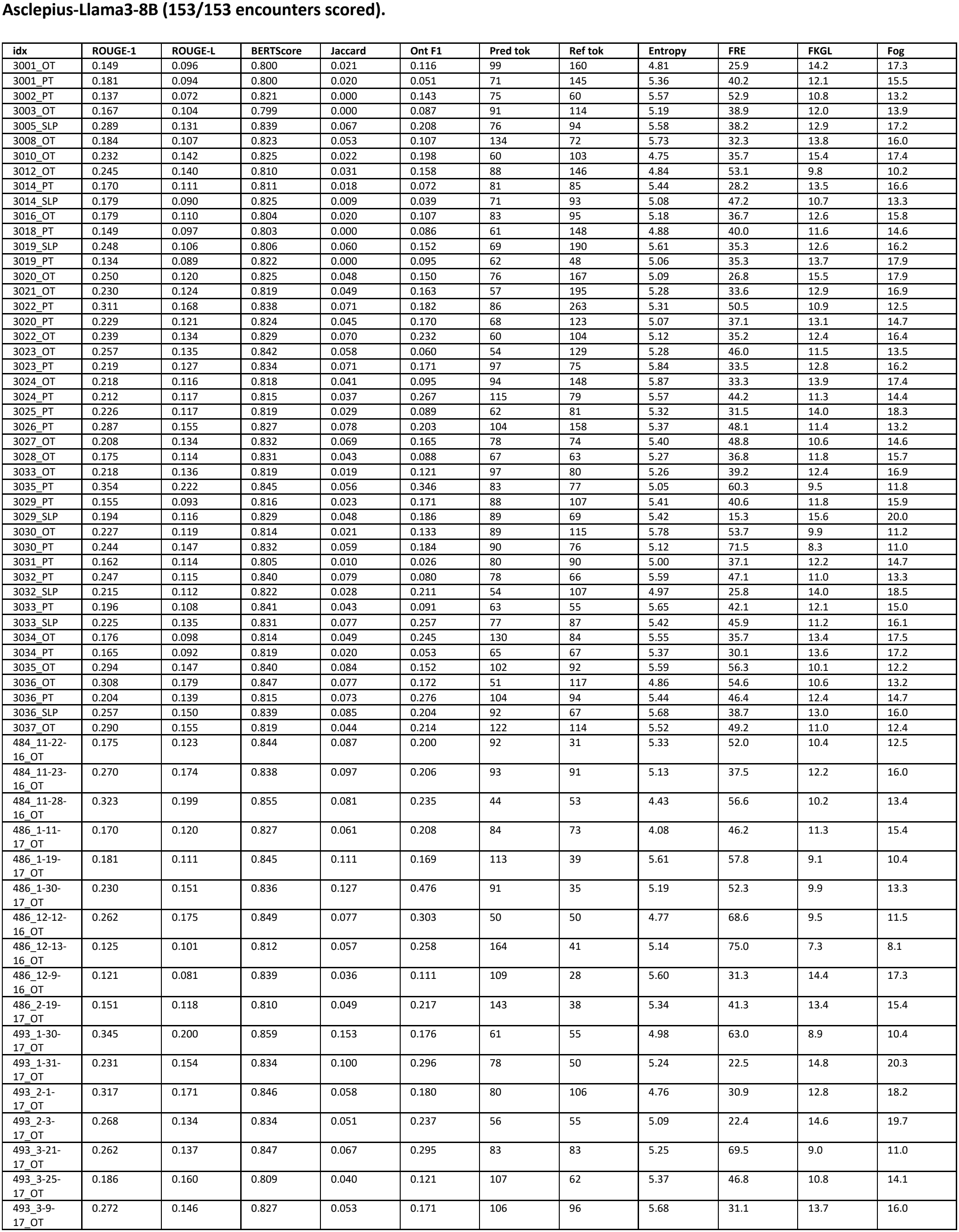
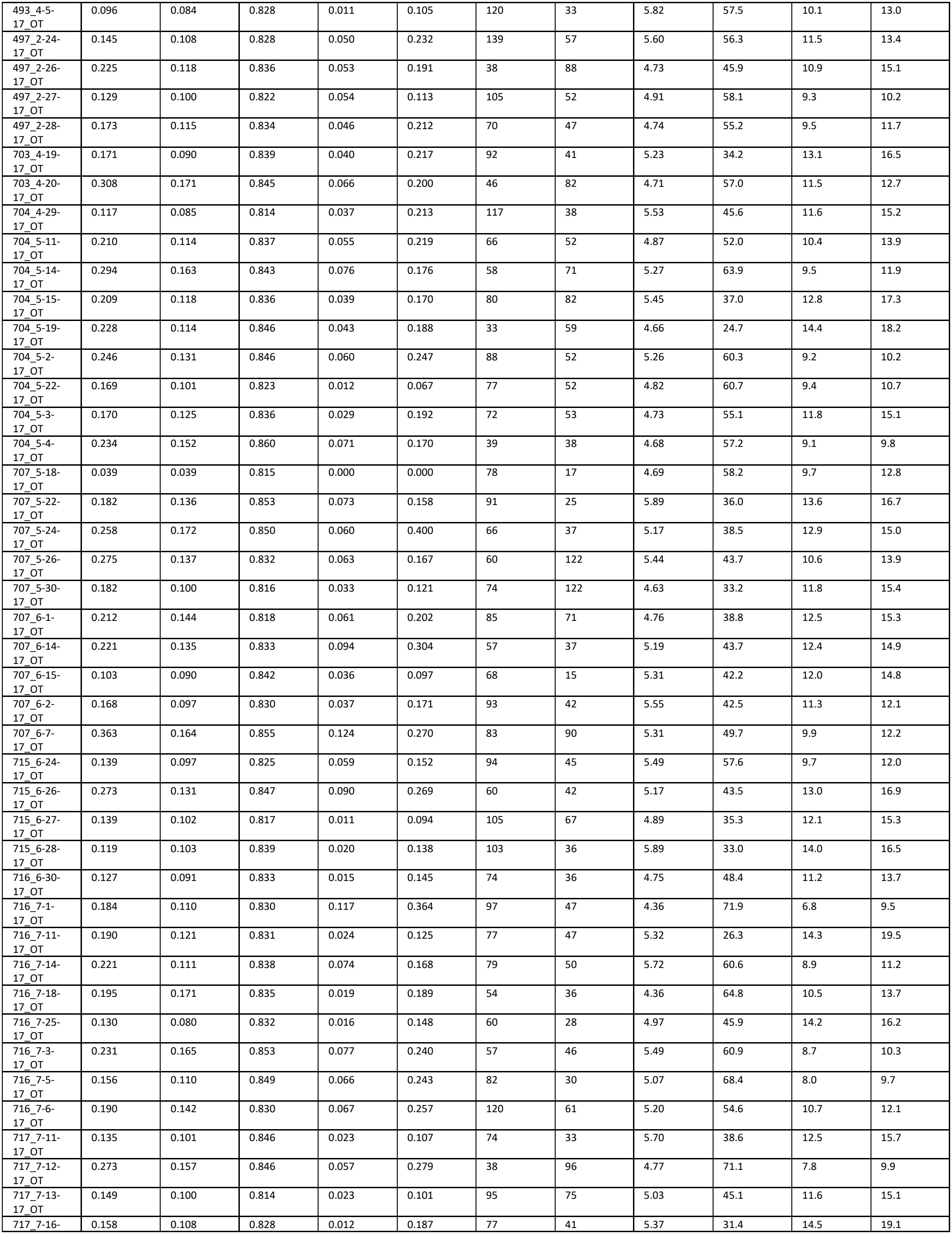
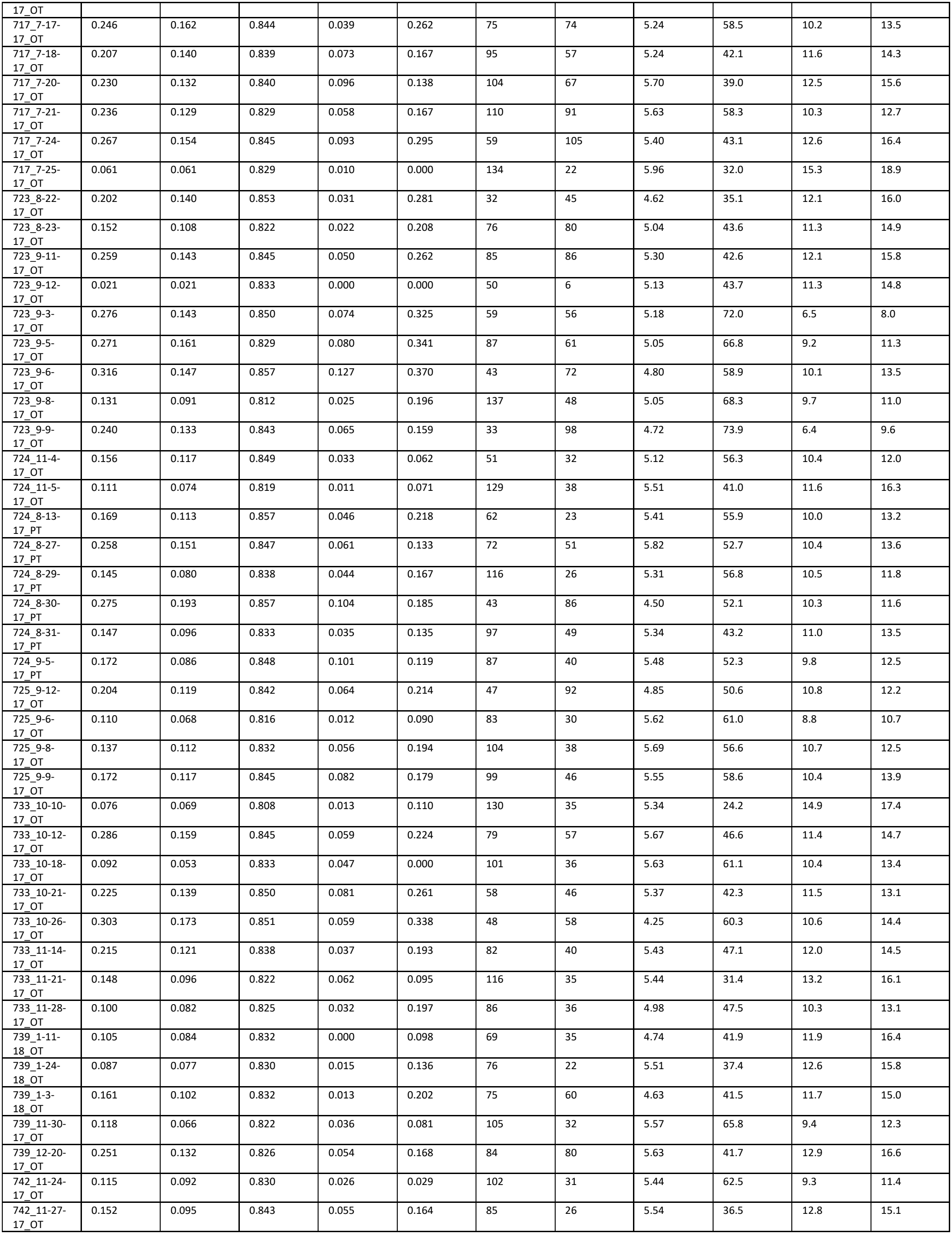
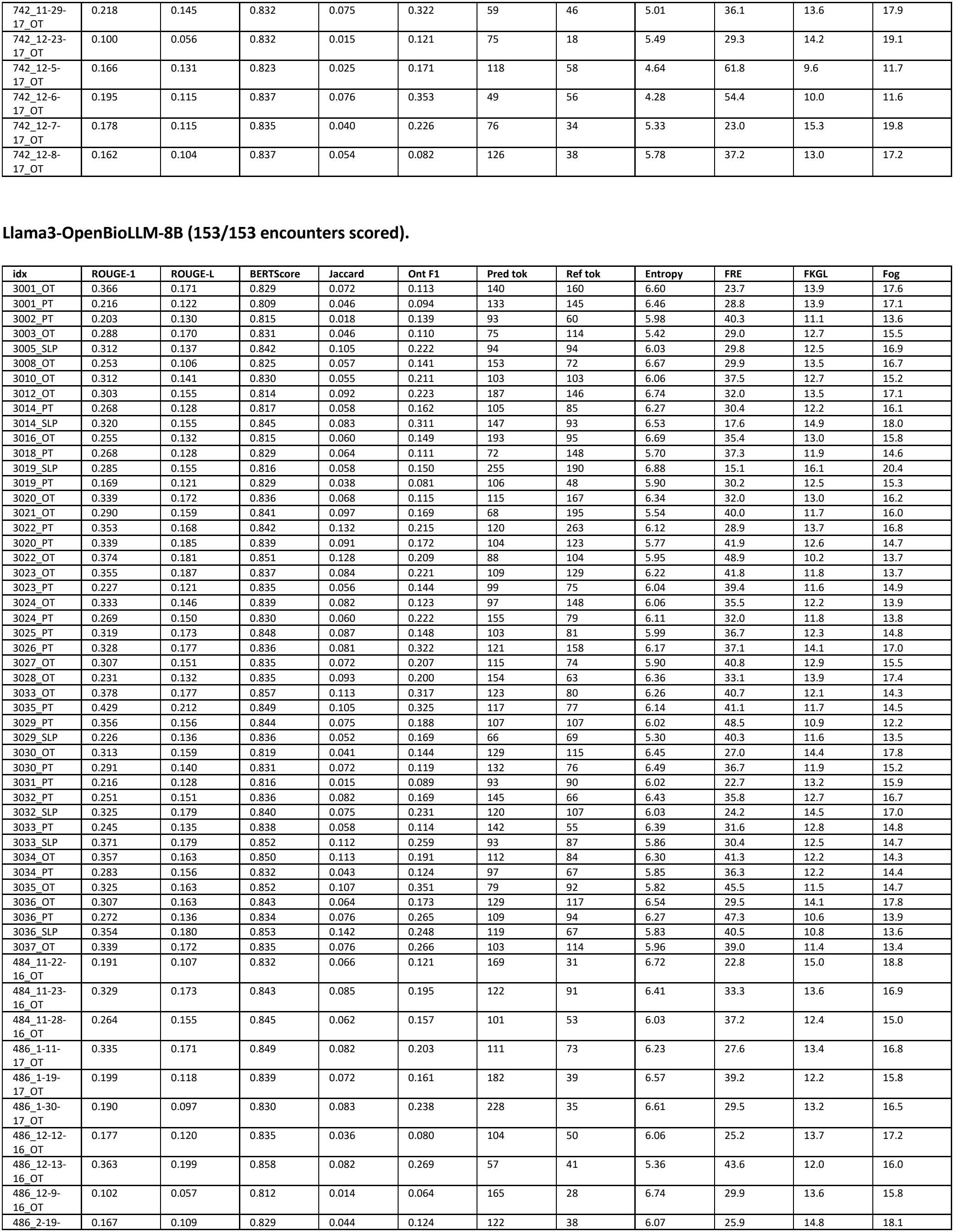
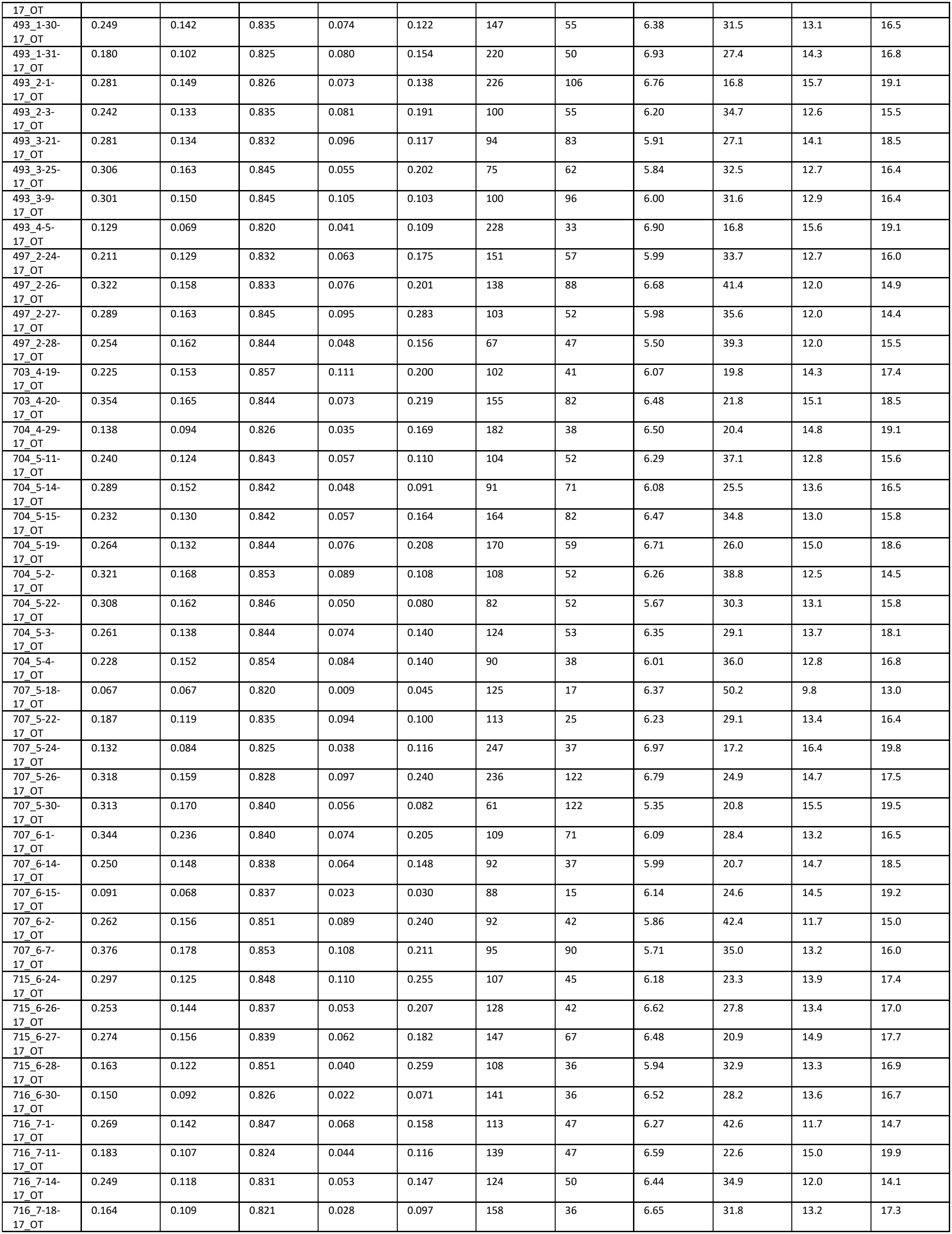
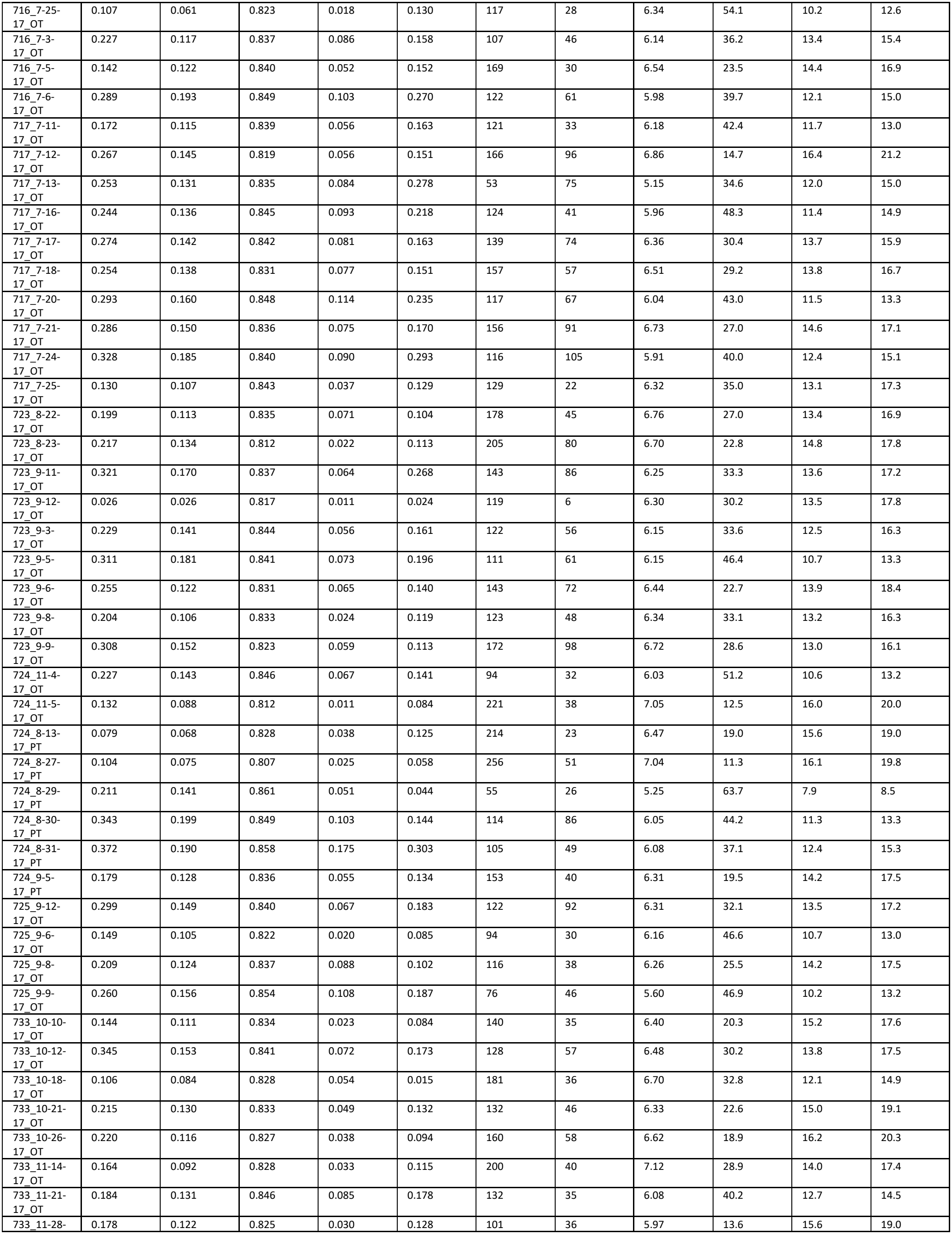
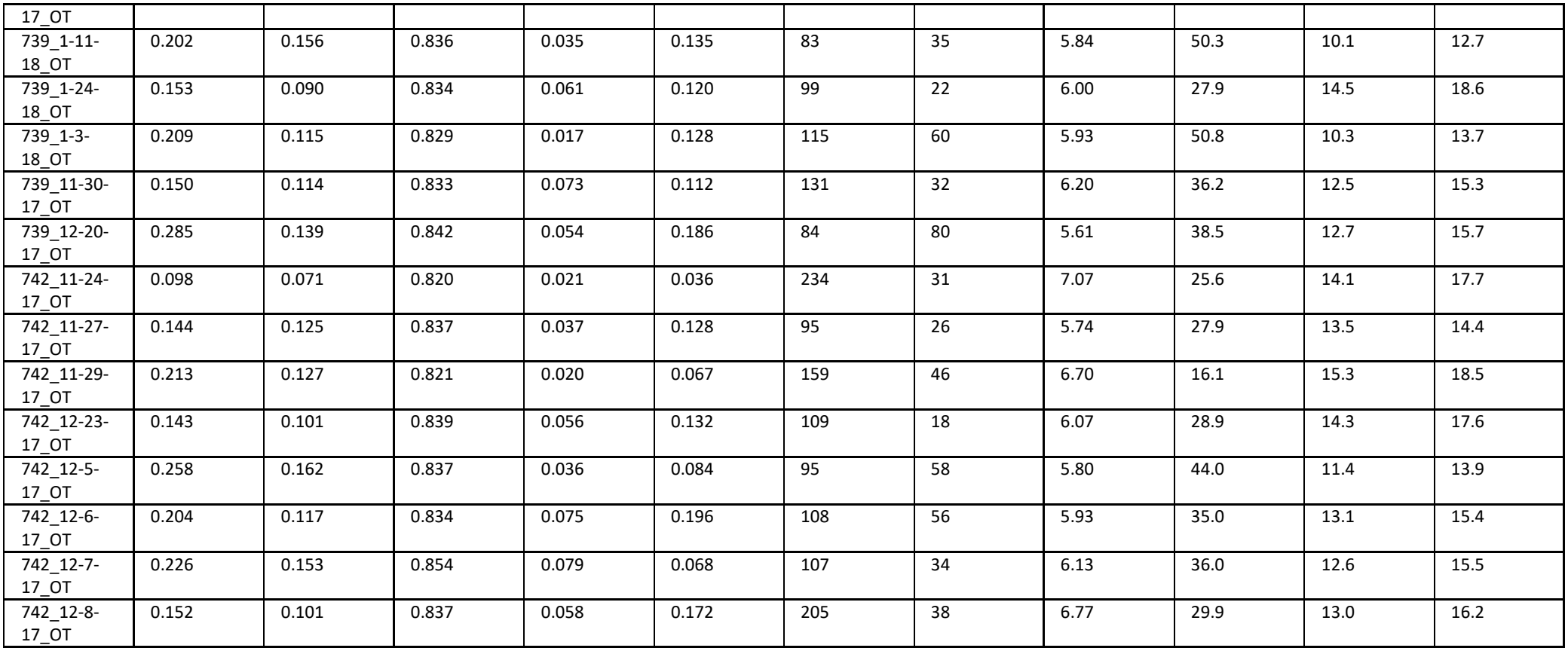
Per-session metrics, all systems. One row per scored encounter (idx = encounter ID). ROUGE, BERTScore, Jaccard and ontology metrics are similarity to the gold standard note; tokens, entropy and readability characterize the generated note. Rows are each system’s non-empty outputs across both corpora, matching the denominator of main-text Table 1.

### Supplementary Data

This study is reported in accordance with TRIPOD-LLM (Gallifant et al., Nature Medicine 2025;31:60–69), the reporting guideline for studies using large language models in healthcare. TRIPOD-LLM was selected in preference to TRIPOD+AI because the latter is written for clinical prediction models, and its items concerning predicted outcomes, calibration, and risk thresholds do not apply to generative documentation systems.

The completed checklist accompanies this submission as a separate file, generated for a full paper reporting an evaluation study of a summarization and generation task with a secondary LLM-as-judge component. Items specific to de novo model development, fine-tuning, and alignment are marked not applicable, as no model was trained or tuned in this study.

DECIDE-AI is not applicable: the study reports a model-validation evaluation and makes no deployment or clinical-workflow claim.

